# Dose-response component network meta-analysis: a model for drug combinations given at different doses, with a simulation study and three applications

**DOI:** 10.64898/2026.12.03.26369543

**Authors:** Rui Ma, Haoling Liu

## Abstract

Trials of pharmacological regimens often vary both which drugs are combined and the dose of each. Component network meta-analysis (CNMA) models combinations but ignores dose; dose-response network meta-analysis models dose but treats combinations as unrelated agents or excludes them. We specify a dose-response component network meta-analysis (DR-CNMA) in which the linear predictor of an arm is the sum of component-specific dose-response functions, with optional interactions, within the standard contrast-consistent random-effects model for multi-arm trials, for binary and continuous outcomes. We propose a reparameterisation of the Emax function by its value at a standard dose; the dose-ignoring CNMA and the linear dose model are its two limits, and the effect at the standard dose remains identified when the shape is not. We give identifiability conditions that can be checked from a contrast design matrix, and we average over dose-response forms with weights based on the deviance information criterion (DIC). In a simulation study with 14 scenarios and 1,000 datasets each, the correctly specified Emax DR-CNMA was approximately unbiased with coverage of 94% to 96% and had lower root mean squared error than split-node NMA, dose-ignoring CNMA and dose-response NMA without components, including for combinations and doses that were never randomised. Under a misspecified shape its coverage for randomised regimens fell to as low as 48%, whereas the model average over six forms had coverage of 89% to 98% across all scenarios and target types; selecting the form with the lowest DIC did not (82% to 96%). In 246 trials of antiemetic prophylaxis the Emax DR-CNMA fitted better than a split-node NMA of 132 regimens (DIC 1063 versus 1119) and reduced posterior standard deviations by a median of 77%. In 284 trials of statins, ezetimibe and bempedoic acid a sigmoid DR-CNMA reproduced the split-node estimates of LDL cholesterol lowering with fewer parameters (DIC 1296 versus 1316), and the additive model needed interaction terms on the percent scale but not on the log ratio scale. In 58 trials of aminosalicylates and corticosteroids for ulcerative colitis the data did not establish a dose-response, and combinations of oral and rectal treatment were less than additive. DR-CNMA uses evidence on combinations and doses efficiently; it should be reported as an average over dose-response forms, with checks of additivity against the split-node model.

**Highlights:** **What is already known**

- Component network meta-analysis estimates the effects of the components of combined interventions but treats each component as present or absent.
- Dose-response (model-based) network meta-analysis estimates dose-response curves of single agents; arms that combine drugs are excluded or treated as unrelated agents.
- Additive dose-response models for drug combinations have been used in pharmacometrics and implemented in software, but have not been formally specified and evaluated as network meta-analysis models.

**What is new**

- A formal dose-response component network meta-analysis model with the standard random-effects structure for multi-arm trials.
- An Emax function parameterised by the effect at a standard dose, which nests the dose-ignoring component model and the linear dose model and keeps the standard-dose effect identified for components studied at one dose.
- Identifiability conditions, model averaging over dose-response forms, a simulation comparison with three existing approaches under correct and incorrect assumptions, and applications to antiemetic, lipid-lowering and ulcerative colitis trials with binary and continuous outcomes.

**Potential impact for readers**

- Reviewers of pharmacological combinations can analyse all arms in one model instead of splitting regimens into sparse nodes or discarding combination or multi-dose arms.
- Averaging over dose-response forms protects interval coverage when the shape is uncertain, whereas selecting one form by DIC does not; the applications show how failure of additivity and absence of a dose-response are detected.

## 1 Introduction

Many clinical questions about drug therapy are questions about regimens rather than about single agents: which drugs should be combined, and at what doses. Network meta-analysis (NMA) answers such questions poorly when each distinct regimen is treated as a separate node. The number of nodes grows multiplicatively with the number of agents, dose levels and combinations, most nodes are informed by one or two trials, the network may become disconnected, and nothing can be said about regimens that have never been randomised^1^.

Two lines of methodological work reduce this dimensionality, each along one axis. Component network meta-analysis (CNMA) decomposes multicomponent interventions into their components and assumes that component effects add, optionally with interaction terms^2–7^. In CNMA a component is either present or absent; the dose at which it is given is ignored or handled by defining separate components for separate doses. Dose-response NMA takes the other axis. Model-based network meta-analysis (MBNMA)^8–10^ and related dose-effect models^11–14^ replace the separate nodes of one agent by a parametric or flexible dose-response function, which borrows strength across doses and can connect networks that are disconnected at the treatment level. In these models an arm is one agent at one dose; combination arms are either excluded or treated as further, unrelated agents. A recent frequentist dose-response NMA of antiemetic drugs, for example, excluded 80 trials of multicomponent regimens and named the extension of CNMA to dose-response relationships as future work^14^.

Pharmacotherapy trials frequently vary both axes at once. In the prevention of postoperative nausea and vomiting (PONV), guidelines recommend combining two to four antiemetics from different classes according to baseline risk^15^, and the evidence base contains several hundred trials of more than ten agents, given alone or together, at doses spanning an order of magnitude^16^. The same structure appears in lipid lowering, antihypertensive treatment, analgesia and chemotherapy-induced emesis.

The idea of adding per-drug dose-response functions is not new outside NMA. Law and colleagues expressed blood pressure lowering drugs as multiples of a standard dose and assumed additive effects across classes^17^, and pharmacometric model-based meta-analyses have fitted per-drug Emax models with interaction terms to summary data on drug combinations^18,19^. Within the evidence-synthesis literature, an R package released in 2026, cdtmbnma^20^, fits additive per-component Emax functions with dose-dependent interaction surfaces in Stan, and a component NMA with dose-dependent component effects has been reported in plant pathology^21^. To our knowledge, however, no methodological paper has formally specified a dose-response component NMA within the standard contrast-consistent random-effects framework, examined when its parameters are identified, or evaluated it against the alternatives that an analyst would otherwise use.

This paper does so. We (i) define a family of dose-response component NMA (DR-CNMA) models in which the linear predictor of an arm is the sum of component-specific dose-response functions, with the usual homogeneous-variance random-effects structure for multi-arm trials; (ii) propose a reparameterisation of the Emax function on a standardised dose scale that makes the dose-ignoring CNMA and the linear dose model its two limiting cases, and that keeps the effect at the standard dose identified when the shape is not; (iii) state identifiability conditions that can be checked before fitting; (iv) average over dose-response forms to protect inference against a wrong shape; (v) report a simulation study comparing DR-CNMA with split-node NMA, dose-ignoring CNMA and dose-response NMA without components, under correct specification and under misspecified shape, interaction, high heterogeneity, sparse and dose-poor networks, for binary and continuous outcomes; and (vi) apply the models to three networks: antiemetic prophylaxis after surgery, using the data of a Cochrane review^16^, lowering of LDL cholesterol by statins, ezetimibe and bempedoic acid, and induction of remission in ulcerative colitis.

## 2 Methods

### 2.1 Data and notation

Consider *S* randomised trials. Trial *i* has *a_i_*≥2 arms, and arm *k* reports *r_ik_* events among *n_ik_* participants. There are *C* dose components (drugs, or drug classes) and *B* binary components (interventions without a dose, or with a dose that does not vary). Arm *k* of trial *i* gives component *c* at dose *d_ikc_≥*0, where zero means that the component is absent, and has indicators *z_ikb_* ∈ {0,1} for the binary components. Every dose is divided by a pre-specified standard dose 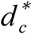 of its component, for example the dose recommended in guidelines, so that 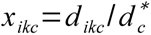 is the dose in multiples of the standard dose. We write *x_ik_* for the full description of an arm.

### 2.2 The dose-response component model

For a binary outcome,

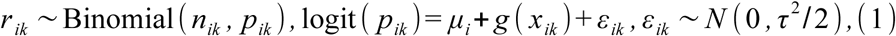

where *μ_i_* is an unconstrained trial-specific intercept and *g*(*x*) is the log odds ratio of regimen *x* against no treatment, with *g*(0) = 0. The independent arm-level random effects *ε_ik_* imply that every within-trial contrast *δ_i,kl_*=logit (*p_ik_*)*−* logit (*p_il_*) has mean *g*(*x_ik_*)*− g*(*x_il_*) and variance *τ*^2^, and that two contrasts sharing an arm have correlation 0.5. Model (1) is therefore the usual homogeneous-variance random-effects NMA model^1^ written symmetrically in the arms; the heterogeneity variance does not depend on which arm is labelled as the reference. Other likelihoods and link functions can replace the first two expressions of (1) as in any generalised linear NMA model^1^. For a continuous outcome summarised in each arm by a mean *y_ik_* with standard error *s_ik_*, we use

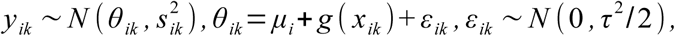

so that *g*(*x*) is the mean difference between regimen *x* and no treatment. Everything that follows applies to both forms; the scale on which component effects are assumed to add is the logit scale in (1) and the scale of the outcome in (1a), and for a continuous outcome it can be changed by transforming the outcome (Section 5).

The models differ in *g*. The DR-CNMA model is

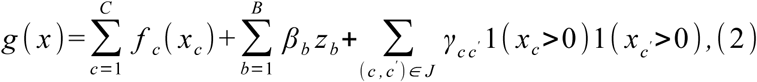

where *f_c_* is the dose-response function of component *c* with *f_c_*(0) = 0, *β_b_* is the effect of binary component *b*, and *J* is a pre-specified, possibly empty, set of component pairs with interaction *γ_cc′_*. With *J* empty the model is additive on the scale of the linear predictor: the effect of a combination is the sum of the effects of its components at their doses. A positive *γ* for a beneficial outcome coded as a reduction in log odds means that the combination is less effective than additivity predicts.

### 2.3 A reparameterised Emax function

The Emax function *f*(*d*) = *E_max_d*/(*ED*_50_+ *d*) is the standard model for a monotone, saturating dose-response relationship^22,23^ and is the default in MBNMA^8^. In meta-analysis of published trials the doses of a drug cluster around the licensed dose, the plateau is rarely reached, and *E_max_* and *ED*_50_ are then strongly correlated and weakly identified. We therefore parameterise the function by its value at the standard dose:

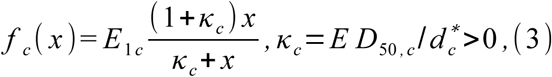

so that *f_c_*(1) = *E*_1*c*_ is the log odds ratio of the standard dose against no treatment and *E_max,c_*=*E*_1*c*_ (1+ *κ_c_*). The shape parameter *κ_c_* is the dose, in multiples of the standard dose, that gives half the maximal effect. Equation (3) has two useful limits (Figure 1):

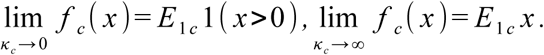

**Figure 1.**
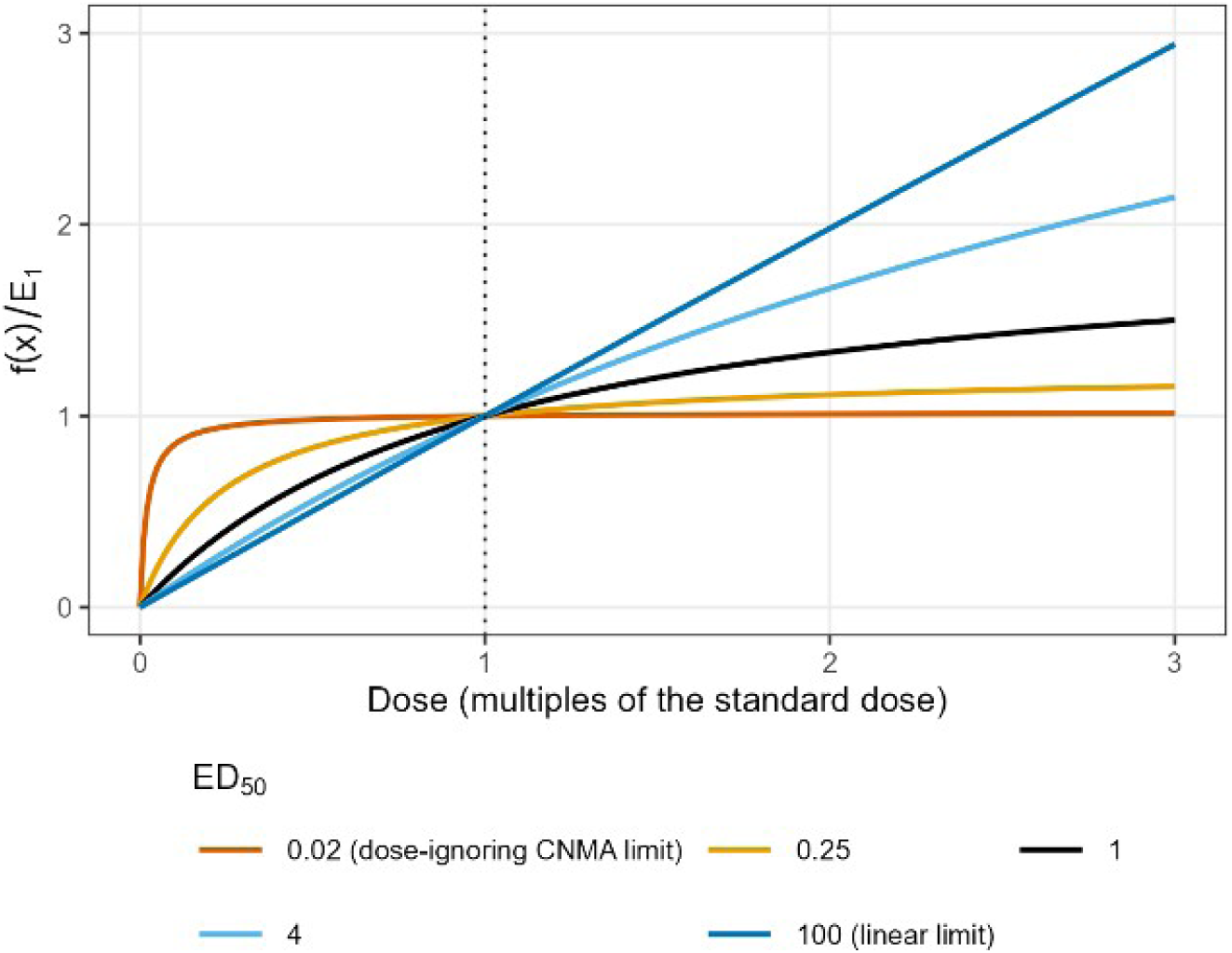
The reparameterised Emax function *f*(*x*) = *E*_1_(1+ *κ*) *x*/(*κ* + *x*), shown as *f*(*x*)/*E*_1_, for several values of *κ*. All curves pass through *E*_1_ at the standard dose (*x*=1). As *κ →* 0 the function approaches the dose-ignoring component model, and as *κ →∞* the linear dose model.

As *κ_c_→*0 the effect no longer depends on the dose once the component is given, which is the dose-ignoring additive CNMA^2,3^. As *κ_c_→∞* the effect is proportional to dose, which is the linear dose-response model on the standardised scale. The Emax DR-CNMA therefore contains both simpler models as boundary cases, and the posterior distribution of *κ_c_* indicates where between them the data place each component. *E*_1*c*_ has the same meaning in all three models.

The models we compare are members or limits of (2) and (3):

- *split-node NMA*: every distinct regimen, defined by its components and their doses, is a node with its own parameter, *g*(*x*) = *d_t_*_(*x*)_;
- *dose-ignoring CNMA*: *f_c_*(*x*) = *E*_1*c*_1(*x* >0);
- *linear DR-CNMA*: *f_c_*(*x*) = *E*_1*c*_*x*;
- *Emax DR-CNMA*: equation (3), with or without interactions;
- *dose-response NMA without components*: equation (3) for arms with a single component, and a separate parameter for every distinct combination regimen. This mimics an MBNMA in which combinations are treated as unrelated agents.

Three extensions are used in the applications. In a *class model*, drugs of one pharmacological class share a dose-response function of the summed standardised dose, 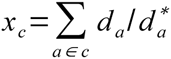, which assumes that the standard doses of the class members are equipotent. In the *exchangeable-shape* model the log *κ_c_* are drawn from a common normal distribution with estimated mean and standard deviation, so that components with little dose variation borrow shape information from the others. In the *sigmoid* model, *x* and *κ_c_* in (3) are raised to a common Hill coefficient *h*.

### 2.4 Identifiability

Only within-trial contrasts carry information about *g*, as in any contrast-consistent NMA. Let *θ* collect the parameters of *g* and let *Δ*(*θ*) be the vector of contrasts *g*(*x_ik_*)*− g*(*x_i_*_1_), *k* =2 *,…, a_i_*, over all trials. The parameters are locally identified by the data if the Jacobian *∂ Δ*/*∂ θ* has full column rank.

For members of the family that are linear in the parameters, the Jacobian is a fixed contrast design matrix, as in CNMA^3^, and its rank can be checked before fitting. A convenient reference model is the *dose-level additive model*, in which each component has a free parameter *φ_c_*(*x*) for each of its observed non-zero dose levels, *x* ∈ *D_c_*. It is the least restrictive additive model, and the dose-ignoring, linear and Emax models are nested in it. Let *Z* be its contrast design matrix, with one row per within-trial contrast and one column per component dose level.

#### Condition 1

If *Z* has full column rank, every *φ_c_*(*x*), *x* ∈ *D_c_*, is identified, and so are the dose-ignoring and linear models. In the Emax model (3), *E*_1*c*_ and *κ_c_* are then both identified if and only if *E*_1*c*_ *≠* 0 and *D_c_* contains at least two dose levels. This holds because, for *x*_1_ < *x*_2_, the ratio *f_c_*(*x*_1_)/*f_c_*(*x*_2_) = *x*_1_(*κ_c_*+ *x*_2_)/{ *x*_2_(*κ_c_*+ *x*_1_)} is strictly increasing in *κ_c_*, from *x*_1_/*x*_2_ at *κ_c_* = *∞* to 1 at *κ_c_*=0.

#### Condition 2

If a component has been studied at a single dose level *x*_0_, the data identify only *f_c_*(*x*_0_) = *E*_1*c*_ (1+ *κ_c_*) *x*_0_/(*κ_c_*+ *x*_0_). When *x*_0_=1 this is *E*_1*c*_ itself: the effect at the standard dose is estimated from the data, the posterior distribution of *κ_c_* equals its prior, and the two are independent. The model then makes the same statements as a CNMA at the studied dose, and predictions at other doses reflect the prior on the shape. Under the conventional parameterisation both *E_max_* and *ED*_50_ would be unidentified in this situation.

#### Condition 3

*Z* need not have full rank, and the split-node network need not be connected. Because the dose-ignoring, linear and Emax models have fewer parameters, they can be identified when the dose-level model is not; the requirement is full column rank of their own contrast design matrix (for the Emax model, of the Jacobian). This is the dose-response analogue of the way CNMA reconnects disconnected networks through shared components^3^ and MBNMA reconnects them through the dose-response curve^9^.

Identification of interaction terms requires, in addition, that the corresponding pair of components appears both together and apart. In practice the shape parameters are often weakly identified even when Condition 1 holds. We therefore report the posterior contraction of log *κ_c_*, one minus the ratio of posterior to prior variance, as a measure of how much the data say about the shape of each curve.

### 2.5 Prior distributions and estimation

We used *E*_1*c*_ *, β_b_, γ_cc′_* ∼ *N*(0, 2^2^), which gives a 95% prior interval for an odds ratio of 0.02 to 50; log *κ_c_* ∼ *N*(0, 1), which centres the half-maximal dose on the standard dose with a 95% prior interval of 0.14 to 7.1 standard doses; *τ* ∼ Uniform (0, 2); *μ_i_* ∼ *N*(0, 10^2^); and *N*(0, 10^2^) for the node parameters of the split-node NMA. In the exchangeable-shape model, log *κ_c_* ∼ *N*(*m, s*^2^) with *m* ∼ *N*(0, 1) and *s* ∼ *N* ^+^ (0, 0.5^2^); in the sigmoid model log *h* ∼ *N*(0, 0.5^2^). For a continuous outcome the prior scales of *E*_1*c*_, *γ_cc′_* and *τ* must be set on the scale of the outcome (Section 4.2). Sensitivity to these choices was examined in the applications.

Models were fitted by Hamiltonian Monte Carlo in Stan 2.32 through rstan^24^, with the random effects in non-centred form. All models are fitted by one Stan program in which the form of *g* is selected by the data. An independent implementation of model (1) in the conventional baseline-contrast form^1^ in JAGS^25^ gave the same results and is provided with the code. Convergence was assessed by the potential scale reduction factor *R̂*^26^, the effective sample size and the number of divergent transitions.

### 2.6 Model comparison and consistency

Models were compared by the posterior mean residual deviance, the effective number of parameters *p_D_* and the deviance information criterion (DIC)^27^, with *p_D_* computed from the posterior mean of the fitted values as recommended for NMA^1^. Differences of less than about 3 points were not regarded as meaningful.

Because the shape of the dose-response function is rarely known and, as the simulation study shows, a wrong shape costs interval coverage, we also report model-averaged estimates. The averaged posterior distribution of *g*(*x*) is the mixture of the posterior distributions under the candidate forms of *f_c_* (no dose-response, linear, Emax and sigmoid Emax), with weights *w_m_* ∝ exp (*−* DIC*_m_*/ 2)^27^. Unlike selecting the form with the smallest DIC, averaging carries the uncertainty about the shape into the credible interval whenever two or more forms fit about equally well.

The split-node NMA makes no assumption about additivity or about the dose-response shape. It plays the role that the unrelated-mean-effects model plays in the assessment of inconsistency^10^: a DR-CNMA with a clearly larger residual deviance, or individual trials with much larger deviance contributions under the DR-CNMA than under the split-node NMA, indicate that the structural assumptions conflict with the data. We compared arm-level deviance contributions of the two models and the estimates for all regimens that are nodes of the split network.

### 2.7 Prediction

For any regimen *x*, whether or not it has been randomised, posterior draws of *g*(*x*) give the odds ratio against no treatment, and differences of *g* give comparisons between regimens. Absolute risks were obtained by applying the odds ratio to an assumed control-group risk.

## 3 Simulation study

The simulation study is reported following the ADEMP structure^28^.

### 3.1 Aims

To evaluate the bias, precision and interval coverage of DR-CNMA for the effects of single agents and combinations, including regimens and doses that were never randomised, in comparison with split-node NMA, dose-ignoring CNMA and dose-response NMA without components; and to examine how the Emax DR-CNMA behaves when its assumptions fail.

### 3.2 Data-generating mechanisms

Each simulated dataset was a network of two- to four-arm trials (70%, 22% and 8%) of four dose components A, B, C and D. Arms were drawn from 14 regimens: A at 1 and 2 standard doses; B at 1 and 2; C at 0.5, 1 and 2; D at 1 only; and the combinations A1+B1, A2+B1, A1+C1, B1+C1, A1+B1+C1 and A2+D1. Regimens were sampled with unequal probabilities so that standard doses and single agents were more frequent than high doses and combinations, and 70% of trials included a placebo arm. Arm sizes were equal within a trial and log-uniformly distributed between 25 and 150. The control-group log odds were, and outcomes were generated from model (1).

The true component effects at the standard dose were *E*_1_ =(*−* 0.7 *, −* 1.0 *, −* 0.6 *, −* 1.2) for A to D. Fourteen scenarios were defined (Table 1). In the base case (S1) there were 60 trials, *τ* =0.2, an Emax dose-response with *κ* =(1.5, 0.5, 0.8, 1.0) and no interaction. The other scenarios each changed one feature: 30 trials (S2); 120 trials (S3); *τ* =0.5 (S4); an antagonistic interaction between A and B, *γ_AB_*=0.4 (S5); a sigmoid dose-response with Hill coefficient 3 (S6); a linear dose-response (S7); no dose-response above zero, so that the dose-ignoring CNMA is the true model (S8); and a dose-poor network in which B, C and D were each studied at one dose level only (S9). Five further scenarios probed conditions closer to practice: a mildly sigmoid dose-response with Hill coefficient 1.5 (S10); a very small network of 20 trials (S11); a sigmoid dose-response together with the A-B interaction, so that both structural assumptions of the additive Emax model fail (S12); and a continuous outcome generated from model (1a) with unit within-arm standard deviation, with an Emax (S13) or a sigmoid (S14) dose-response. All shapes had the same effect at the standard dose.

**Table 1.**
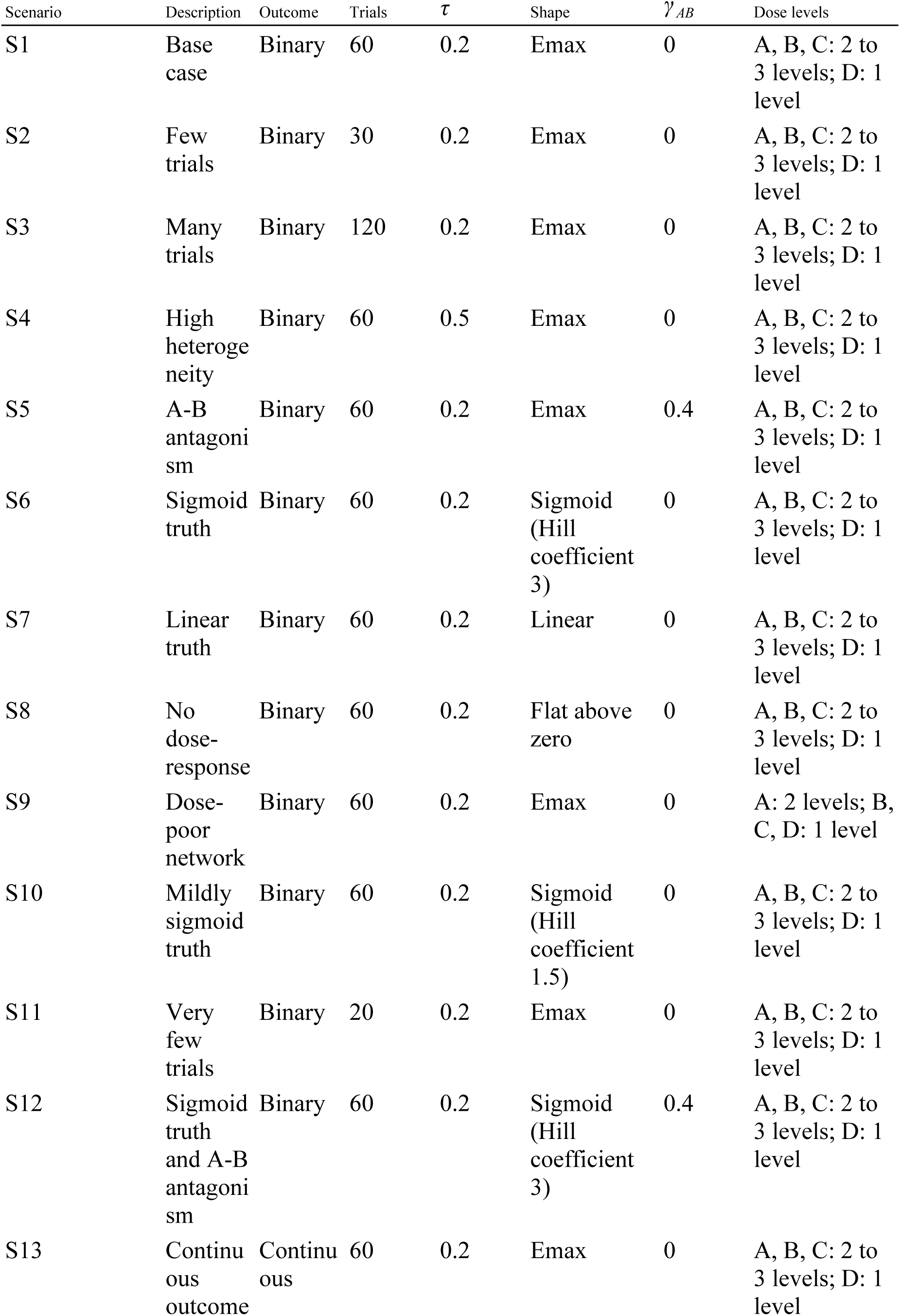
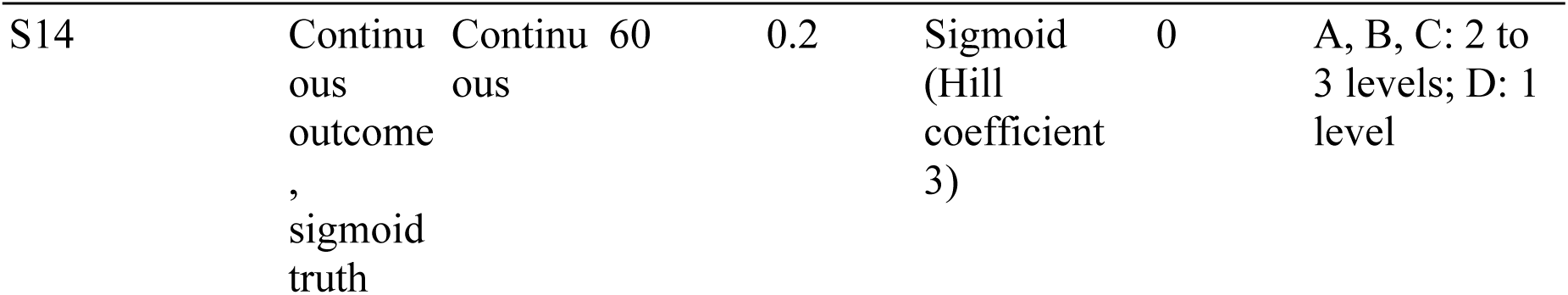
Scenarios of the simulation study. In all scenarios the effects at the standard dose were *E*_1_ =(*−* 0.7 *, −* 1.0 *, −* 0.6 *, −* 1.2) for components A to D; in the Emax scenarios *κ* =(1.5, 0.5, 0.8, 1.0).

| Scenario | Description | Outcome | Trials | *τ* | Shape | *γ<sub>AB</sub>* | Dose levels |
|---|---|---|---|---|---|---|---|
| S1 | Base case | Binary | 60 | 0.2 | Emax | 0 | A, B, C: 2 to 3 levels; D: 1 level |
| S2 | Few trials | Binary | 30 | 0.2 | Emax | 0 | A, B, C: 2 to 3 levels; D: 1 level |
| S3 | Many trials | Binary | 120 | 0.2 | Emax | 0 | A, B, C: 2 to 3 levels; D: 1 level |
| S4 | High heterogeneity | Binary | 60 | 0.5 | Emax | 0 | A, B, C: 2 to 3 levels; D: 1 level |
| S5 | A-B antagonism | Binary | 60 | 0.2 | Emax | 0.4 | A, B, C: 2 to 3 levels; D: 1 level |
| S6 | Sigmoid truth | Binary | 60 | 0.2 | Sigmoid (Hill coefficient 3) | 0 | A, B, C: 2 to 3 levels; D: 1 level |
| S7 | Linear truth | Binary | 60 | 0.2 | Linear | 0 | A, B, C: 2 to 3 levels; D: 1 level |
| S8 | No dose-response | Binary | 60 | 0.2 | Flat above zero | 0 | A, B, C: 2 to 3 levels; D: 1 level |
| S9 | Dose-poor network | Binary | 60 | 0.2 | Emax | 0 | A: 2 levels; B, C, D: 1 level |
| S10 | Mildly sigmoid truth | Binary | 60 | 0.2 | Sigmoid (Hill coefficient 1.5) | 0 | A, B, C: 2 to 3 levels; D: 1 level |
| S11 | Very few trials | Binary | 20 | 0.2 | Emax | 0 | A, B, C: 2 to 3 levels; D: 1 level |
| S12 | Sigmoid truth and A-B antagonism | Binary | 60 | 0.2 | Sigmoid (Hill coefficient 3) | 0.4 | A, B, C: 2 to 3 levels; D: 1 level |
| S13 | Continuous outcome | Continuous | 60 | 0.2 | Emax | 0 | A, B, C: 2 to 3 levels; D: 1 level |
| S14 | Continuous outcome, sigmoid truth | Continuous | 60 | 0.2 | Sigmoid (Hill coefficient 3) | 0 | A, B, C: 2 to 3 levels; D: 1 level |

### 3.3 Estimands

The estimands were the log odds ratios against placebo of 17 target regimens of five types: seven single agents at randomised doses; three randomised combinations; two single agents at doses inside the studied range that were not randomised (A at 1.5, B at 1.5); four combinations that were never randomised (B1+D1, C1+D1, A2+B2 and A1+B1+D1); and one dose beyond the studied range (B at 3). We also examined *E*_1_, *κ*, *τ* and *γ_AB_*.

### 3.4 Methods

Eight models were fitted to every dataset: split-node NMA; dose-ignoring CNMA; dose-response NMA without components; linear DR-CNMA; Emax DR-CNMA; sigmoid Emax DR-CNMA with a common Hill coefficient; and the Emax and sigmoid Emax DR-CNMA with interactions A:B, A:C and B:C. Two model-averaged estimators were formed in each dataset as described in Section 2.6: the average of the four additive forms (dose-ignoring, linear, Emax, sigmoid Emax), and the average of these four and the two interaction models. For comparison we also evaluated the strategy of reporting the single form with the smallest DIC. Priors were those of Section 2.5. Each model was run with two chains of 500 warm-up and 1,000 sampling iterations. Posterior medians were used as point estimates and 2.5% and 97.5% posterior quantiles as 95% credible intervals (CrI). A model contributes to a target only if it can estimate it: split-node NMA cannot estimate regimens that were not randomised, and dose-response NMA without components cannot estimate combinations that were not randomised.

### 3.5 Performance measures

For each scenario, method and target we computed bias, empirical standard error, root mean squared error (RMSE), coverage and mean width of the 95% CrI, with Monte Carlo standard errors^28^. Results are summarised by target type as mean absolute bias, root mean squared RMSE and mean coverage. We also recorded the proportion of datasets in which each model had the lowest DIC and the distribution of the model-averaging weights. Each scenario was replicated 1,000 times, which gives a Monte Carlo standard error of at most 1.4 percentage points for a coverage of 95%.

### 3.6 Results of the simulation study

Results are based on 1,000 simulated datasets for each of the 14 scenarios. Fits with *R̂*>1.05 for any parameter were excluded, and a model-averaged estimate was excluded if a member carrying more than 1% of the weight had been excluded. This removed at most 0.4% of the fits of any model without a Hill coefficient in any scenario. The sigmoid Emax models converged less reliably: 1.1% of the fits of the additive sigmoid model were excluded overall and 5.1% in the worst scenario, and with them 2.0% (at most 9.7%) of the averages over all forms. Divergent transitions were also much more frequent for the sigmoid models (in 16% to 100% of fits, depending on the scenario) than for the Emax model (at most 3%; Table S5). Table 2 gives RMSE and coverage by target type; Figures 2 and 3 show them graphically, and bias, extrapolation, the model-averaging weights and results for the remaining estimators are in Tables S1 to S8, S16 and S17 and Figure S1.

**Figure 2.**
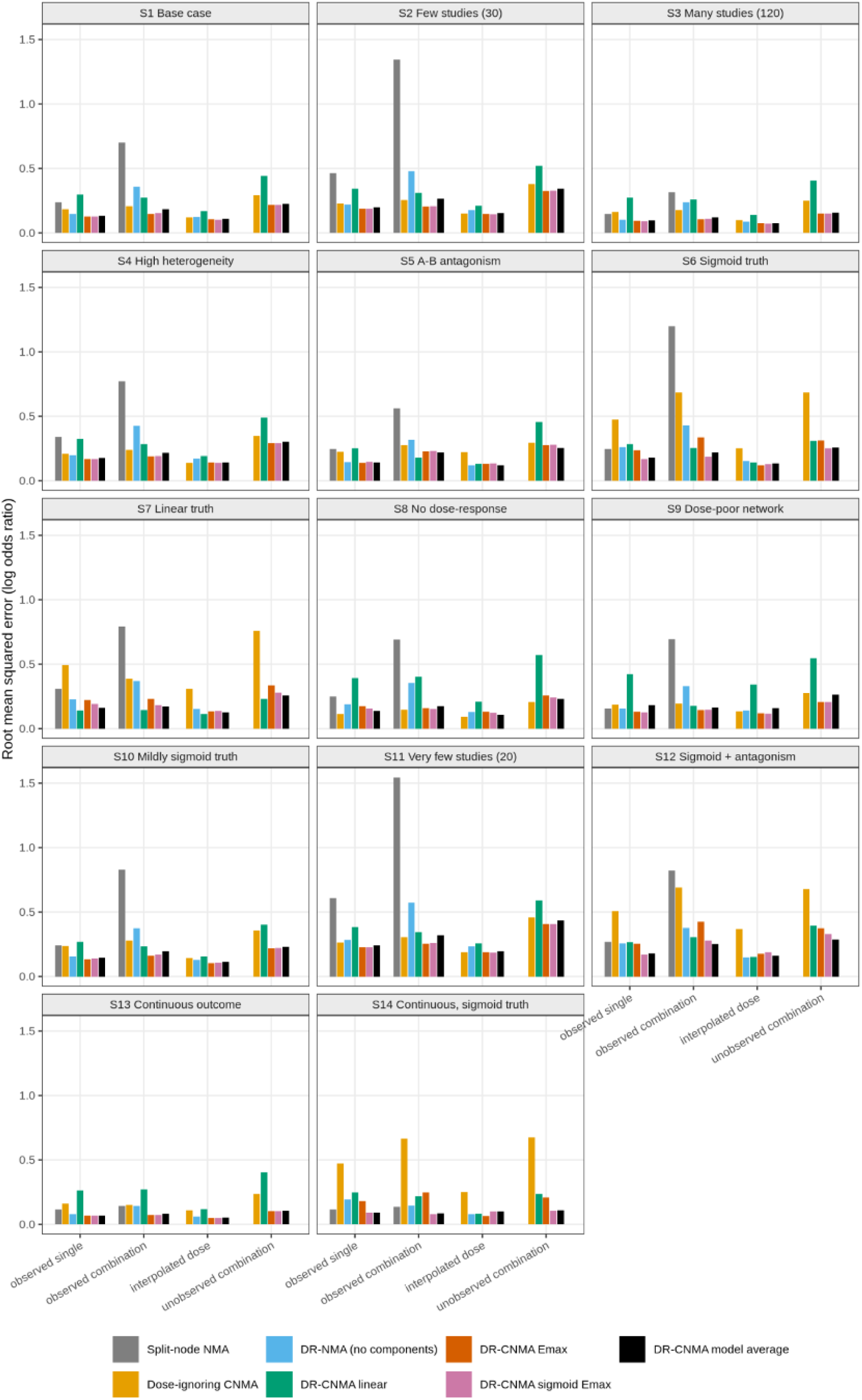
Simulation study: root mean squared error of the effect against placebo by scenario, model and type of target regimen. The model average is over the dose-ignoring, linear, Emax and sigmoid Emax forms with and without interactions.

**Figure 3.**
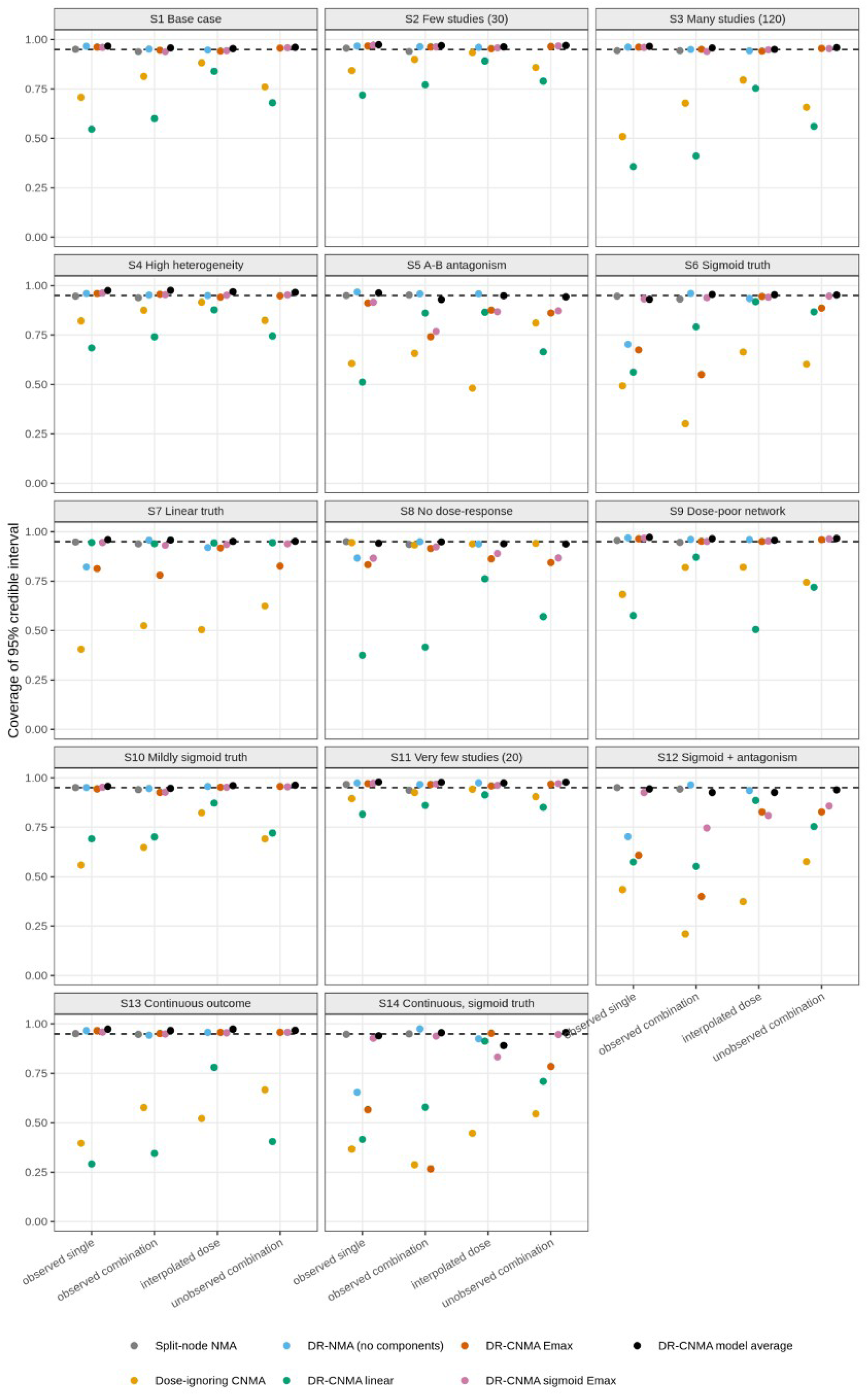
Simulation study: coverage of 95% credible intervals by scenario, model and type of target regimen. The dashed line marks 95%.

**Table 2.** Simulation study: root mean squared error of the log odds ratio (mean difference in S13 and S14) against placebo, and coverage of the 95% credible interval in per cent (in parentheses), by scenario, model and type of target regimen. Based on 1,000 datasets per scenario. Fits that did not converge are excluded (Section 3.6). The model average is over the dose-ignoring, linear, Emax and sigmoid Emax forms with and without interactions. A dash indicates that the model cannot estimate the target. Abbreviations: Split-node, split-node NMA; Dose-ignoring, dose-ignoring CNMA; DR-NMA, dose-response NMA without components; Linear, Emax and Sigmoid, the corresponding DR-CNMA; Emax + int., Emax DR-CNMA with interactions; Average, DR-CNMA model average.

| *A. Single agents at randomised doses (7 targets)* |  |  |  |  |  |  |  |  |
| Scenario | Split-node | Dose-ignoring | DR-NMA | Linear | Emax | Sigmoid | Emax + int. | Average |
|---|---|---|---|---|---|---|---|---|
| S1 Base case | 0.24 (95) | 0.18 (71) | 0.15 (97) | 0.30 (55) | 0.13 (96) | 0.13 (96) | 0.14 (96) | 0.13 (97) |
| S2 Few trials | 0.46 (96) | 0.23 (84) | 0.22 (97) | 0.34 (72) | 0.19 (97) | 0.19 (97) | 0.21 (97) | 0.20 (97) |
| S3 Many trials | 0.15 (94) | 0.16 (51) | 0.10 (96) | 0.27 (36) | 0.09 (96) | 0.09 (96) | 0.10 (96) | 0.10 (97) |
| S4 High heterogeneity | 0.34 (95) | 0.21 (82) | 0.20 (96) | 0.32 (68) | 0.17 (96) | 0.17 (96) | 0.19 (96) | 0.18 (98) |
| S5 A-B antagonism | 0.25 (95) | 0.22 (61) | 0.14 (97) | 0.25 (51) | 0.14 (91) | 0.15 (92) | 0.13 (97) | 0.14 (96) |
| S6 Sigmoid truth | 0.25 (95) | 0.47 (49) | 0.26 (70) | 0.29 (56) | 0.24 (67) | 0.17 (93) | 0.25 (70) | 0.18 (93) |
| S7 Linear truth | 0.31 (95) | 0.49 (41) | 0.23 (82) | 0.14 (95) | 0.22 (81) | 0.19 (95) | 0.22 (81) | 0.16 (96) |
| S8 No dose-response | 0.25 (95) | 0.11 (94) | 0.19 (87) | 0.39 (38) | 0.17 (83) | 0.15 (87) | 0.18 (87) | 0.14 (94) |
| S9 Dose-poor network | 0.16 (96) | 0.19 (68) | 0.16 (97) | 0.42 (58) | 0.13 (96) | 0.13 (97) | 0.15 (97) | 0.18 (97) |
| S10 Mildly sigmoid truth | 0.24 (95) | 0.24 (56) | 0.16 (95) | 0.27 (69) | 0.13 (94) | 0.14 (95) | 0.15 (94) | 0.15 (96) |
| S11 Very few trials | 0.61 (97) | 0.26 (90) | 0.28 (97) | 0.38 (82) | 0.23 (97) | 0.23 (97) | 0.26 (97) | 0.24 (98) |
| S12 Sigmoid truth and A-B antagonism | 0.27 (95) | 0.51 (43) | 0.26 (70) | 0.27 (57) | 0.26 (61) | 0.17 (93) | 0.25 (70) | 0.18 (94) |
| S13 Continuous outcome | 0.11 (95) | 0.16 (40) | 0.08 (97) | 0.26 (29) | 0.07 (97) | 0.07 (96) | 0.07 (97) | 0.07 (97) |
| S14 Continuous outcome, sigmoid truth | 0.12 (95) | 0.47 (37) | 0.19 (65) | 0.25 (42) | 0.18 (57) | 0.09 (93) | 0.19 (67) | 0.09 (94) |
| *B. Randomised combinations (3 targets)* |  |  |  |  |  |  |  |  |
| Scenario | Split-node | Dose-ignoring | DR-NMA | Linear | Emax | Sigmoid | Emax + int. | Average |
| S1 Base case | 0.70 (94) | 0.21 (81) | 0.36 (95) | 0.27 (60) | 0.15 (95) | 0.15 (94) | 0.26 (95) | 0.18 (96) |
| S2 Few trials | 1.34 (94) | 0.26 (90) | 0.48 (96) | 0.31 (77) | 0.20 (96) | 0.21 (96) | 0.41 (95) | 0.26 (97) |
| S3 Many trials | 0.31 (94) | 0.18 (68) | 0.24 (95) | 0.26 (41) | 0.10 (95) | 0.11 (94) | 0.17 (95) | 0.12 (96) |
| S4 High heterogeneity | 0.77 (94) | 0.24 (88) | 0.43 (95) | 0.29 (74) | 0.19 (96) | 0.19 (95) | 0.31 (95) | 0.22 (98) |
| S5 A-B antagonism | 0.56 (95) | 0.28 (66) | 0.32 (96) | 0.18 (86) | 0.23 (74) | 0.23 (77) | 0.23 (95) | 0.22 (93) |
| S6 Sigmoid truth | 1.20 (93) | 0.69 (30) | 0.43 (96) | 0.26 (79) | 0.34 (55) | 0.19 (94) | 0.37 (78) | 0.22 (95) |
| S7 Linear truth | 0.79 (94) | 0.39 (52) | 0.37 (96) | 0.14 (94) | 0.23 (78) | 0.18 (93) | 0.27 (92) | 0.17 (96) |
| S8 No dose-response | 0.69 (94) | 0.15 (93) | 0.36 (95) | 0.40 (42) | 0.16 (92) | 0.15 (92) | 0.28 (92) | 0.17 (95) |
| S9 Dose-poor network | 0.69 (95) | 0.20 (82) | 0.33 (96) | 0.18 (87) | 0.14 (95) | 0.15 (95) | 0.23 (95) | 0.17 (96) |
| S10 Mildly sigmoid truth | 0.83 (94) | 0.28 (65) | 0.38 (95) | 0.23 (70) | 0.16 (93) | 0.17 (93) | 0.27 (94) | 0.20 (95) |
| S11 Very few trials | 1.54 (94) | 0.30 (93) | 0.57 (97) | 0.34 (86) | 0.25 (97) | 0.26 (97) | 0.52 (97) | 0.32 (98) |
| S12 Sigmoid truth and A-B antagonism | 0.82 (94) | 0.69 (21) | 0.38 (96) | 0.30 (55) | 0.43 (40) | 0.28 (75) | 0.35 (77) | 0.25 (93) |
| S13 Continuous outcome | 0.14 (95) | 0.15 (58) | 0.14 (94) | 0.27 (35) | 0.07 (95) | 0.07 (95) | 0.10 (94) | 0.08 (97) |
| S14 Continuous outcome, sigmoid truth | 0.14 (95) | 0.67 (29) | 0.14 (97) | 0.22 (58) | 0.25 (27) | 0.08 (94) | 0.23 (55) | 0.09 (96) |
| *C. Single agents at non-randomised doses within the studied range (2 targets)* |  |  |  |  |  |  |  |  |
| Scenario | Split-node | Dose-ignoring | DR-NMA | Linear | Emax | Sigmoid | Emax + int. | Average |
| S1 Base case | – | 0.12 (88) | 0.12 (95) | 0.17 (84) | 0.10 (94) | 0.10 (94) | 0.12 (94) | 0.11 (95) |
| S2 Few trials | – | 0.15 (93) | 0.18 (96) | 0.21 (89) | 0.15 (95) | 0.15 (96) | 0.17 (96) | 0.15 (96) |
| S3 Many trials | – | 0.10 (80) | 0.09 (94) | 0.14 (75) | 0.08 (94) | 0.07 (95) | 0.08 (94) | 0.08 (95) |
| S4 High heterogeneity | – | 0.14 (92) | 0.17 (95) | 0.19 (88) | 0.14 (94) | 0.14 (95) | 0.17 (94) | 0.14 (97) |
| S5 A-B antagonism | – | 0.22 (48) | 0.12 (96) | 0.13 (86) | 0.13 (88) | 0.14 (87) | 0.12 (95) | 0.12 (95) |
| S6 Sigmoid truth | – | 0.25 (66) | 0.15 (93) | 0.14 (92) | 0.12 (94) | 0.13 (94) | 0.15 (93) | 0.13 (95) |
| S7 Linear truth | – | 0.31 (50) | 0.15 (92) | 0.11 (94) | 0.13 (92) | 0.14 (94) | 0.16 (91) | 0.13 (95) |
| S8 No dose-response | – | 0.09 (94) | 0.13 (94) | 0.21 (76) | 0.13 (86) | 0.12 (89) | 0.13 (93) | 0.11 (94) |
| S9 Dose-poor network | – | 0.13 (82) | 0.14 (96) | 0.34 (51) | 0.12 (95) | 0.12 (95) | 0.14 (95) | 0.16 (96) |
| S10 Mildly sigmoid truth | – | 0.14 (82) | 0.13 (96) | 0.16 (87) | 0.10 (95) | 0.11 (95) | 0.12 (95) | 0.11 (96) |
| S11 Very few trials | – | 0.19 (94) | 0.23 (97) | 0.26 (91) | 0.19 (96) | 0.19 (96) | 0.22 (97) | 0.20 (97) |
| S12 Sigmoid truth and A-B antagonism | – | 0.37 (37) | 0.15 (94) | 0.15 (89) | 0.18 (83) | 0.19 (81) | 0.15 (92) | 0.16 (93) |
| S13 Continuous outcome | – | 0.11 (52) | 0.06 (96) | 0.12 (78) | 0.05 (96) | 0.05 (96) | 0.06 (96) | 0.05 (97) |
| S14 Continuous outcome, sigmoid truth | – | 0.25 (45) | 0.08 (92) | 0.08 (91) | 0.06 (95) | 0.10 (83) | 0.09 (87) | 0.10 (89) |
| *D. Combinations never randomised (4 targets)* |  |  |  |  |  |  |  |  |
| Scenario | Split-node | Dose-ignoring | DR-NMA | Linear | Emax | Sigmoid | Emax + int. | Average |
| S1 Base case | – | 0.29 (76) | – | 0.44 (68) | 0.22 (96) | 0.22 (96) | 0.24 (96) | 0.23 (96) |
| S2 Few trials | – | 0.38 (86) | – | 0.52 (79) | 0.33 (96) | 0.33 (97) | 0.36 (96) | 0.34 (97) |
| S3 Many trials | – | 0.25 (66) | – | 0.41 (56) | 0.15 (96) | 0.15 (95) | 0.17 (95) | 0.16 (96) |
| S4 High heterogeneity | – | 0.35 (82) | – | 0.49 (74) | 0.29 (95) | 0.29 (95) | 0.33 (95) | 0.30 (97) |
| S5 A-B antagonism | – | 0.29 (81) | – | 0.46 (66) | 0.28 (86) | 0.28 (87) | 0.23 (96) | 0.25 (94) |
| S6 Sigmoid truth | – | 0.68 (60) | – | 0.31 (87) | 0.31 (89) | 0.25 (95) | 0.32 (91) | 0.26 (95) |
| S7 Linear truth | – | 0.76 (62) | – | 0.23 (94) | 0.34 (83) | 0.28 (94) | 0.37 (83) | 0.26 (95) |
| S8 No dose-response | – | 0.21 (94) | – | 0.57 (57) | 0.26 (84) | 0.24 (87) | 0.29 (86) | 0.23 (94) |
| S9 Dose-poor network | – | 0.28 (74) | – | 0.55 (72) | 0.21 (96) | 0.21 (96) | 0.23 (96) | 0.26 (97) |
| S10 Mildly sigmoid truth | – | 0.36 (69) | – | 0.40 (72) | 0.22 (96) | 0.22 (95) | 0.24 (96) | 0.23 (96) |
| S11 Very few trials | – | 0.46 (90) | – | 0.59 (85) | 0.41 (97) | 0.41 (97) | 0.47 (97) | 0.43 (98) |
| S12 Sigmoid truth and A-B antagonism | – | 0.68 (58) | – | 0.40 (75) | 0.38 (83) | 0.33 (86) | 0.31 (91) | 0.29 (94) |
| S13 Continuous outcome | – | 0.23 (67) | – | 0.40 (40) | 0.10 (96) | 0.10 (96) | 0.11 (96) | 0.11 (97) |
| S14 Continuous outcome, sigmoid truth | – | 0.68 (55) | – | 0.24 (71) | 0.21 (78) | 0.11 (95) | 0.20 (83) | 0.11 (96) |

#### Correctly specified model

In the base case the Emax DR-CNMA was close to unbiased for all target types (mean absolute bias at most 0.05 on the log odds ratio scale for regimens within the studied dose range), had the smallest or equal smallest RMSE of the fitted models for every target type, and had coverage between 94% and 96%. For randomised combinations its RMSE was 0.15, compared with 0.70 for split-node NMA and 0.36 for dose-response NMA without components, both of which estimate each combination from its own trials only. The same pattern held with 20, 30 and 120 trials, with high heterogeneity, and for a continuous outcome (S2 to S4, S11, S13). The advantage over split-node NMA was largest when data were sparse: with 20 trials the RMSE of split-node NMA for randomised combinations was 1.54, against 0.25 for the Emax DR-CNMA, and split-node NMA could not estimate 20% of these targets because the regimen was absent from, or disconnected in, the simulated network. For combinations and doses that were never randomised, which only the component models can estimate, the Emax DR-CNMA had coverage of 96% and 94% in the base case.

#### Ignoring dose or assuming linearity

When the truth was an Emax curve, the dose-ignoring CNMA was biased for every target type (mean absolute bias 0.13 for randomised single agents in the base case) because it averages over doses, and its coverage fell as the number of trials rose, from 90% with 20 trials to 51% with 120 trials for single agents. It also overestimated heterogeneity (median *τ̂* 0.25 against a true value of 0.20, compared with 0.20 for the Emax DR-CNMA; Table S4). The linear DR-CNMA performed worse still, with coverage of 55% for single agents and RMSE of 1.32 for the extrapolated dose.

#### Misspecified shape

The Emax DR-CNMA was not robust to a true shape outside or on the boundary of the Emax family. Under a sigmoid truth with Hill coefficient 3 (S6) its coverage for randomised regimens fell to 64%, under a linear truth (S7) to 80%, and with no dose-response above zero (S8), where the dose-ignoring CNMA is the true model, to 86%; with a continuous outcome and a sigmoid truth (S14), where the data are more informative, it fell to 48%. A mildly sigmoid truth (Hill coefficient 1.5, S10) did little harm (coverage 94%). In all these scenarios the split-node NMA kept nominal coverage for the regimens it could estimate, at the price of a larger RMSE for combinations. Misspecification also inflated the estimated heterogeneity (median *τ̂* 0.29 in S6). Interpolated doses were estimated well by the Emax model under most shapes (coverage 94% in S6 and 92% in S7), whereas the dose beyond the studied range was not (Table S1); extrapolation depends on the assumed shape.

#### Sigmoid Emax model

Adding a common Hill coefficient removed most of this loss. The sigmoid Emax DR-CNMA had coverage for randomised regimens of 93% under the sigmoid truth, 94% under the linear truth and 93% for the continuous outcome with a sigmoid truth, and it cost almost nothing when the Emax model was true (RMSE for never-randomised combinations 0.22 against 0.22 in the base case). It was not a complete remedy. The *N*(0, 0.5^2^) prior on the log Hill coefficient shrank the estimate towards 1 (mean posterior median 1.8 in S6, where the true value was 3), its coverage remained below nominal when there was no dose-response (88% in S8) and for interpolated doses in S14 (83%), and it had the convergence problems described above.

#### Model averaging

The model-averaged estimators were the most robust. The average over the additive forms had coverage of 92% to 97% across the four target types in every scenario without an interaction except S14, including the linear and flat truths, under which the Emax model failed, and the average over all six forms had coverage of at least 93% in 55 of 56 combinations of scenario and target type (range 89% to 98%). The lowest value was for interpolated doses with a continuous outcome and a sigmoid truth (89%), where the weight went almost entirely to the sigmoid model, whose Hill coefficient was pulled towards 1 by its prior. Averaging cost little when the Emax model was true: in the base case the RMSE of the average over all forms was 0.18 for randomised and 0.23 for never-randomised combinations, against 0.15 and 0.22 for the Emax DR-CNMA. The weights behaved sensibly: the mean weight of the true form was 0.63 for the linear model in S7 and 0.54 for the dose-ignoring model in S8, and the sigmoid model received 0.87 in S6, whereas in the base case the weight was shared between the Emax (0.44) and sigmoid (0.40) forms, which the data could not distinguish (Table S16). In the dose-poor network (S9) averaging lost precision (RMSE 0.26 against 0.21 for never-randomised combinations) because the linear model, which is wrong but hard to refute with one dose level per component, received a mean weight of 0.22.

Reporting the single form with the lowest DIC, instead of averaging, was less reliable: its coverage was 82% to 96% over all scenarios and target types, and 86% for randomised regimens in the dose-poor network (Table S2).

#### Interaction

With an antagonistic A-B interaction that the additive models omitted (S5), the additive Emax DR-CNMA was biased for combinations containing both components (coverage 74% for randomised combinations), while the model with interaction terms was unbiased with coverage of 95%, and the average over all forms had 93%. The 95% CrI of *γ_AB_* excluded zero in 50% of datasets, and in 5% when the true interaction was zero (Table S7). Including three unnecessary interaction terms cost precision for combinations (RMSE 0.26 against 0.15 in the base case) but did not affect coverage. Shape and interaction were confounded when the shape was wrong: under a sigmoid truth without interaction (S6) the interaction term of the Emax model absorbed part of the misfit, and its 95% CrI excluded zero in 19% of datasets. When a sigmoid shape and an interaction were both present (S12), only the sigmoid model with interactions (95% coverage for randomised combinations) and the average over all forms (93%) performed acceptably.

#### Dose-poor network

When three of the four components were studied at one dose level (S9), the Emax DR-CNMA retained its accuracy and coverage for regimens within the studied range (coverage 96% for randomised and 96% for never-randomised combinations). As Condition 2 predicts, *E*_1_ was recovered for every component in the scenarios in which the additive Emax model was correct, including component D, which was studied at a single dose in all scenarios (coverage 95% in the base case), while the posterior median of *κ_D_* stayed at its prior median of 1 (Table S3). The shape parameters of the other components were only weakly identified: 95% CrIs for *κ* were wide and their coverage was above nominal.

## 4 Applications

We applied the models to three networks that differ in outcome type, in the amount of dose information and in how well additivity can be expected to hold: antiemetic drugs for preventing postoperative vomiting (binary outcome, many drugs, sparse dose information); statins, ezetimibe and bempedoic acid for lowering low-density lipoprotein (LDL) cholesterol (continuous outcome, rich dose information, a well-characterised pharmacology); and aminosalicylates and corticosteroids for inducing remission of ulcerative colitis (binary outcome, oral and rectal routes as separate components). In each network we fitted the split-node NMA, the dose-ignoring CNMA, the dose-response NMA without components, and the linear, Emax and sigmoid Emax DR-CNMA; the Emax DR-CNMA with interactions between the pairs of components most often given together; the exchangeable-shape model; and a class model, with and without between-class interactions. Each model was run with four chains of 1,000 warm-up and 2,500 sampling iterations. All models converged (*R̂ ≤* 1.008 in every network), with at most one divergent transition. Prior sensitivity was examined for the Emax DR-CNMA by using log *κ_c_* ∼ *N*(0, 2^2^), a five times wider prior for *E*_1*c*_, and a wider prior for *τ* in turn. Tables 3 and 5 give the fit of the models in the three networks. The applications illustrate the method; none is a complete systematic review, and risk of bias and certainty of evidence were not assessed.

**Table 3.** Antiemetic prophylaxis and vomiting within 24 hours (246 trials, 636 arms): fit of the models. DIC, deviance information criterion; *p_D_*, effective number of parameters; CrI, credible interval. “Parameters of *g*” counts the structural parameters and excludes trial intercepts, random effects and *τ*.

| Model | Parameters of *g* | Residual deviance | *p<sub>D</sub>* | DIC | *τ* (95% CrI) |
|---|---|---|---|---|---|
| Split-node | 132 | 659.2 | 459.5 | 1118.7 | 0.40 (0.31 to 0.50) |
| Dose-ignoring | 12 | 661.9 | 411.1 | 1073.0 | 0.49 (0.41 to 0.57) |
| DR-NMA | 80 | 661.7 | 418.0 | 1079.6 | 0.42 (0.34 to 0.51) |
| Linear | 12 | 657.0 | 447.7 | 1104.8 | 0.62 (0.54 to 0.71) |
| Emax | 23 | 671.1 | 392.2 | 1063.2 | 0.42 (0.34 to 0.50) |
| Emax DR-CNMA + 4 interactions | 27 | 672.3 | 394.0 | 1066.4 | 0.42 (0.34 to 0.50) |
| Emax DR-CNMA, exchangeable shape | 25 | 669.5 | 393.7 | 1063.1 | 0.43 (0.34 to 0.51) |
| Class Emax DR-CNMA | 11 | 674.5 | 389.5 | 1064.0 | 0.42 (0.34 to 0.51) |
| Class Emax DR-CNMA + 3 interactions | 14 | 675.0 | 390.0 | 1065.0 | 0.42 (0.34 to 0.50) |
| Sigmoid DR-CNMA (common Hill coefficient) | 24 | 670.0 | 393.6 | 1063.6 | 0.42 (0.34 to 0.51) |

### 4.1 Drugs for preventing postoperative vomiting

#### Data

Weibel and colleagues’ Cochrane review of drugs for preventing PONV in adults after general anaesthesia^16^ made its arm-level data publicly available^29^. We used the outcome vomiting within 24 hours, for which the dataset contains 283 trials. Doses, timing and routes were taken from the review’s tables of study characteristics. We modelled eleven dose components: dexamethasone, ondansetron, granisetron, palonosetron, tropisetron, ramosetron, droperidol, haloperidol, amisulpride, metoclopramide and the neurokinin-1 antagonists (aprepitant and fosaprepitant, treated as one component), and one binary component, transdermal scopolamine. Standard doses were the recommended doses listed in the review (dexamethasone 4 mg, ondansetron 4 mg, granisetron 1 mg, palonosetron 0.075 mg, tropisetron 2 mg, ramosetron 0.3 mg, droperidol 0.625 mg, haloperidol 1 mg, amisulpride 5 mg, aprepitant 40 mg), taking the lower bound or a central value where a range is recommended; for metoclopramide, whose recommended dose of 25 to 50 mg was rarely studied, we used the most commonly studied dose of 10 mg, and for fosaprepitant the dose studied, 150 mg. Weight-based doses were converted using the mean weight reported by the trial or, failing that, 70 kg.

Of the 283 trials, 228 could be used as published, and 213 of these had at least two arms after exclusion of arms containing drugs outside the twelve components. Of the remaining 55 trials, 13 needed clarification that we did not pursue, and in 42 the review had pooled several dose arms of the same drug into one arm, which removes exactly the information a dose-response model needs. We obtained the original reports of 39 of these 42 trials and re-extracted the number of participants and of patients who vomited within 24 hours for every randomised arm, checking the sums over dose arms against the pooled numbers in the review. Six trials could not be used (four studied drugs outside the twelve components, one report did not give results by dose, and one was not in the review’s data for this outcome), and 33 trials with 115 arms were added. In 25 of them the re-extracted arms reproduced the review’s totals exactly. Eight were flagged as uncertain: in three the counts had to be read from a figure, in three the report gave totals that differed from those in the review and we used the report, in one the body weight needed to convert the dose was not reported, and in one the totals differed by one event. In two further trials the two lower dose arms did not report the outcome and only the placebo and highest-dose arms were used (Table S14). The re-extracted arms were checked against the original reports by the two authors independently, and no corrections were needed. The analysis included 246 trials with 636 arms (153 two-arm, 59 three-arm, 23 four-arm, 9 five-arm and 2 eight-arm trials), 41,000 participants and 10,907 events. Two sensitivity analyses concerned the data: one excluded the eight re-extracted trials flagged as uncertain, and one used only the 213 trials usable as published.

#### Network structure and identifiability

With every distinct regimen as a node, the network had 132 active nodes and no treatment. It was disconnected, consisting of seven subnetworks of which the largest contained 240 trials, and 89 of the 132 active nodes were informed by a single trial. The contrast design matrix of the split-node model had rank 126 for 132 parameters, and that of the dose-level additive model (Section 2.4) had rank 83 for 88 parameters, so neither is identified without prior information. The design matrices of the dose-ignoring and linear models had full rank (12 of 12). The network thus falls under Condition 3: the component dose-response models are identified where less structured models are not.

#### Model fit

The Emax DR-CNMA had a DIC of 1063.2, 55 points lower than the split-node NMA (1118.7): its residual deviance was higher (671.1 against 659.2, for 636 data points), but it used 392 rather than 460 effective parameters. It fitted better than the dose-response NMA without components (1079.6), the dose-ignoring CNMA (1073.0) and the linear DR-CNMA (1104.8); under the linear model the estimated heterogeneity was also larger. Both limits of the Emax family, an effect proportional to dose and an effect that does not depend on dose, were therefore rejected in favour of a saturating dose-response. The sigmoid (1063.6), exchangeable-shape (1063.1) and class (1064.0) models fitted about as well as the Emax DR-CNMA, and interaction terms did not improve the fit (1066.4 for the component model and 1065.0 for the class model). In the model average over the additive forms the weight was shared between the Emax (0.54) and sigmoid (0.45) forms, whose estimates were nearly identical.

The dose-ranging trials were decisive for this result. In the 213 trials usable as published, the DIC of the Emax DR-CNMA (881.7) and of the dose-ignoring CNMA (881.9) could not be distinguished, although the linear model was already rejected (905.0) (Table S15). Excluding the eight trials flagged as uncertain left the conclusions unchanged (DIC 1012.4 for the Emax DR-CNMA, 1017.6 for the dose-ignoring CNMA, 1046.2 for the linear model and 1063.8 for the split-node NMA; Table S15).

#### Component dose-response

Table 4 and Figure 4 show the estimates from the Emax DR-CNMA. At the standard dose the odds ratio for vomiting against no prophylaxis was 0.48 (0.41 to 0.57) for dexamethasone 4 mg, 0.38 (0.33 to 0.43) for ondansetron 4 mg, 0.26 (0.20 to 0.34) for granisetron 1 mg, 0.59 (0.47 to 0.70) for droperidol 0.625 mg, 0.64 (0.52 to 0.80) for metoclopramide 10 mg and 0.12 (0.07 to 0.19) for the NK_1_ antagonists. The data were informative about the shape for four components: the posterior contraction of log *κ_c_* was 0.76 for ondansetron (*κ* 0.40 (0.14 to 0.96)), 0.77 for granisetron (0.25 (0.10 to 0.65)), 0.67 for dexamethasone (1.46 (0.44 to 4.23)) and 0.56 for the NK_1_ antagonists (0.66 (0.15 to 2.10)); it was 0.27 for tropisetron, 0.22 for droperidol, and at most 0.06 for the other components. For palonosetron, which entered the analysis at one dose only, and for amisulpride, the posterior of *κ_c_* reproduced its prior while *E*_1*c*_ was estimated from the data, as Condition 2 states. For the 5-HT_3_ antagonists half the maximal effect was reached well below the standard dose, so that the curves were nearly flat above it: doubling the dose of ondansetron changed the odds ratio from 0.38 to 0.32 (0.28 to 0.37). For dexamethasone the half-maximal dose lay above the standard dose, and doubling the dose to 8 mg changed the odds ratio from 0.48 to 0.36 (0.30 to 0.42). The dose-ignoring CNMA returned a single odds ratio of 0.40 for dexamethasone and 0.36 for ondansetron at any dose. In the sigmoid model the Hill coefficient was 0.80 (0.43 to 1.60), giving no indication of a threshold. In the class model the half-maximal dose of the 5-HT_3_ antagonists was 0.31 (0.14 to 0.62) standard doses.

**Figure 4.**
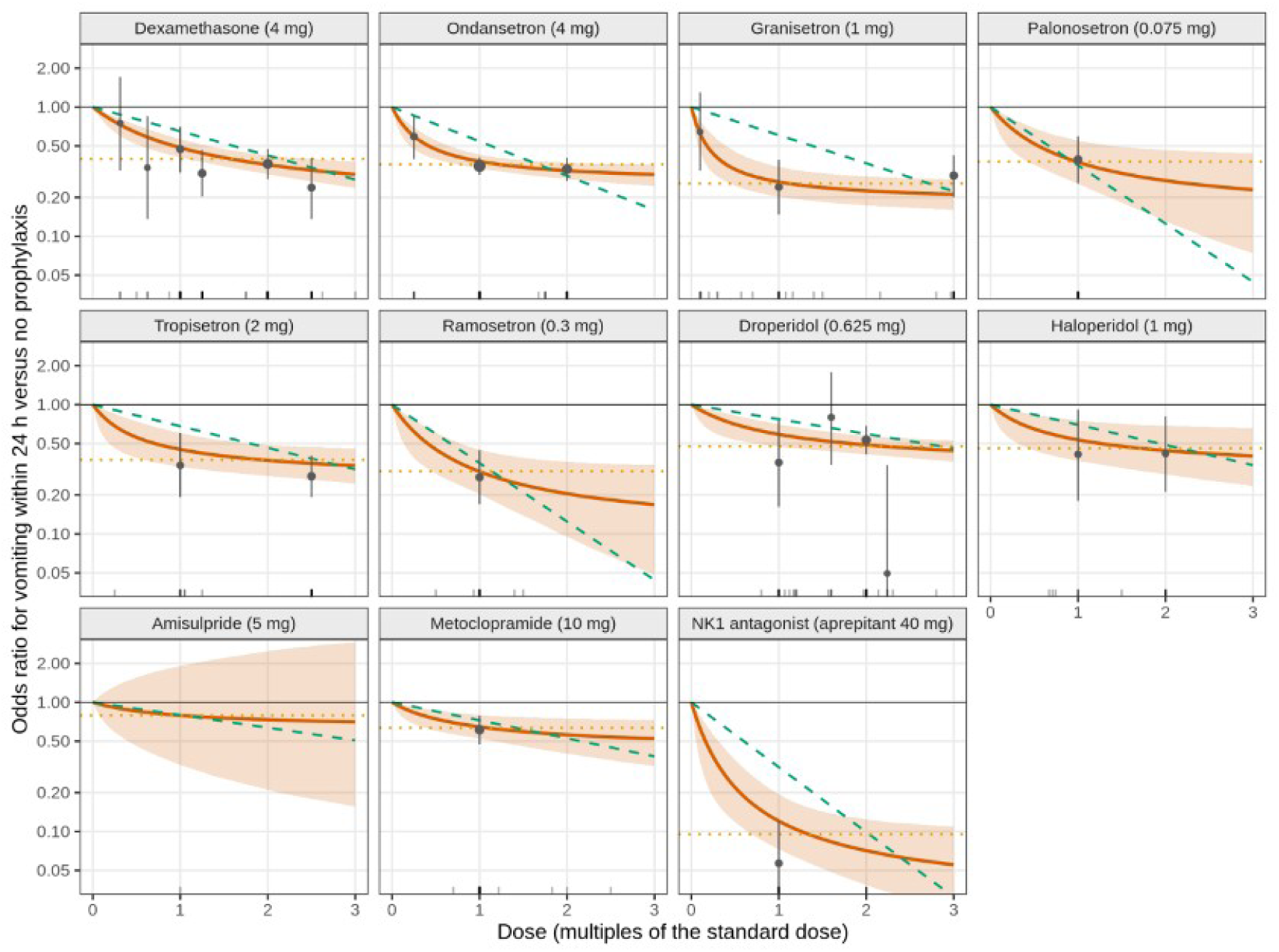
Antiemetic prophylaxis: dose-response of each component for vomiting within 24 hours. Solid line and band, posterior median and 95% credible interval from the Emax DR-CNMA; dashed line, linear DR-CNMA; dotted line, dose-ignoring CNMA; points and bars, single-agent nodes of the split-node NMA informed by at least two arms (point size proportional to the number of arms); ticks on the horizontal axis, doses studied.

**Table 4.**
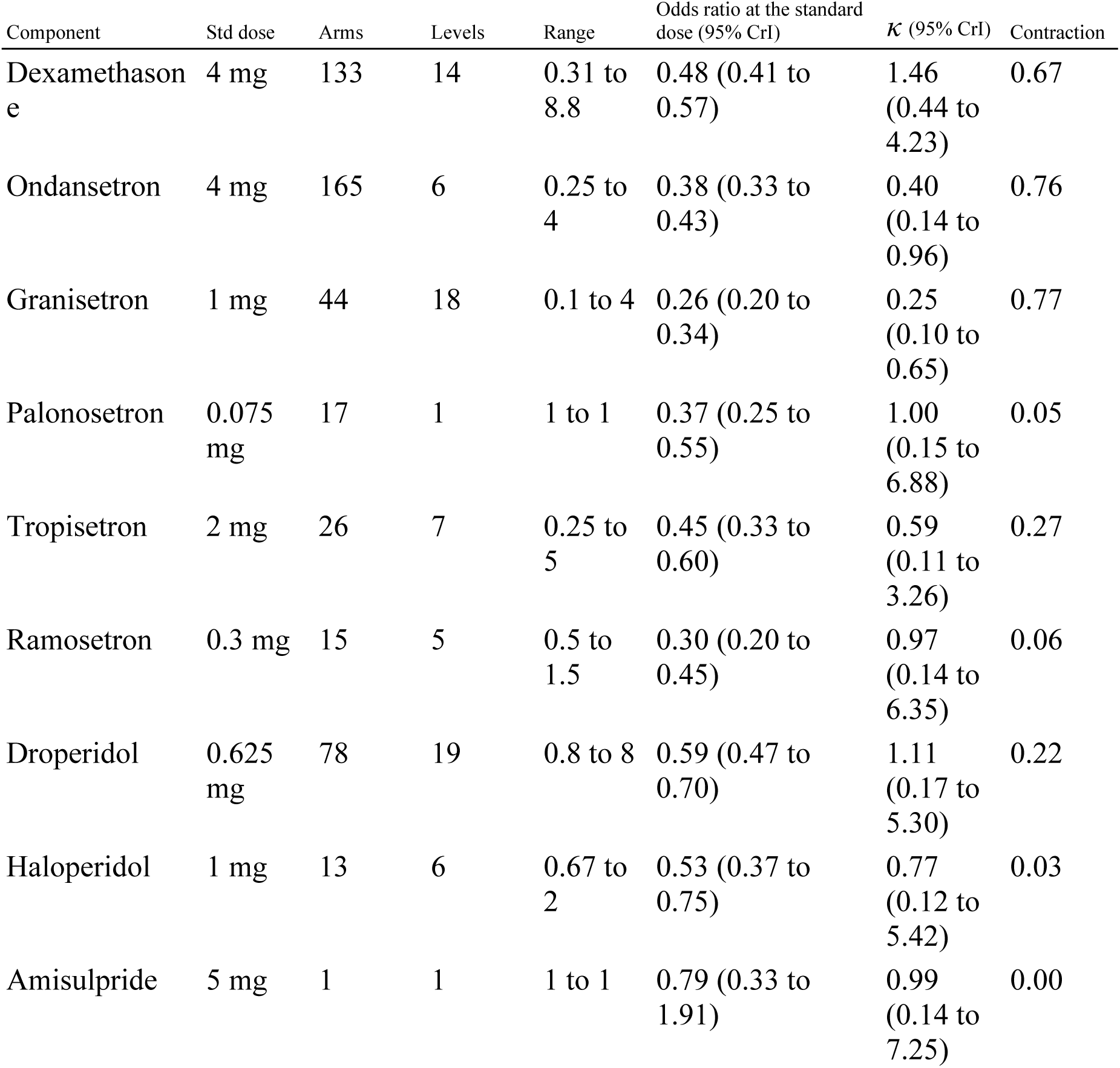
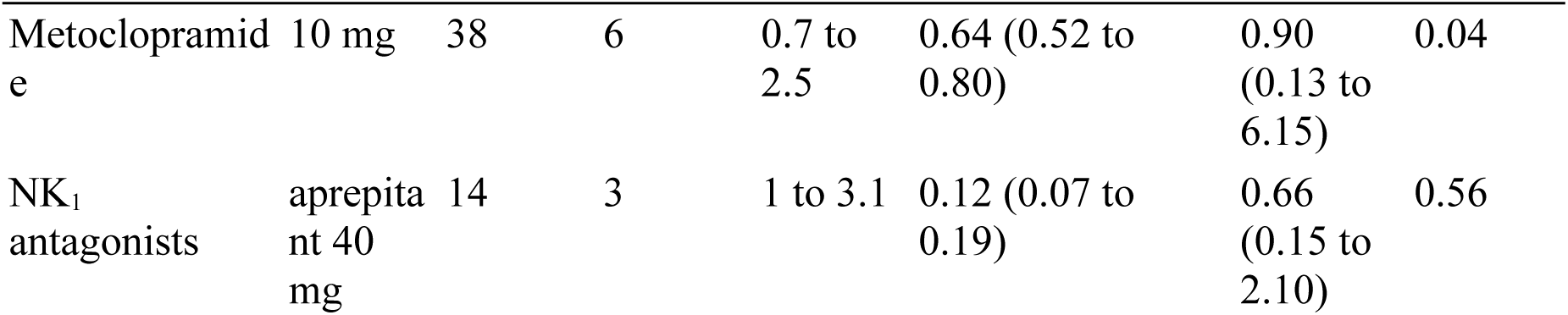
Antiemetic prophylaxis: estimates from the Emax DR-CNMA. *κ* is the dose giving half the maximal effect, in multiples of the standard dose; its prior median is 1 with 95% prior interval 0.14 to 7.1. Posterior contraction is one minus the ratio of the posterior to the prior variance of log *κ* (negative values, which arise from Monte Carlo error, are shown as 0).

| Component | Std dose | Arms | Levels | Range | Odds ratio at the standard dose (95% CrI) | *κ* (95% CrI) | Contraction |
|---|---|---|---|---|---|---|---|
| Dexamethasone | 4 mg | 133 | 14 | 0.31 to 8.8 | 0.48 (0.41 to 0.57) | 1.46 (0.44 to 4.23) | 0.67 |
| Ondansetron | 4 mg | 165 | 6 | 0.25 to 4 | 0.38 (0.33 to 0.43) | 0.40 (0.14 to 0.96) | 0.76 |
| Granisetron | 1 mg | 44 | 18 | 0.1 to 4 | 0.26 (0.20 to 0.34) | 0.25 (0.10 to 0.65) | 0.77 |
| Palonosetron | 0.075 mg | 17 | 1 | 1 to 1 | 0.37 (0.25 to 0.55) | 1.00 (0.15 to 6.88) | 0.05 |
| Tropisetron | 2 mg | 26 | 7 | 0.25 to 5 | 0.45 (0.33 to 0.60) | 0.59 (0.11 to 3.26) | 0.27 |
| Ramosetron | 0.3 mg | 15 | 5 | 0.5 to 1.5 | 0.30 (0.20 to 0.45) | 0.97 (0.14 to 6.35) | 0.06 |
| Droperidol | 0.625 mg | 78 | 19 | 0.8 to 8 | 0.59 (0.47 to 0.70) | 1.11 (0.17 to 5.30) | 0.22 |
| Haloperidol | 1 mg | 13 | 6 | 0.67 to 2 | 0.53 (0.37 to 0.75) | 0.77 (0.12 to 5.42) | 0.03 |
| Amisulpride | 5 mg | 1 | 1 | 1 to 1 | 0.79 (0.33 to 1.91) | 0.99 (0.14 to 7.25) | 0.00 |
| Metoclopramide | 10 mg | 38 | 6 | 0.7 to 2.5 | 0.64 (0.52 to 0.80) | 0.90 (0.13 to 6.15) | 0.04 |
| NK<sub>1</sub> antagonists | aprepitant 40 mg | 14 | 3 | 1 to 3.1 | 0.12 (0.07 to 0.19) | 0.66 (0.15 to 2.10) | 0.56 |

#### Regimens

Figure 5 compares the models for 19 regimens. For well-studied single agents the dose-response models agreed with the split-node NMA. For regimens informed by few trials the Emax DR-CNMA was much more precise: across the 132 nodes of the split network the median ratio of posterior standard deviations was 0.23 (0.19 for the 89 nodes informed by one trial and 0.43 for the others). The model also gave estimates for regimens that have not been randomised in this dataset, such as dexamethasone 4 mg with ondansetron 4 mg and droperidol 0.625 mg (odds ratio 0.11, 0.08 to 0.14) or dexamethasone 8 mg with aprepitant 40 mg (0.04, 0.03 to 0.07). These predictions rest on additivity. In the model with interactions all four interaction estimates were positive, in the direction of less-than-additive effects, with 95% CrIs that included zero (dexamethasone with ondansetron 0.19 (−0.12 to 0.50); dexamethasone with droperidol 0.29 (−0.12 to 0.70); Table S12), and the odds ratio of the triple combination became 0.16 (0.10 to 0.26). The data neither require nor exclude interactions of this size, and predictions for combinations of three or more drugs should be read with that uncertainty in mind.

**Figure 5.**
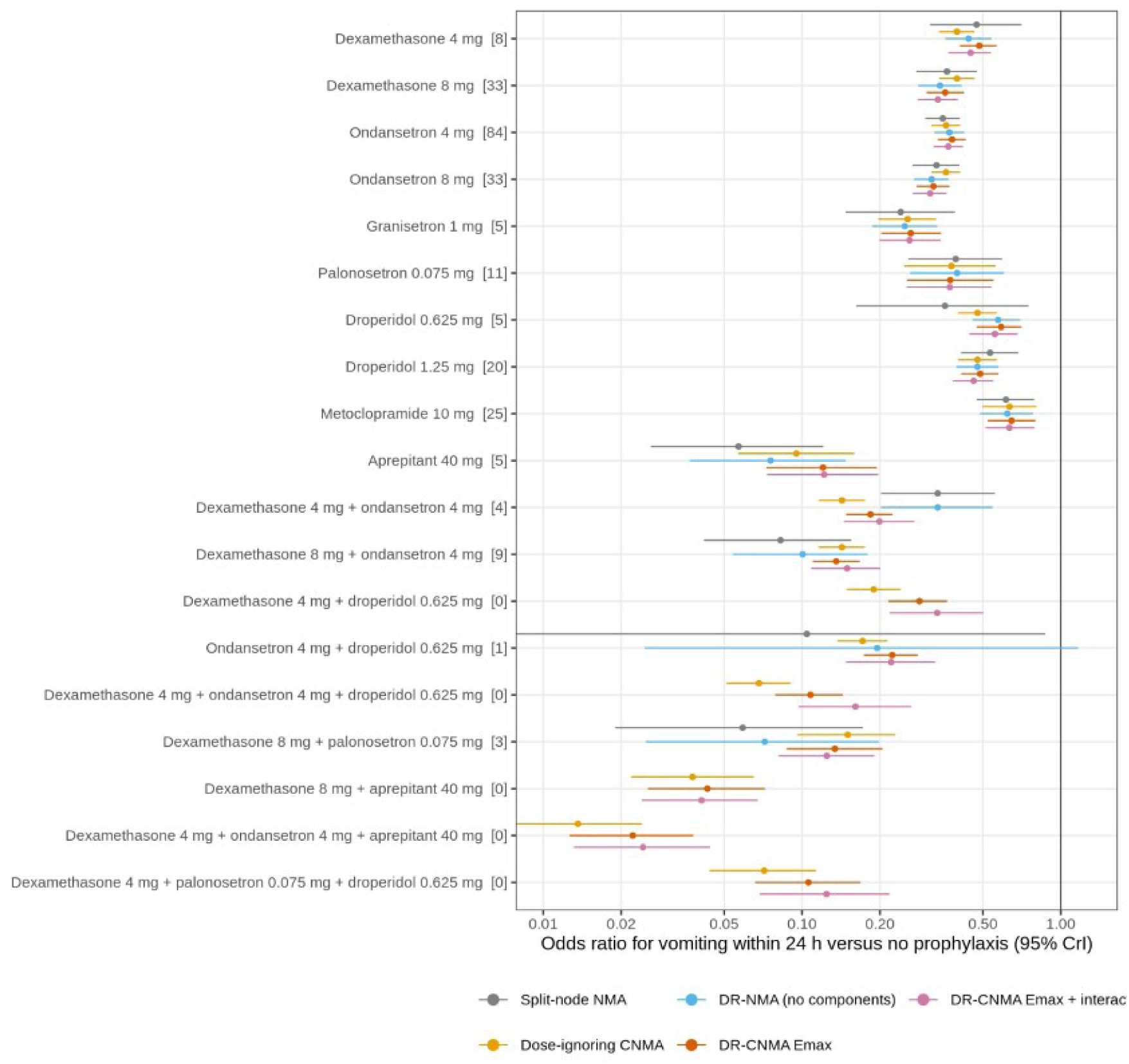
Antiemetic prophylaxis: odds ratios against no prophylaxis for 19 regimens under five models. The number of arms of each regimen in the dataset is given in brackets; regimens with zero arms have not been randomised in the dataset and can be estimated only by the component models.

#### Consistency with the split-node NMA

For 10 of the 132 nodes the 95% CrI of the split-node NMA excluded the DR-CNMA estimate, where six or seven would be expected by chance (Figure 6A, Table S10). Four were nodes informed by one or two small trials and weakly connected to the rest of the network, for which the split-node estimate under a vague prior is extreme. Three were granisetron doses studied only in two trials from one group, in which granisetron was far more effective than in the rest of the evidence; these trials were also among those with the largest increase in residual deviance under the DR-CNMA (Figure 6B, Table S11). The others were droperidol 1.4 mg, and dexamethasone 4 mg with ondansetron 4 mg, with or without droperidol 1.25 mg, for which the split-node NMA found a smaller effect than additivity predicts (odds ratio 0.33 against 0.18 for the two-drug combination). The disagreement is thus concentrated in a few identifiable trials and regimens rather than spread across the network, but it shows that the additive Emax model does not describe all of the evidence.

**Figure 6.**
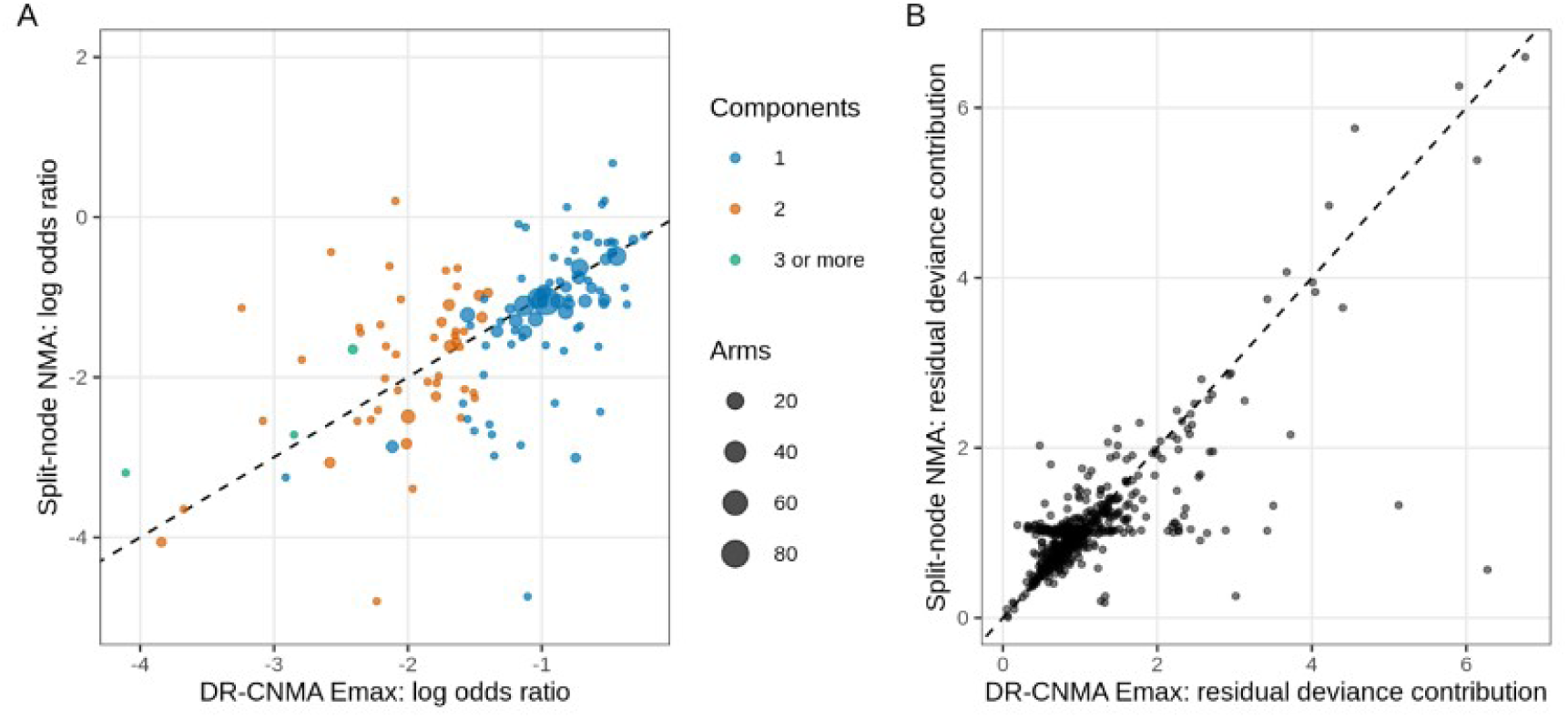
Antiemetic prophylaxis: agreement between the Emax DR-CNMA and the split-node NMA. (A) Posterior median log odds ratios against no prophylaxis for the 132 nodes of the split network. (B) Residual deviance contributions of the 636 arms.

#### Sensitivity to priors

Under the alternative priors the estimates of *E*_1*c*_ changed by at most 0.07 on the log odds ratio scale, and the posterior median of *τ* was 0.42 in all of them (Table S9). The estimates of *κ_c_* for components with little dose information moved with the prior, as expected; in the exchangeable-shape model the posterior medians of *κ_c_* were drawn together, to between 0.29 and 0.56 standard doses.

### 4.2 Statins, ezetimibe and bempedoic acid for lowering LDL cholesterol

#### Data

Trials were identified from a search of PubMed, Embase and Web of Science in November 2026 for randomised trials of statins, ezetimibe, bempedoic acid and their combinations. Of 2,437 reports judged potentially relevant at title and abstract screening, the full text of 1,261 could be obtained; 428 of these were set aside by rules applied to the text (secondary analyses and protocols, reports that did not mention randomisation or the drugs of interest, and trials concerned mainly with other lipid-lowering drugs) and 231 at a reading of the title page and abstract, and 602 were read in full. Eligible trials were parallel-group randomised trials in adults (or the first period of a cross-over trial reported separately) with at least two arms consisting only of placebo or no lipid-lowering drug, a statin at a fixed daily dose, ezetimibe, bempedoic acid, or combinations of these, that reported LDL cholesterol after 4 to 16 weeks of fixed-dose treatment. A lipid-lowering drug given at the same fixed dose in all arms was treated as part of each regimen. In trials with dose titration only the period before the first titration step was used. For each arm we extracted the mean percent change in LDL cholesterol from baseline with its standard deviation, standard error or confidence interval, or, when percent change was not reported, the baseline and follow-up means. Data were extracted in duplicate and disagreements were resolved against the source (Section 4.4).

In all, 310 trials met the criteria and had at least two usable arms. The main analysis included the 284 trials (740 arms, 79,887 participants) in which every arm was a fully specified regimen; the other trials randomised an add-on to background statin therapy that differed between patients and were added in a sensitivity analysis, in which the randomised drugs alone define the regimen. There were ten dose components (eight statins, ezetimibe and bempedoic acid), with the World Health Organization defined daily doses as standard doses (atorvastatin 20 mg, rosuvastatin 10 mg, simvastatin 30 mg, pravastatin 30 mg, lovastatin 45 mg, fluvastatin 60 mg, pitavastatin 2 mg, cerivastatin 0.2 mg, ezetimibe 10 mg, bempedoic acid 180 mg). The percent change was reported for 599 of the 773 arms before pooling of identical regimens within trials and was computed from baseline and follow-up means or from the absolute change for 162; for 12 arms only a median was available. A measure of dispersion was missing for 417 arms, for which we assumed a standard deviation of 15.9 percentage points, the median of the reported values.

#### Scale

The outcome was analysed on two scales with the normal likelihood (1a). On the log ratio scale, *y* = log (1+ percent change /100) with a standard error obtained by the delta method, additivity of the component functions means that the drugs multiply the LDL cholesterol concentration by independent factors. On the percent scale additivity means that percentage point reductions add. The log ratio scale was pre-specified as primary, for two reasons: proportional reductions by drugs with different mechanisms are expected to combine multiplicatively, and a contrast between two arms of a trial on the log ratio scale does not depend on whether baseline was measured without treatment or on a background drug common to both arms, whereas a difference in percent change does. Priors on the log ratio scale were those of Section 2.5 with *τ* ∼ Uniform (0, 1); on the percent scale *E*_1*c*_ *, γ* ∼ *N*(0, 100^2^) and *τ* ∼ Uniform (0, 50). Results on the log ratio scale are reported as percent changes, 100(*e^g^ −* 1).

#### Network structure and model fit

The split network had 68 nodes including no treatment, of which 20 were informed by one trial; the contrast design matrix of the split-node model had rank 66 for 67 parameters and those of the dose-level additive, linear and dose-ignoring models had full rank. In contrast with the antiemetic network, dose information was abundant: atorvastatin, rosuvastatin and simvastatin were each studied at 5 to 10 dose levels in more than 130 arms. On the log ratio scale the dose-ignoring CNMA (DIC 1417.0) and the linear DR-CNMA (1441.5) fitted far worse than the split-node NMA (1316.5), the Emax DR-CNMA fitted as well (1317.7), and the sigmoid Emax DR-CNMA fitted best (1296.4), with the same residual deviance as the split-node NMA (741.2 against 741.5 for 740 arms), about 20 fewer effective parameters and the same heterogeneity (*τ* 0.059 against 0.059; Table 5).

**Table 5.** LDL cholesterol and ulcerative colitis networks: fit of the models. DIC values are comparable within a panel only.

| *A. LDL cholesterol, log ratio of follow-up to baseline; 284 trials, 740 arms* |  |  |  |  |
| Model | Residual deviance | *p<sub>D</sub>* | DIC | *τ* (95% CrI) |
|---|---|---|---|---|
| Split-node | 741.5 | 575.0 | 1316.5 | 0.06 (0.05 to 0.07) |
| Dose-ignoring | 762.3 | 654.7 | 1417.0 | 0.11 (0.11 to 0.12) |
| DR-NMA | 752.7 | 570.2 | 1322.9 | 0.06 (0.05 to 0.07) |
| Linear | 744.0 | 697.5 | 1441.5 | 0.18 (0.16 to 0.19) |
| Emax | 750.2 | 567.5 | 1317.7 | 0.06 (0.06 to 0.07) |
| Sigmoid | 741.2 | 555.2 | 1296.4 | 0.06 (0.05 to 0.07) |
| Emax + int. | 753.3 | 566.8 | 1320.1 | 0.06 (0.06 to 0.07) |
| Emax DR-CNMA + dose-dependent interactions | 751.2 | 571.3 | 1322.5 | 0.06 (0.06 to 0.07) |
| Emax DR-CNMA, exchangeable shape | 751.3 | 566.5 | 1317.8 | 0.06 (0.06 to 0.07) |
| Class Emax DR-CNMA | 740.1 | 629.2 | 1369.3 | 0.09 (0.09 to 0.10) |
| Class Emax DR-CNMA + interactions | 741.6 | 630.4 | 1372.0 | 0.09 (0.09 to 0.10) |
| *B. LDL cholesterol, percent change from baseline (percentage points); 284 trials, 740 arms* |  |  |  |  |
| Model | Residual deviance | *p<sub>D</sub>* | DIC | *τ* (95% CrI) |
| Split-node | 753.2 | 583.8 | 1337.0 | 4.0 (3.6 to 4.5) |
| Dose-ignoring | 752.0 | 658.4 | 1410.4 | 7.5 (7.0 to 8.2) |
| DR-NMA | 758.7 | 581.2 | 1339.9 | 4.2 (3.8 to 4.7) |
| Linear | 746.2 | 708.8 | 1455.0 | 13.6 (12.6 to 14.6) |
| Emax | 760.2 | 584.3 | 1344.5 | 4.5 (4.0 to 5.0) |
| Sigmoid | 758.9 | 568.8 | 1327.7 | 4.1 (3.7 to 4.6) |
| Emax + int. | 760.0 | 575.5 | 1335.5 | 4.2 (3.8 to 4.7) |
| Emax DR-CNMA + dose-dependent interactions | 758.2 | 580.1 | 1338.3 | 4.3 (3.9 to 4.8) |
| Emax DR-CNMA, exchangeable shape | 762.6 | 582.4 | 1345.0 | 4.4 (4.0 to 4.9) |
| Class Emax DR-CNMA | 743.7 | 634.9 | 1378.6 | 6.4 (5.9 to 7.0) |
| Class Emax DR-CNMA + interactions | 745.0 | 637.4 | 1382.4 | 6.4 (5.9 to 6.9) |
| *C. Ulcerative colitis, remission (log odds ratio scale); 58 trials, 136 arms* |  |  |  |  |
| Model | Residual deviance | *p<sub>D</sub>* | DIC | *τ* (95% CrI) |
| Split-node | 136.4 | 113.4 | 249.8 | 0.31 (0.09 to 0.53) |
| Dose-ignoring | 141.5 | 101.8 | 243.3 | 0.41 (0.27 to 0.57) |
| DR-NMA | 140.9 | 98.2 | 239.1 | 0.31 (0.15 to 0.47) |
| Linear | 141.4 | 110.5 | 251.9 | 0.58 (0.43 to 0.76) |
| Emax | 142.2 | 100.0 | 242.2 | 0.37 (0.23 to 0.54) |
| Sigmoid | 142.2 | 100.2 | 242.4 | 0.38 (0.24 to 0.53) |
| Emax + int. | 140.6 | 96.8 | 237.4 | 0.30 (0.14 to 0.46) |
| Emax DR-CNMA, exchangeable shape | 141.9 | 99.8 | 241.7 | 0.37 (0.24 to 0.54) |
| Class Emax DR-CNMA | 142.1 | 93.0 | 235.1 | 0.34 (0.21 to 0.49) |
| Class Emax DR-CNMA + interactions | 139.7 | 89.7 | 229.4 | 0.28 (0.14 to 0.43) |

The model average over the additive forms therefore put all its weight on the sigmoid model. The Hill coefficient was 0.51 (0.44 to 0.61): the dose-response was flatter than a hyperbolic Emax curve, as expected for drugs whose effect is close to linear in the logarithm of dose over the licensed range. A class model in which all statins shared one curve on the defined-daily-dose scale fitted clearly worse (1369.3); the statins differ in potency per defined daily dose.

#### Component dose-response

Table 6 and Figure 7 show the estimates. At the standard dose the sigmoid model estimated a change in LDL cholesterol of −40.8 (−41.9 to −39.5)% for atorvastatin 20 mg, −44.7 (−45.9 to −43.4)% for rosuvastatin 10 mg, −36.3 (−37.6 to −35.0)% for simvastatin 30 mg, −26.5 (−29.0 to −23.9)% for pravastatin 30 mg and −21.5 (−22.6 to −20.5)% for ezetimibe 10 mg. The curves reproduced the split-node estimates at the individual doses (Figure 7): for atorvastatin 10, 20, 40 and 80 mg the sigmoid model gave −35.7%, −40.8%, −45.2% and −48.8%, and the split-node NMA −34.5%, −40.7%, −45.3% and −48.4%, that is, an additional reduction of four to five percentage points for each doubling of the dose, in line with the established dose-response of statins^30^. The shape parameters of the three most studied statins were determined almost entirely by the data (posterior contraction of log *κ_c_* 0.98 to 0.99 in the Emax model), in contrast with the antiemetic network. Ezetimibe was studied almost only at 10 mg, and bempedoic acid entered the main analysis in three arms only; for these components *E*_1*c*_ was estimated and the shape was not (contraction 0.34 and 0.01).

**Figure 7.**
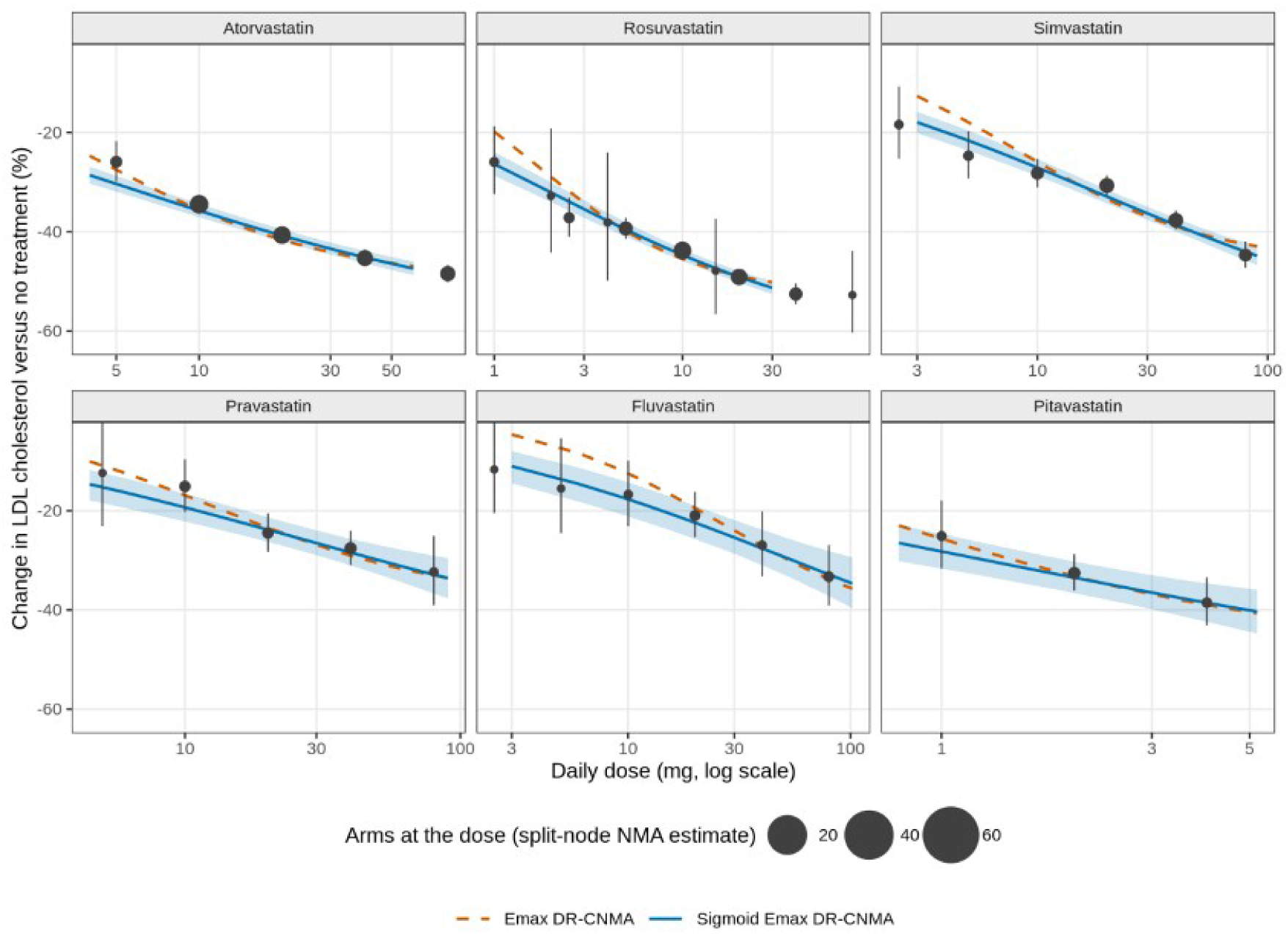
LDL cholesterol: dose-response of six statins on the log ratio scale, shown as percent change against no treatment. Solid line and band, posterior median and 95% credible interval from the sigmoid Emax DR-CNMA; dashed line, Emax DR-CNMA; points and bars, single-agent nodes of the split-node NMA (point size proportional to the number of arms). Curves are drawn up to three standard doses.

**Table 6.** LDL cholesterol: estimates on the log ratio scale, expressed as percent change in LDL cholesterol against no treatment at the standard dose (the World Health Organization defined daily dose). *κ* and posterior contraction as in Table 4.

| Component | Std dose | Arms | Levels | Range | Emax: change at std dose (%) | *κ* (95% CrI) | Contraction | Sigmoid: change at std dose (%) |
|---|---|---|---|---|---|---|---|---|
| Atorvastatin | 20 mg | 234 | 5 | 0.25 to 4 | −41.6 (−42.9 to −40.4) | 0.29 (0.24 to 0.34) | 0.99 | −40.8 (−41.9 to −39.5) |
| Rosuvastatin | 10 mg | 188 | 10 | 0.1 to 8 | −45.5 (−46.7 to −44.2) | 0.24 (0.19 to 0.30) | 0.99 | −44.7 (−45.9 to −43.4) |
| Simvastatin | 30 mg | 138 | 6 | 0.083 to 2.7 | −36.9 (−38.3 to −35.5) | 0.37 (0.27 to 0.48) | 0.98 | −36.3 (−37.6 to −35.0) |
| Pravastatin | 30 mg | 27 | 5 | 0.17 to 2.7 | −26.9 (−29.5 to −24.2) | 0.53 (0.26 to 1.10) | 0.86 | −26.5 (−29.0 to −23.9) |
| Lovastatin | 45 mg | 6 | 4 | 0.22 to 1.8 | −33.0 (−38.9 to −26.8) | 0.53 (0.20 to 1.61) | 0.72 | −32.6 (−37.9 to −27.0) |
| Fluvastatin | 60 mg | 21 | 7 | 0.042 to 1.3 | −31.2 (−35.4 to −26.5) | 0.57 (0.22 to 1.62) | 0.75 | −30.7 (−34.5 to −26.5) |
| Pitavastatin | 2 mg | 22 | 3 | 0.5 to 2 | −33.2 (−36.5 to −29.7) | 0.58 (0.24 to 1.13) | 0.85 | −33.5 (−36.6 to −30.2) |
| Cerivastatin | 0.2 mg | 3 | 3 | 1 to 2 | −28.8 (−34.9 to −22.5) | 0.87 (0.15 to 4.51) | 0.26 | −30.2 (−35.3 to −25.1) |
| Ezetimibe | 10 mg | 155 | 3 | 0.5 to 2 | −21.6 (−22.8 to −20.5) | 0.29 (0.06 to 1.55) | 0.34 | −21.5 (−22.6 to −20.5) |
| Bempedoic acid | 180 mg | 3 | 1 | 1 to 1 | −21.4 (−28.4 to −13.7) | 1.02 (0.14 to 7.10) | 0.01 | −21.7 (−28.5 to −14.3) |

#### Combinations and the scale of additivity

The additive sigmoid model on the log ratio scale predicted the randomised combinations of a statin with ezetimibe well: for atorvastatin 10, 20 and 40 mg with ezetimibe 10 mg it gave −49.6%, −53.5% and −57.0%, against −50.6%, −54.9% and −57.8% from the split-node NMA (Table S18). For 3 of the 67 active nodes the 95% CrI of the split-node NMA excluded the estimate of the sigmoid model, as many as expected by chance, and the median ratio of posterior standard deviations was 0.55. Adding interaction terms to the Emax model did not improve the fit on the log ratio scale (DIC 1320.1 with constant and 1322.5 with dose-dependent interactions, against 1317.7). The dose-dependent interactions between statins and ezetimibe were all close to zero. Two of the four constant interactions had 95% CrIs that excluded zero, in the direction of a slightly larger combined effect (atorvastatin with ezetimibe −7.0 (−10.5 to −3.2)%, simvastatin with ezetimibe −4.5 (−8.5 to −0.6)%, relative to multiplicative effects; Table S19). Since these were estimated within the Emax model, which the sigmoid model showed to have the wrong shape, and the simulation study showed that interaction terms absorb misfit of the shape, we do not read them as evidence against additivity; a sigmoid model with interactions was not fitted. On the percent scale the corresponding interaction model improved the fit of the Emax model by 9 points (Table 5), with interaction estimates of different sign for different statins (Table S19), and every component model fitted worse relative to the split-node NMA than on the log ratio scale. DIC values are not comparable between the two scales, but within each scale the pattern is the one expected if the drugs act approximately multiplicatively: the additive model needed no interaction terms to match the split-node NMA on the log ratio scale, and it needed them on the percent scale.

#### Sensitivity analyses

Adding the 26 trials with mixed background statin therapy left the ranking of the models and the estimates for the statins and ezetimibe unchanged (Table S20) and brought 13 more bempedoic acid arms, all on background statins; the estimated effect of bempedoic acid 180 mg changed from −21.7 (−28.5 to −14.3)% to −18.6 (−21.7 to −15.3)%. Results under the alternative priors differed from the main analysis only in the shape parameters of components with little dose information (DIC 1316.5, 1316.7 and 1317.2 against 1317.7).

### 4.3 Aminosalicylates and corticosteroids for inducing remission of ulcerative colitis

#### Data

Trials were identified from the same search for randomised trials of oral and rectal aminosalicylates and corticosteroids in active mild-to-moderate ulcerative colitis. Of 552 reports judged potentially relevant at title and abstract screening, the full text of 214 could be obtained, and all were read in full. Eligible trials were randomised trials of induction treatment with at least two arms consisting only of placebo, oral mesalazine, sulfasalazine, olsalazine, balsalazide, budesonide or beclometasone dipropionate, rectal aminosalicylates or corticosteroids, or combinations of these, that reported the number of patients in remission or with a clinical response at the end of induction (2 to 12 weeks). Maintenance trials were excluded. Remission was taken as defined by each trial, preferring combined clinical and endoscopic remission, then clinical remission. In all, 93 trials were eligible; 58 trials (136 arms, 11,890 participants, 4,535 remissions) contributed to the analysis of remission and 61 to that of response, after arms of a trial that differed only in formulation or dosing frequency had been pooled. There were 13 dose components for remission, with each drug by each route as a separate component (Table 7); standard doses were 2.4 g for oral mesalazine, 1 g for rectal 5-aminosalicylic acid, 9 mg for oral and 2 mg for rectal budesonide, and usual doses for the others. The class model had four components: oral aminosalicylates on a scale of 5-aminosalicylic acid content, rectal aminosalicylates, oral corticosteroids and rectal corticosteroids.

**Table 7.** Ulcerative colitis: odds ratios of remission against placebo at the standard dose. *κ* and posterior contraction as in Table 4.

| Component | Std dose | Arms | Levels | Range | Emax OR (95% CrI) | *κ* (95% CrI) | Contraction | Sigmoid OR (95% CrI) |
|---|---|---|---|---|---|---|---|---|
| Oral mesalazine | 2.4 g | 49 | 13 | 0.33 to 2 | 2.27 (1.65 to 3.16) | 0.92 (0.22 to 4.01) | 0.48 | 2.34 (1.71 to 3.26) |
| Oral sulfasalazine | 3 g | 4 | 2 | 0.67 to 1 | 1.44 (0.69 to 3.02) | 1.04 (0.15 to 6.72) | 0.02 | 1.52 (0.73 to 3.19) |
| Oral olsalazine | 2 g | 1 | 1 | 1.5 to 1.5 | 2.30 (1.01 to 5.46) | 0.95 (0.14 to 6.63) | 0.03 | 2.42 (1.01 to 5.82) |
| Oral balsalazide | 6.75 g | 4 | 3 | 0.33 to 1 | 2.31 (1.15 to 4.71) | 0.94 (0.13 to 7.00) | 0.00 | 2.35 (1.18 to 4.84) |
| Rectal 5-aminosalicylic acid | 1 g | 24 | 4 | 1 to 4 | 3.39 (2.42 to 4.81) | 0.39 (0.09 to 1.28) | 0.55 | 3.42 (2.46 to 4.80) |
| Rectal 4-aminosalicylic acid | 2 g | 1 | 1 | 1 to 1 | 3.35 (0.75 to 14.57) | 1.00 (0.14 to 7.16) | 0.00 | 3.46 (0.80 to 15.39) |
| Oral budesonide | 9 mg | 6 | 2 | 0.67 to 1 | 2.19 (1.36 to 3.68) | 1.08 (0.15 to 7.39) | 0.02 | 2.21 (1.36 to 3.67) |
| Oral beclometasone dipropionate | 5 mg | 2 | 1 | 1 to 1 | 2.44 (1.18 to 5.06) | 1.01 (0.14 to 7.04) | 0.00 | 2.50 (1.20 to 5.14) |
| Rectal budesonide | 2 mg | 17 | 3 | 1 to 2 | 2.06 (1.49 to 3.01) | 0.98 (0.16 to 5.53) | 0.23 | 2.11 (1.48 to 3.13) |
| Rectal beclometasone dipropionate | 3 mg | 5 | 1 | 1 to 1 | 3.56 (1.89 to 6.67) | 1.00 (0.14 to 7.24) | 0.00 | 3.58 (1.90 to 6.72) |
| Rectal prednisolone | 25 mg | 8 | 6 | 0.4 to 1.6 | 2.20 (1.36 to 3.61) | 0.77 (0.11 to 5.73) | 0.00 | 2.25 (1.38 to 3.77) |
| Rectal hydrocortisone | 100 mg | 1 | 1 | 1 to 1 | 1.91 (0.75 to 4.96) | 0.99 (0.13 to 7.35) | 0.00 | 1.97 (0.77 to 5.02) |
| Rectal methylprednisolone | 20 mg | 1 | 1 | 1 to 1 | 1.80 (0.57 to 5.57) | 0.99 (0.14 to 7.24) | 0.00 | 1.83 (0.56 to 5.78) |

#### Model fit and dose-response

The outcome is beneficial, so odds ratios above 1 favour treatment. Dose information was limited to oral mesalazine (13 dose levels between 0.8 and 4.8 g), rectal 5-aminosalicylic acid (1 to 4 g) and rectal budesonide. The linear DR-CNMA was rejected (DIC 251.9), but the Emax (242.2), sigmoid (242.4) and dose-ignoring (243.3) models could not be distinguished, and all fitted better than the split-node NMA (249.8; Table 5). The data therefore do not establish a dose-response within the studied range, and the model-averaged weights were 0.40 for the Emax, 0.36 for the sigmoid and 0.23 for the dose-ignoring form. In the Emax model the odds ratio of remission was 2.27 (1.65 to 3.16) for oral mesalazine 2.4 g and 3.39 (2.42 to 4.81) for rectal 5-aminosalicylic acid 1 g, with *κ* of 0.92 (0.22 to 4.01) and 0.39 (0.09 to 1.28) standard doses (posterior contraction 0.48 and 0.55); the model-averaged odds ratio was 2.34 (1.68 to 3.31) at 2.4 g and 2.82 (1.90 to 4.28) at 4.8 g of oral mesalazine (Figure 8). The uncertainty about the form is carried into these intervals, which is the purpose of averaging.

**Figure 8.**
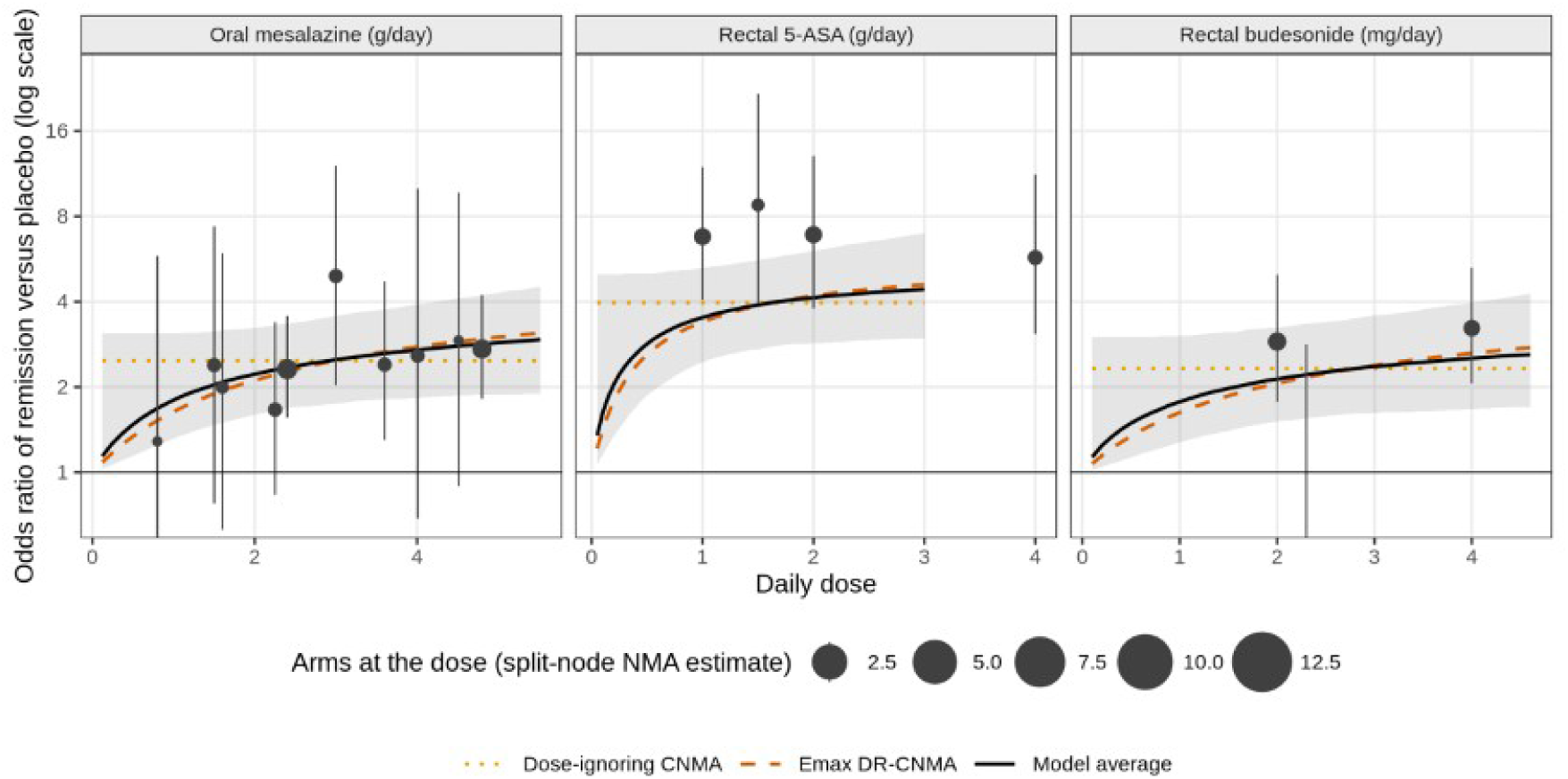
Ulcerative colitis: dose-response of oral mesalazine, rectal 5-aminosalicylic acid and rectal budesonide for remission. Solid line and band, model average over the additive forms with 95% credible interval; dashed line, Emax DR-CNMA; dotted line, dose-ignoring CNMA; points and bars, single-agent nodes of the split-node NMA. Curves are drawn up to three standard doses.

#### Interactions

Unlike in the other two networks, additivity was contradicted. Adding interactions improved the fit of the Emax model (DIC 237.4) and of the class model (229.4 against 235.1), and lowered the estimated heterogeneity (*τ* 0.28 against 0.34). The interaction between oral and rectal aminosalicylates corresponded to a ratio of odds ratios of 0.44 (0.19 to 0.99), and that between rectal aminosalicylates and rectal corticosteroids to 0.31 (0.16 to 0.61): the combinations were better than either component but clearly less effective than the product of the component odds ratios would predict. This is plausible, since the two components of each pair act on the same inflamed mucosa and the proportion of patients in remission cannot exceed one, and the additive model overestimated the effect of the five randomised combination arms (for example an odds ratio of 9.35 for oral mesalazine 4 g with a 1 g enema under the additive Emax model, 5.71 with interaction and 6.26 in the split-node NMA; Table S21). The interaction estimates rest on few combination arms, and they depend on the logit scale. Interaction estimates are in Table S24, and the analysis of clinical response gave the same picture (Tables S22 and S23).

### 4.4 Data extraction for the lipid and ulcerative colitis networks

For these two networks, arm-level data were independently extracted in duplicate in accordance with written protocols that specified the eligibility criteria, the outcome and time point, and a fixed output structure with the location of every number in the source. Each report was extracted twice, by two independent extractors (A and B) working without access to each other’s records: the first extraction assessed eligibility and recorded the arm-level data, and the second repeated the procedure. The two extractions were compared field by field. Where they agreed, or where one had left a field empty and the other had filled it, the data were merged by rule. Material disagreements (eligibility, the definition of arms, the outcome values and their dispersion or denominators, the time point) were adjudicated in a third independent extraction, again under a written protocol that required the disputed values to be verified in the source and the reasons to be recorded. In the lipid network, 348 reports were extracted twice and 91 were adjudicated; in the ulcerative colitis network, 97 and 39, respectively. The protocols, both extractions, the adjudication records, and the final datasets are provided with the code. All extracted data were then checked against the original reports independently by the two authors; no corrections were needed.

## 5 Discussion

We have set out a network meta-analysis model in which the effect of a regimen is the sum of component-specific dose-response functions, and have examined when it is identified, how it performs, and what it adds in three clinical networks. Four results seem to us the most useful.

First, the reparameterisation of the Emax function by its value at a standard dose separates what meta-analytic data usually can estimate, the effect at the usual dose, from what they often cannot, the shape of the curve. In the simulations and in the applications the effect at the standard dose was estimated with nominal coverage and was insensitive to the prior even for components studied at a single dose, for which the conventional *E_max_* and *ED*_50_ are both unidentified. The parameterisation also places the dose-ignoring CNMA and the linear dose model at the two ends of one family, so that the question of whether dose matters becomes a question about one parameter per component.

Second, when its assumptions held, the DR-CNMA was more accurate than every alternative for every type of target, and the gain was largest where it is most needed: for combinations informed by few trials, in small networks, and for regimens that have not been randomised. The alternatives each failed in a predictable way. Ignoring dose gave biased estimates and overstated heterogeneity whenever effects depended on dose, and its coverage deteriorated as evidence accumulated. Treating combinations as unrelated agents, as current dose-response NMA does, or treating every regimen as a node, wasted the information that combinations share with their components.

Third, a single pre-specified shape is not robust. Under a sigmoid or linear truth, or with no dose-response at all, the coverage of the Emax DR-CNMA for randomised regimens fell to between about 50% and 85%, while the split-node NMA remained valid for the regimens it could estimate. Averaging over the candidate forms with weights based on DIC restored coverage to between 89% and 98% across all scenarios and target types, at a small cost in precision when the Emax model was true, whereas selecting the form with the lowest DIC and reporting it alone did not. We therefore recommend the model-averaged DR-CNMA, with the no-dose-response, linear, Emax and sigmoid Emax forms and the corresponding models with pre-specified interactions as members, as the primary analysis, and the split-node NMA as the reference against which it is checked. The average is not assumption-free: all members are additive on the chosen scale apart from the specified interactions, all are monotone, and the weights are not posterior model probabilities. In a network with one dose level for most components the average was less precise than the Emax model because the data could not refute the linear form; when dose information is this poor it is reasonable to restrict the average to the forms that are pharmacologically plausible.

Fourth, the three applications show the range of situations in which the model is informative. In the antiemetic network, with many drugs and little dose information, the component dose-response model fitted better than a network of 132 separate regimens, gave much more precise estimates, and rejected both a dose-proportional effect and the absence of a dose-response; it located the standard doses of the 5-HT_3_ antagonists on the flat upper part of their curves and that of dexamethasone on the rising part, which is consistent with the recommended dose range of 4 to 8 mg for dexamethasone^15,16^. This was possible only after the per-dose arms of 33 dose-ranging trials, which the source review had pooled, were recovered from the original reports: without them the same model could not tell a saturating dose-response from none. In the lipid network, with rich dose information, the model reproduced the known dose-response of statins and the split-node estimates for statin and ezetimibe combinations with about half the posterior standard deviation, and the comparison of the two outcome scales showed that additivity is a statement about a scale: effects that were close to additive on the log ratio scale required interaction terms on the percent scale. In the ulcerative colitis network the data did not establish a dose-response for oral mesalazine within the studied range, and additivity failed for combinations of oral with rectal aminosalicylates and of rectal aminosalicylates with rectal corticosteroids. A model that can report that dose does not demonstrably matter, or that components do not add, is doing what it should; in each case the conclusion came from comparing nested or neighbouring models rather than from the primary model alone.

Two practical points follow. Dose information in a trial network resides largely in its dose-ranging trials, and the common practice of pooling the dose arms of a trial when extracting data for a review discards it; reviews that may later be used for dose-response or component analyses should record doses and results arm by arm. And predictions for regimens that have never been randomised rest on additivity on the modelled scale, which the data can contradict, as in the ulcerative colitis network, but can rarely confirm; they should be reported with the interaction estimates and not used on their own to guide practice.

### Relation to other work

The model combines the additive component structure of CNMA^2,3^ with the dose-response functions of MBNMA^8,9^, and reduces to either when the other feature is absent. Law and colleagues’ analysis of blood pressure lowering drugs^17^ and pharmacometric model-based meta-analyses of drug combinations^18,19^ rest on the same idea of adding per-drug dose-response functions, but are not formulated as contrast-consistent NMA and have not been evaluated as such. The cdtmbnma package^20^ fits a closely related model, with Emax functions on the original dose scale and dose-dependent interaction surfaces. In the version we examined (0.2.1), random effects are assigned to the non-reference arms of each trial independently, so that the implied heterogeneity structure depends on which arm is coded as the reference and differs from the usual multi-arm model; we are not aware of an evaluation of its statistical properties. Our formulation differs in the symmetric random-effects structure, the standard-dose parameterisation, the nesting of the simpler models and the use of model averaging over forms, and we regard the two as complementary: dose-dependent interaction surfaces^31^ would be a natural extension of equation (2) for networks with factorial dose-ranging trials. Dose-response NMA has also been developed with splines and fractional polynomials^13,14^; flexible functions could replace (3) for components with rich dose data, although additive combination of several flexible functions will rarely be identified in practice. Dose could alternatively be entered as an intervention-level covariate in a component meta-regression^32^; the linear DR-CNMA is of this type.

## Limitations

The simulation study used four components and data-generating mechanisms of our own design, with heterogeneity generated from the same random-effects structure as the fitted models. Fits that did not converge were excluded, which affected the sigmoid models and the averages containing them in up to 9.7% of datasets in the least favourable scenario, and divergent transitions were frequent for the sigmoid models; a more informative prior or a different parameterisation of the Hill coefficient may be needed in routine use. The prior on the Hill coefficient limited the ability of the sigmoid model, and hence of the average, to follow a steep dose-response. We studied constant pairwise interactions only, and when the shape was misspecified the interaction terms absorbed part of the misfit, so that an estimated interaction is evidence against additivity only conditionally on the shape. The model-averaging weights were based on DIC, with its known limitations for hierarchical models; stacking or cross-validation at the level of trials may be preferable but is costly in networks of this size. The standard dose is a convention, and although as a function of the actual dose does not depend on it, the prior for is centred on it, so predictions for components with weak dose information do. We did not model dose-response in time, route or timing of administration other than by defining components, or study-level covariates such as baseline risk, and we used aggregate data. The applications have limitations of their own. None is a complete review: the antiemetic analysis did not update the search of the source review and nine of its 42 trials with pooled dose arms could not be included; the lipid and ulcerative colitis analyses included only trials whose full text could be obtained, about half and two fifths of the reports identified. In the lipid network a measure of dispersion had to be imputed for more than half of the arms. In the ulcerative colitis network definitions of remission differed between trials. The data for the two new networks were extracted in duplicate, with adjudication against the source, and these data and the re-extracted arms of the antiemetic dose-ranging trials were then checked against the original reports by the two authors independently; errors in the data taken unchanged from the source review cannot be excluded. Risk of bias and the certainty of evidence were not assessed, and the clinical estimates should not be used to guide practice. f_c_ κ_c_

## Conclusion

When trials vary both the combination and the dose of drugs, a component model with standardised dose-response functions uses the evidence more efficiently than split-node NMA, dose-ignoring CNMA or dose-response NMA of single agents, and it extends inference to regimens that have not been tested. Its conclusions depend on additivity on the modelled scale and on the shape of the dose-response, which the data in a typical network identify only in part. Averaging over a small set of dose-response forms protects against a wrong shape, and comparison with the split-node model and with models containing interactions shows where additivity fails. These checks, and an explicit statement of how much the data say about each dose-response curve, should accompany any application.

## Data Availability

The source data for this study are openly available and can be located as follows. Code, the three arm-level datasets, the extraction protocols and records, and all simulation outputs are openly available at https://github.com/kjhiuyhiouoi/marui. The arm-level data of the antiemetic review are openly available from Zenodo at https://doi.org/10.5281/zenodo.4066418. No access restrictions apply.

## Acknowledgements

The authors thank Stephanie Weibel and colleagues for making the data of their Cochrane review publicly available.

## Author contributions

Rui Ma: conceptualisation, methodology, formal analysis, data verification, writing, and approval of the final manuscript. Haoling Liu: data verification (independent checking of the extracted data against the original reports), review of the manuscript, and approval of the final manuscript.

## Funding

This research received no specific grant from any funding agency in the public, commercial, or not-for-profit sectors.

## Conflict of interest

The authors declare no conflict of interest.

## Data and code availability

The arm-level data of the antiemetic review are publicly available from Zenodo^29^. The R and Stan code for the models, the simulation study and the applications, together with the three arm-level datasets, the extraction protocols and records for the lipid and ulcerative colitis networks, and all simulation outputs, are publicly available at https://github.com/kjhiuyhiouoi/marui. The Stan program is reproduced in the Supplementary Material.

## Notes

### Competing Interest Statement

The authors have declared no competing interest.

### Author Declarations

The study used ONLY openly available human data from published randomised trials. The antiemetic arm-level data were originally located at Zenodo (https://doi.org/10.5281/zenodo.4066418), published with the Cochrane review by Weibel et al. (Cochrane Database Syst Rev 2020;10:CD012859). The lipid-lowering and ulcerative colitis data were extracted from openly published trial reports identified through PubMed, Embase and Web of Science, and the extracted arm-level datasets are openly available at https://github.com/kjhiuyhiouoi/marui.

