## Supplemental Material for "Dose-response component network meta-analysis: a model for drug combinations given at different doses, with a simulation study and three applications"


#### S1 Simulation study: additional results

All results are based on 1,000 simulated datasets per scenario.

**Table S1.** The dose beyond the studied range (component B at 3 standard doses; the highest randomised dose was 2): bias; root mean squared error (coverage of the 95% credible interval, %). Split-node NMA cannot estimate this target.

| Scenario | Dose-ignoring CNMA | Linear DR-CNMA | Emax DR-CNMA | Sigmoid Emax DR-CNMA | Emax DR-CNMA + interactions | DR-CNMA model average |
|---|---|---|---|---|---|---|
| S1 | 0.26; 0.27 (26) | 1.29; 1.32 (0) | 0.14; 0.23 (95) | 0.10; 0.20 (97) | 0.14; 0.24 (95) | 0.10; 0.24 (97) |
| S2 | 0.26; 0.29 (56) | 1.29; 1.36 (6) | 0.17; 0.27 (97) | 0.11; 0.26 (97) | 0.16; 0.30 (96) | 0.14; 0.37 (98) |
| S3 | 0.26; 0.27 (4) | 1.28; 1.29 (0) | 0.10; 0.17 (96) | 0.07; 0.15 (98) | 0.10; 0.18 (96) | 0.07; 0.16 (97) |
| S4 | 0.25; 0.28 (50) | 1.29; 1.34 (2) | 0.16; 0.26 (96) | 0.11; 0.23 (97) | 0.16; 0.28 (95) | 0.11; 0.29 (99) |
| S5 | 0.39; 0.41 (3) | 0.99; 1.03 (2) | 0.04; 0.19 (99) | 0.01; 0.22 (98) | 0.12; 0.22 (97) | 0.10; 0.28 (97) |
| S6 | 0.19; 0.23 (72) | 1.22; 1.25 (0) | 0.22; 0.27 (89) | 0.14; 0.24 (93) | 0.26; 0.32 (80) | 0.17; 0.29 (93) |
| S7 | 1.89; 1.89 (0) | 0.06; 0.25 (94) | 0.83; 0.88 (32) | 0.50; 0.72 (84) | 0.77; 0.84 (46) | 0.18; 0.48 (97) |
| S8 | 0.01; 0.09 (94) | 1.46; 1.49 (0) | 0.29; 0.33 (52) | 0.25; 0.28 (55) | 0.26; 0.30 (74) | 0.14; 0.20 (90) |
| S9 | 0.30; 0.31 (13) | 1.87; 1.89 (0) | 0.24; 0.28 (99) | 0.17; 0.22 (99) | 0.24; 0.30 (98) | 0.38; 0.63 (99) |
| S10 | 0.25; 0.27 (30) | 1.27; 1.30 (0) | 0.15; 0.24 (95) | 0.12; 0.23 (97) | 0.16; 0.26 (94) | 0.17; 0.31 (96) |
| S11 | 0.26; 0.31 (72) | 1.33; 1.42 (21) | 0.18; 0.31 (97) | 0.12; 0.27 (97) | 0.17; 0.35 (97) | 0.16; 0.41 (99) |

| Scenario | Dose-ignoring CNMA | Linear DR-CNMA | Emax DR-CNMA | Sigmoid Emax DR-CNMA | Emax DR-CNMA + interactions | DR-CNMA model average |
|---|---|---|---|---|---|---|
| S12 | 0.32; 0.35 (35) | 0.97; 1.01 (4) | 0.12; 0.21 (98) | 0.06; 0.22 (99) | 0.27; 0.32 (81) | 0.14; 0.25 (96) |
| S13 | 0.29; 0.29 (0) | 1.21; 1.23 (0) | 0.04; 0.12 (97) | 0.03; 0.11 (98) | 0.04; 0.12 (97) | 0.03; 0.12 (98) |
| S14 | 0.27; 0.28 (29) | 1.16; 1.17 (0) | 0.14; 0.18 (94) | 0.03; 0.10 (97) | 0.18; 0.20 (80) | 0.03; 0.10 (97) |

**Table S2.** Selecting the form of the DR-CNMA by DIC. For each type of target: RMSE (coverage, %) of the DIC-selected model versus the model average over all six forms. The last six columns give the percentage of datasets in which each form was selected.

| Scenario | Single agents, randomised | Combinations, randomised | Interpolated doses | Combinations never randomised | % CNMA | % linear | % Emax | % sigmoid | % Emax + int. | % sigmoid + int. |
|---|---|---|---|---|---|---|---|---|---|---|
| S1 | 0.14 (92) vs 0.13 (97) | 0.20 (91) vs 0.18 (96) | 0.11 (93) vs 0.11 (95) | 0.24 (93) vs 0.23 (96) | 10 | 2 | 43 | 33 | 7 | 6 |
| S2 | 0.22 (92) vs 0.20 (97) | 0.31 (92) vs 0.26 (97) | 0.17 (94) vs 0.15 (96) | 0.37 (92) vs 0.34 (97) | 18 | 7 | 37 | 25 | 6 | 6 |
| S3 | 0.10 (95) vs 0.10 (97) | 0.13 (93) vs 0.12 (96) | 0.08 (93) vs 0.08 (95) | 0.16 (94) vs 0.16 (96) | 2 | 0 | 47 | 36 | 8 | 7 |
| S4 | 0.19 (92) vs 0.18 (98) | 0.25 (93) vs 0.22 (98) | 0.15 (93) vs 0.14 (97) | 0.32 (91) vs 0.30 (97) | 17 | 4 | 34 | 30 | 7 | 8 |
| S5 | 0.15 (91) vs 0.14 (96) | 0.24 (83) vs 0.22 (93) | 0.13 (90) vs 0.12 (95) | 0.27 (89) vs 0.25 (94) | 2 | 6 | 26 | 16 | 26 | 24 |
| S6 | 0.18 (92) vs 0.18 (93) | 0.23 (92) vs 0.22 (95) | 0.14 (94) vs 0.13 (95) | 0.26 (94) vs 0.26 (95) | 0 | 3 | 1 | 79 | 1 | 16 |

| Scenario | Single agents, randomised | Combinations, randomised | Interpolated doses | Combinations never randomised | % CNMA | % linear | % Emax | % sigmoid | % Emax + int. | % sigmoid + int. |
|---|---|---|---|---|---|---|---|---|---|---|
| S7 | 0.17 (93) vs 0.16 (96) | 0.18 (92) vs 0.17 (96) | 0.13 (94) vs 0.13 (95) | 0.26 (93) vs 0.26 (95) | 0 | 76 | 5 | 14 | 2 | 3 |
| S8 | 0.14 (90) vs 0.14 (94) | 0.19 (91) vs 0.17 (95) | 0.11 (91) vs 0.11 (94) | 0.24 (90) vs 0.23 (94) | 67 | 0 | 10 | 14 | 3 | 7 |
| S9 | 0.24 (84) vs 0.18 (97) | 0.19 (91) vs 0.17 (96) | 0.20 (82) vs 0.16 (96) | 0.33 (88) vs 0.26 (97) | 9 | 24 | 31 | 25 | 7 | 4 |
| S10 | 0.15 (92) vs 0.15 (96) | 0.22 (90) vs 0.20 (95) | 0.12 (94) vs 0.11 (96) | 0.24 (93) vs 0.23 (96) | 2 | 5 | 50 | 28 | 9 | 6 |
| S11 | 0.28 (93) vs 0.24 (98) | 0.39 (93) vs 0.32 (98) | 0.22 (94) vs 0.20 (97) | 0.48 (92) vs 0.43 (98) | 21 | 13 | 32 | 21 | 7 | 6 |
| S12 | 0.18 (92) vs 0.18 (94) | 0.27 (84) vs 0.25 (93) | 0.17 (87) vs 0.16 (93) | 0.30 (90) vs 0.29 (94) | 0 | 1 | 0 | 49 | 2 | 47 |
| S13 | 0.07 (96) vs 0.07 (97) | 0.09 (93) vs 0.08 (97) | 0.05 (95) vs 0.05 (97) | 0.11 (95) vs 0.11 (97) | 0 | 0 | 43 | 35 | 11 | 10 |
| S14 | 0.09 (92) vs 0.09 (94) | 0.09 (93) vs 0.09 (96) | 0.10 (84) vs 0.10 (89) | 0.11 (94) vs 0.11 (96) | 0 | 0 | 0 | 76 | 0 | 23 |

**Table S3.** Recovery of the parameters of the Emax DR-CNMA. The true $\kappa$ applies to the scenarios with an Emax truth (S1 to S5 and S9); in S6 to S8 the Emax model is misspecified and $\kappa$ has no true value. Component D was studied at one dose level in all scenarios, and components B and C in S9.

| Scenario | Component | True $E_1$ | Bias | RMSE | Coverage (%) | $\kappa$ in the Emax scenarios | Mean posterior median of $\kappa$ | Coverage (%) | Mean CrI width |
|---|---|---|---|---|---|---|---|---|---|
| S1 | A | -0.7 | -0.03 | 0.09 | 96 | 1.5 | 1.25 | 99 | 5.7 |
| S1 | B | -1.0 | 0.00 | 0.09 | 95 | 0.5 | 0.86 | 98 | 3.7 |
| S1 | C | -0.6 | -0.01 | 0.10 | 96 | 0.8 | 1.01 | 100 | 5.8 |
| S1 | D | -1.2 | -0.02 | 0.18 | 95 | 1.0 | 1.00 | 100 | 6.9 |
| S2 | A | -0.7 | -0.05 | 0.12 | 96 | 1.5 | 1.10 | 100 | 6.0 |
| S2 | B | -1.0 | 0.01 | 0.12 | 97 | 0.5 | 0.92 | 100 | 5.0 |
| S2 | C | -0.6 | 0.00 | 0.16 | 97 | 0.8 | 1.00 | 100 | 6.3 |
| S2 | D | -1.2 | -0.04 | 0.30 | 96 | 1.0 | 1.00 | 100 | 7.0 |
| S3 | A | -0.7 | -0.03 | 0.07 | 95 | 1.5 | 1.36 | 98 | 4.9 |
| S3 | B | -1.0 | -0.00 | 0.06 | 96 | 0.5 | 0.72 | 98 | 2.3 |
| S3 | C | -0.6 | -0.00 | 0.07 | 95 | 0.8 | 1.02 | 100 | 5.0 |
| S3 | D | -1.2 | -0.03 | 0.12 | 95 | 1.0 | 1.00 | 100 | 7.0 |
| S4 | A | -0.7 | -0.05 | 0.12 | 95 | 1.5 | 1.13 | 100 | 5.9 |
| S4 | B | -1.0 | -0.00 | 0.12 | 97 | 0.5 | 0.88 | 100 | 4.5 |
| S4 | C | -0.6 | -0.01 | 0.14 | 96 | 0.8 | 0.99 | 100 | 6.1 |
| S4 | D | -1.2 | -0.03 | 0.26 | 95 | 1.0 | 1.00 | 100 | 6.9 |
| S5 | A | -0.7 | 0.07 | 0.10 | 90 | 1.5 | 1.67 | 100 | 7.9 |
| S5 | B | -1.0 | 0.14 | 0.16 | 69 | 0.5 | 1.18 | 97 | 5.5 |
| S5 | C | -0.6 | 0.01 | 0.10 | 97 | 0.8 | 1.00 | 100 | 5.7 |
| S5 | D | -1.2 | -0.01 | 0.18 | 96 | 1.0 | 1.00 | 100 | 7.0 |
| S6 | A | -0.7 | -0.35 | 0.36 | 2 | 1.5 | 8.09 | 8 | 27.0 |
| S6 | B | -1.0 | 0.07 | 0.12 | 92 | 0.5 | 0.84 | 100 | 4.0 |
| S6 | C | -0.6 | 0.04 | 0.12 | 95 | 0.8 | 1.33 | 100 | 7.5 |
| S6 | D | -1.2 | -0.08 | 0.22 | 95 | 1.0 | 1.00 | 100 | 6.9 |
| S7 | A | -0.7 | -0.12 | 0.14 | 74 | 1.5 | 3.43 | 90 | 13.7 |
| S7 | B | -1.0 | -0.07 | 0.12 | 89 | 0.5 | 3.58 | 28 | 14.2 |
| S7 | C | -0.6 | -0.04 | 0.12 | 93 | 0.8 | 1.77 | 98 | 9.4 |
| S7 | D | -1.2 | -0.06 | 0.21 | 94 | 1.0 | 1.00 | 100 | 6.9 |
| S8 | A | -0.7 | 0.05 | 0.10 | 92 | 1.5 | 0.56 | 86 | 2.7 |
| S8 | B | -1.0 | 0.02 | 0.09 | 94 | 0.5 | 0.56 | 100 | 2.4 |
| S8 | C | -0.6 | -0.01 | 0.11 | 96 | 0.8 | 0.71 | 100 | 4.2 |
| S8 | D | -1.2 | -0.00 | 0.19 | 95 | 1.0 | 1.00 | 100 | 7.0 |
| S9 | A | -0.7 | -0.03 | 0.09 | 96 | 1.5 | 1.31 | 99 | 5.8 |
| S9 | B | -1.0 | -0.01 | 0.09 | 95 | 0.5 | 1.00 | 100 | 6.9 |
| S9 | C | -0.6 | -0.01 | 0.11 | 95 | 0.8 | 1.00 | 100 | 7.0 |
| S9 | D | -1.2 | -0.02 | 0.16 | 96 | 1.0 | 1.00 | 100 | 6.9 |
| S10 | A | -0.7 | -0.09 | 0.12 | 86 | 1.5 | 2.07 | 100 | 8.9 |

| Scenario | Component | True $E_1$ | Bias | RMSE | Coverage (%) | $\kappa$ in the Emax scenarios | Mean posterior median of $\kappa$ | Coverage (%) | Mean CrI width |
|---|---|---|---|---|---|---|---|---|---|
| S10 | B | -1.0 | 0.01 | 0.09 | 96 | 0.5 | 0.88 | 98 | 3.9 |
| S10 | C | -0.6 | 0.01 | 0.10 | 96 | 0.8 | 1.14 | 100 | 6.4 |
| S10 | D | -1.2 | -0.03 | 0.18 | 95 | 1.0 | 1.00 | 100 | 7.0 |
| S11 | A | -0.7 | -0.05 | 0.15 | 96 | 1.5 | 1.05 | 100 | 6.3 |
| S11 | B | -1.0 | 0.01 | 0.16 | 97 | 0.5 | 0.93 | 100 | 5.5 |
| S11 | C | -0.6 | -0.00 | 0.18 | 98 | 0.8 | 0.97 | 100 | 6.4 |
| S11 | D | -1.2 | -0.01 | 0.38 | 97 | 1.0 | 1.00 | 100 | 6.9 |
| S12 | A | -0.7 | -0.28 | 0.29 | 8 | 1.5 | 8.83 | 3 | 29.5 |
| S12 | B | -1.0 | 0.19 | 0.22 | 55 | 0.5 | 1.15 | 99 | 5.9 |
| S12 | C | -0.6 | 0.06 | 0.13 | 95 | 0.8 | 1.30 | 100 | 7.5 |
| S12 | D | -1.2 | -0.07 | 0.22 | 96 | 1.0 | 1.00 | 100 | 6.9 |
| S13 | A | -0.7 | -0.01 | 0.05 | 96 | 1.5 | 1.46 | 96 | 3.8 |
| S13 | B | -1.0 | 0.01 | 0.05 | 95 | 0.5 | 0.64 | 98 | 1.5 |
| S13 | C | -0.6 | 0.01 | 0.05 | 95 | 0.8 | 1.00 | 99 | 4.2 |
| S13 | D | -1.2 | -0.00 | 0.08 | 96 | 1.0 | 1.00 | 100 | 7.0 |
| S14 | A | -0.7 | -0.34 | 0.34 | 0 | 1.5 | 21.99 | 0 | 59.5 |
| S14 | B | -1.0 | 0.09 | 0.11 | 67 | 0.5 | 0.74 | 99 | 2.4 |
| S14 | C | -0.6 | 0.07 | 0.09 | 84 | 0.8 | 1.79 | 98 | 8.6 |
| S14 | D | -1.2 | -0.07 | 0.12 | 93 | 1.0 | 1.00 | 100 | 6.9 |

**Table S4.** Heterogeneity: mean posterior median of $\tau$ (coverage of the 95% credible interval, %).

| Scenario | True $\tau$ | Split-node NMA | Dose-ignoring CNMA | DR-NMA without components | Linear DR-CNMA | Emax DR-CNMA | Sigmoid Emax DR-CNMA | Emax DR-CNMA + interactions | Sigmoid Emax DR-CNMA + interactions |
|---|---|---|---|---|---|---|---|---|---|
| S1 | 0.2 | 0.21 (99) | 0.25 (93) | 0.20 (98) | 0.30 (74) | 0.20 (98) | 0.20 (98) | 0.20 (98) | 0.20 (98) |
| S2 | 0.2 | 0.24 (98) | 0.25 (95) | 0.22 (98) | 0.30 (87) | 0.22 (98) | 0.22 (98) | 0.22 (98) | 0.22 (98) |
| S3 | 0.2 | 0.20 (96) | 0.24 (87) | 0.19 (96) | 0.31 (55) | 0.19 (96) | 0.19 (96) | 0.19 (96) | 0.19 (97) |
| S4 | 0.5 | 0.52 (94) | 0.54 (92) | 0.52 (94) | 0.58 (83) | 0.52 (95) | 0.52 (95) | 0.52 (94) | 0.52 (94) |
| S5 | 0.2 | 0.20 (97) | 0.28 (82) | 0.20 (97) | 0.28 (84) | 0.22 (96) | 0.22 (96) | 0.20 (98) | 0.20 (98) |
| S6 | 0.2 | 0.21 (98) | 0.57 (6) | 0.28 (86) | 0.32 (70) | 0.29 (82) | 0.21 (98) | 0.28 (85) | 0.21 (97) |

| Scenario | True $\tau$ | Split-node NMA | Dose-ignoring CNMA | DR-NMA without components | Linear DR-CNMA | Emax DR-CNMA | Sigmoid Emax DR-CNMA | Emax DR-CNMA + interactions | Sigmoid Emax DR-CNMA + interactions |
|---|---|---|---|---|---|---|---|---|---|
| S7 | 0.2 | 0.21 (97) | 0.46 (22) | 0.24 (95) | 0.20 (97) | 0.23 (94) | 0.20 (97) | 0.23 (95) | 0.21 (97) |
| S8 | 0.2 | 0.20 (97) | 0.20 (98) | 0.21 (97) | 0.40 (34) | 0.21 (97) | 0.21 (97) | 0.21 (97) | 0.21 (97) |
| S9 | 0.2 | 0.20 (98) | 0.23 (94) | 0.20 (98) | 0.22 (95) | 0.20 (98) | 0.20 (98) | 0.20 (98) | 0.20 (97) |
| S10 | 0.2 | 0.21 (98) | 0.29 (80) | 0.21 (98) | 0.28 (82) | 0.21 (98) | 0.20 (98) | 0.21 (98) | 0.21 (98) |
| S11 | 0.2 | 0.29 (98) | 0.27 (96) | 0.26 (98) | 0.32 (90) | 0.24 (98) | 0.24 (98) | 0.25 (97) | 0.25 (98) |
| S12 | 0.2 | 0.21 (98) | 0.63 (2) | 0.28 (85) | 0.35 (58) | 0.36 (59) | 0.23 (94) | 0.29 (82) | 0.21 (98) |
| S13 | 0.2 | 0.20 (94) | 0.25 (54) | 0.20 (94) | 0.33 (3) | 0.20 (95) | 0.20 (94) | 0.20 (95) | 0.20 (94) |
| S14 | 0.2 | 0.20 (95) | 0.64 (0) | 0.27 (40) | 0.34 (1) | 0.30 (7) | 0.20 (95) | 0.28 (24) | 0.20 (95) |

**Table S5.** Model fit, convergence and run time in the simulation study (two chains, 500 warm-up and 1,000 sampling iterations each).

| Scenario | Model | Mean residual deviance | Mean $p_D$ | Mean DIC | % fits excluded ($\widehat{R} > 1.05$) | % fits with any divergent transition | Median minimum ESS | Median run time (s) |
|---|---|---|---|---|---|---|---|---|
| S1 | Split-node NMA | 146.1 | 86.2 | 232.3 | 0.0 | 2 | 272 | 5 |
| S1 | Dose-ignoring CNMA | 147.7 | 81.0 | 228.7 | 0.1 | 0 | 293 | 6 |
| S1 | DR-NMA without components | 146.2 | 82.6 | 228.7 | 0.0 | 2 | 286 | 8 |
| S1 | Linear DR-CNMA | 149.3 | 85.6 | 234.9 | 0.0 | 1 | 327 | 6 |
| S1 | Emax DR-CNMA | 146.4 | 78.0 | 224.4 | 0.0 | 1 | 289 | 8 |
| S1 | Sigmoid Emax DR-CNMA | 157.7 | 88.7 | 246.5 | 0.5 | 26 | 297 | 9 |
| S1 | Emax DR-CNMA + interactions | 146.2 | 80.4 | 226.7 | 0.1 | 1 | 287 | 8 |
| S1 | Sigmoid Emax DR-CNMA + interactions | 146.7 | 80.9 | 227.6 | 0.3 | 31 | 285 | 10 |
| S2 | Split-node NMA | 71.6 | 49.4 | 120.9 | 0.0 | 0 | 312 | 3 |
| S2 | Dose-ignoring CNMA | 72.8 | 42.8 | 115.6 | 0.0 | 0 | 346 | 3 |

| Scenario | Model | Mean residual deviance | Mean $p_D$ | Mean DIC | % fits excluded ($\widehat{R}$ > 1.05) | % fits with any divergent transition | Median minimum ESS | Median run time (s) |
|---|---|---|---|---|---|---|---|---|
| S2 | DR-NMA without components | 71.7 | 45.7 | 117.3 | 0.0 | 0 | 336 | 4 |
| S2 | Linear DR-CNMA | 74.0 | 44.7 | 118.7 | 0.0 | 0 | 343 | 3 |
| S2 | Emax DR-CNMA | 71.8 | 41.8 | 113.7 | 0.0 | 0 | 343 | 4 |
| S2 | Sigmoid Emax DR-CNMA | 71.8 | 42.0 | 113.8 | 0.1 | 26 | 354 | 5 |
| S2 | Emax DR-CNMA + interactions | 71.7 | 44.1 | 115.8 | 0.1 | 0 | 343 | 4 |
| S2 | Sigmoid Emax DR-CNMA + interactions | 71.6 | 44.3 | 115.9 | 0.1 | 27 | 345 | 5 |
| S3 | Split-node NMA | 294.5 | 157.4 | 451.9 | 0.1 | 3 | 230 | 11 |
| S3 | Dose-ignoring CNMA | 296.3 | 156.4 | 452.7 | 0.2 | 1 | 267 | 12 |
| S3 | DR-NMA without components | 294.6 | 154.2 | 448.9 | 0.0 | 4 | 236 | 16 |
| S3 | Linear DR-CNMA | 297.8 | 167.9 | 465.7 | 0.4 | 1 | 389 | 12 |
| S3 | Emax DR-CNMA | 294.8 | 149.4 | 444.2 | 0.1 | 3 | 241 | 16 |
| S3 | Sigmoid Emax DR-CNMA | 294.9 | 149.6 | 444.5 | 0.2 | 29 | 237 | 19 |
| S3 | Emax DR-CNMA + interactions | 294.7 | 152.0 | 446.6 | 0.3 | 3 | 242 | 17 |
| S3 | Sigmoid Emax DR-CNMA + interactions | 294.6 | 152.2 | 446.8 | 0.2 | 33 | 233 | 20 |
| S4 | Split-node NMA | 146.5 | 106.0 | 252.5 | 0.0 | 0 | 518 | 6 |
| S4 | Dose-ignoring CNMA | 146.8 | 102.0 | 248.8 | 0.0 | 0 | 602 | 6 |
| S4 | DR-NMA without components | 146.6 | 103.5 | 250.2 | 0.0 | 0 | 551 | 9 |
| S4 | Linear DR-CNMA | 147.1 | 104.2 | 251.3 | 0.0 | 0 | 612 | 7 |
| S4 | Emax DR-CNMA | 146.8 | 100.8 | 247.7 | 0.0 | 0 | 590 | 8 |
| S4 | Sigmoid Emax DR-CNMA | 146.8 | 100.9 | 247.7 | 0.2 | 35 | 565 | 10 |
| S4 | Emax DR-CNMA + interactions | 146.7 | 102.3 | 249.0 | 0.0 | 0 | 564 | 9 |
| S4 | Sigmoid Emax DR-CNMA + interactions | 146.7 | 102.4 | 249.1 | 0.0 | 37 | 541 | 11 |
| S5 | Split-node NMA | 145.4 | 86.1 | 231.4 | 0.1 | 2 | 279 | 5 |

| Scenario | Model | Mean residual deviance | Mean $p_D$ | Mean DIC | % fits excluded ($\widehat{R}$ > 1.05) | % fits with any divergent transition | Median minimum ESS | Median run time (s) |
| --- | --- | --- | --- | --- | --- | --- | --- | --- |
| S5 | Dose-ignoring CNMA | 148.2 | 84.6 | 232.8 | 0.0 | 1 | 317 | 6 |
| S5 | DR-NMA without components | 145.4 | 82.6 | 228.0 | 0.0 | 1 | 288 | 8 |
| S5 | Linear DR-CNMA | 147.9 | 83.9 | 231.8 | 0.0 | 0 | 307 | 6 |
| S5 | Emax DR-CNMA | 146.9 | 80.0 | 226.9 | 0.0 | 1 | 291 | 8 |
| S5 | Sigmoid Emax DR-CNMA | 146.8 | 80.3 | 227.1 | 0.2 | 33 | 293 | 10 |
| S5 | Emax DR-CNMA + interactions | 145.5 | 80.4 | 225.9 | 0.0 | 1 | 297 | 8 |
| S5 | Sigmoid Emax DR-CNMA + interactions | 145.5 | 80.6 | 226.0 | 0.3 | 29 | 289 | 10 |
| S6 | Split-node NMA | 145.8 | 85.2 | 230.9 | 0.0 | 2 | 268 | 6 |
| S6 | Dose-ignoring CNMA | 152.5 | 101.0 | 253.4 | 0.0 | 0 | 541 | 6 |
| S6 | DR-NMA without components | 148.2 | 86.4 | 234.5 | 0.0 | 1 | 279 | 8 |
| S6 | Linear DR-CNMA | 149.1 | 85.3 | 234.4 | 0.0 | 1 | 329 | 6 |
| S6 | Emax DR-CNMA | 149.8 | 83.5 | 233.2 | 0.0 | 1 | 287 | 8 |
| S6 | Sigmoid Emax DR-CNMA | 146.6 | 78.2 | 224.8 | 3.2 | 36 | 248 | 12 |
| S6 | Emax DR-CNMA + interactions | 148.8 | 85.0 | 233.8 | 0.1 | 1 | 286 | 8 |
| S6 | Sigmoid Emax DR-CNMA + interactions | 146.4 | 80.8 | 227.1 | 2.0 | 40 | 248 | 13 |
| S7 | Split-node NMA | 145.9 | 85.4 | 231.4 | 0.0 | 2 | 271 | 6 |
| S7 | Dose-ignoring CNMA | 150.2 | 95.6 | 245.8 | 0.0 | 0 | 509 | 6 |
| S7 | DR-NMA without components | 147.2 | 84.0 | 231.3 | 0.0 | 1 | 274 | 8 |
| S7 | Linear DR-CNMA | 146.4 | 76.6 | 223.0 | 0.0 | 2 | 286 | 6 |
| S7 | Emax DR-CNMA | 147.9 | 79.7 | 227.6 | 0.0 | 1 | 268 | 8 |
| S7 | Sigmoid Emax DR-CNMA | 146.4 | 78.6 | 225.0 | 0.4 | 16 | 276 | 10 |
| S7 | Emax DR-CNMA + interactions | 147.5 | 82.1 | 229.6 | 0.0 | 1 | 275 | 8 |

| Scenario | Model | Mean residual deviance | Mean $p_D$ | Mean DIC | % fits excluded ($\widehat{R}$ > 1.05) | % fits with any divergent transition | Median minimum ESS | Median run time (s) |
|---|---|---|---|---|---|---|---|---|
| S7 | Sigmoid Emax DR-CNMA + interactions | 146.3 | 81.2 | 227.5 | 0.4 | 20 | 263 | 11 |
| S8 | Split-node NMA | 145.9 | 86.1 | 232.0 | 0.0 | 2 | 271 | 5 |
| S8 | Dose-ignoring CNMA | 146.7 | 77.4 | 224.1 | 0.0 | 1 | 288 | 6 |
| S8 | DR-NMA without components | 146.5 | 83.6 | 230.2 | 0.0 | 1 | 280 | 8 |
| S8 | Linear DR-CNMA | 149.3 | 93.7 | 243.0 | 0.0 | 0 | 478 | 6 |
| S8 | Emax DR-CNMA | 147.1 | 79.2 | 226.3 | 0.0 | 1 | 285 | 8 |
| S8 | Sigmoid Emax DR-CNMA | 146.9 | 78.6 | 225.5 | 0.0 | 24 | 293 | 9 |
| S8 | Emax DR-CNMA + interactions | 146.8 | 81.5 | 228.3 | 0.0 | 1 | 286 | 8 |
| S8 | Sigmoid Emax DR-CNMA + interactions | 146.6 | 81.0 | 227.6 | 0.0 | 24 | 292 | 10 |
| S9 | Split-node NMA | 146.4 | 83.4 | 229.8 | 0.0 | 1 | 273 | 5 |
| S9 | Dose-ignoring CNMA | 147.7 | 79.7 | 227.4 | 0.0 | 1 | 289 | 5 |
| S9 | DR-NMA without components | 146.4 | 82.1 | 228.5 | 0.0 | 2 | 283 | 8 |
| S9 | Linear DR-CNMA | 147.5 | 79.0 | 226.5 | 0.0 | 1 | 285 | 6 |
| S9 | Emax DR-CNMA | 146.6 | 77.4 | 224.1 | 0.0 | 1 | 289 | 7 |
| S9 | Sigmoid Emax DR-CNMA | 146.7 | 77.6 | 224.4 | 0.1 | 50 | 288 | 9 |
| S9 | Emax DR-CNMA + interactions | 146.5 | 80.0 | 226.5 | 0.0 | 1 | 282 | 8 |
| S9 | Sigmoid Emax DR-CNMA + interactions | 147.2 | 80.6 | 227.9 | 0.4 | 50 | 276 | 10 |
| S10 | Split-node NMA | 145.9 | 86.1 | 232.0 | 0.0 | 1 | 273 | 5 |
| S10 | Dose-ignoring CNMA | 148.5 | 84.4 | 233.0 | 0.0 | 0 | 320 | 5 |
| S10 | DR-NMA without components | 146.1 | 82.9 | 229.0 | 0.0 | 1 | 280 | 7 |
| S10 | Linear DR-CNMA | 148.7 | 83.8 | 232.5 | 0.1 | 1 | 304 | 5 |
| S10 | Emax DR-CNMA | 146.5 | 78.3 | 224.8 | 0.1 | 1 | 285 | 7 |
| S10 | Sigmoid Emax DR-CNMA | 148.4 | 79.7 | 228.1 | 0.4 | 36 | 283 | 9 |

| Scenario | Model | Mean residual deviance | Mean $p_D$ | Mean DIC | % fits excluded ($\widehat{R}$ > 1.05) | % fits with any divergent transition | Median minimum ESS | Median run time (s) |
|---|---|---|---|---|---|---|---|---|
| S10 | Emax DR-CNMA + interactions | 146.3 | 80.8 | 227.1 | 0.1 | 1 | 285 | 8 |
| S10 | Sigmoid Emax DR-CNMA + interactions | 146.2 | 81.1 | 227.3 | 0.1 | 37 | 274 | 10 |
| S11 | Split-node NMA | 47.2 | 36.2 | 83.4 | 0.0 | 0 | 303 | 2 |
| S11 | Dose-ignoring CNMA | 48.0 | 30.1 | 78.1 | 0.0 | 0 | 381 | 2 |
| S11 | DR-NMA without components | 47.2 | 32.8 | 80.0 | 0.0 | 0 | 351 | 3 |
| S11 | Linear DR-CNMA | 48.9 | 31.2 | 80.1 | 0.1 | 0 | 374 | 2 |
| S11 | Emax DR-CNMA | 47.3 | 29.6 | 76.9 | 0.0 | 0 | 379 | 3 |
| S11 | Sigmoid Emax DR-CNMA | 47.3 | 29.7 | 77.0 | 0.1 | 26 | 391 | 3 |
| S11 | Emax DR-CNMA + interactions | 47.2 | 31.7 | 78.9 | 0.0 | 0 | 383 | 3 |
| S11 | Sigmoid Emax DR-CNMA + interactions | 47.2 | 31.8 | 79.0 | 0.1 | 28 | 378 | 4 |
| S12 | Split-node NMA | 146.4 | 85.6 | 232.0 | 0.0 | 1 | 271 | 5 |
| S12 | Dose-ignoring CNMA | 152.4 | 105.4 | 257.9 | 0.0 | 0 | 559 | 6 |
| S12 | DR-NMA without components | 148.7 | 87.3 | 235.9 | 0.0 | 1 | 284 | 7 |
| S12 | Linear DR-CNMA | 150.0 | 88.3 | 238.3 | 0.0 | 0 | 380 | 5 |
| S12 | Emax DR-CNMA | 151.2 | 89.1 | 240.3 | 0.1 | 1 | 355 | 7 |
| S12 | Sigmoid Emax DR-CNMA | 148.0 | 80.6 | 228.6 | 4.8 | 32 | 248 | 12 |
| S12 | Emax DR-CNMA + interactions | 149.2 | 86.0 | 235.2 | 0.0 | 0 | 296 | 8 |
| S12 | Sigmoid Emax DR-CNMA + interactions | 146.9 | 81.2 | 228.2 | 2.7 | 42 | 244 | 12 |
| S13 | Split-node NMA | 143.2 | 111.6 | 254.7 | 0.0 | 0 | 583 | 3 |
| S13 | Dose-ignoring CNMA | 142.9 | 115.4 | 258.3 | 0.0 | 0 | 660 | 4 |
| S13 | DR-NMA without components | 143.2 | 110.3 | 253.5 | 0.0 | 0 | 587 | 6 |
| S13 | Linear DR-CNMA | 142.9 | 123.4 | 266.3 | 0.0 | 0 | 715 | 4 |
| S13 | Emax DR-CNMA | 143.2 | 107.9 | 251.1 | 0.0 | 0 | 629 | 6 |

| Scenario | Model | Mean residual deviance | Mean $p_D$ | Mean DIC | % fits excluded ($\widehat{R} >$ 1.05) | % fits with any divergent transition | Median minimum ESS | Median run time (s) |
|---|---|---|---|---|---|---|---|---|
| S13 | Sigmoid Emax DR-CNMA | 143.1 | 108.0 | 251.2 | 0.7 | 78 | 601 | 9 |
| S13 | Emax DR-CNMA + interactions | 143.2 | 109.1 | 252.3 | 0.0 | 0 | 601 | 7 |
| S13 | Sigmoid Emax DR-CNMA + interactions | 143.2 | 109.2 | 252.4 | 1.1 | 74 | 583 | 11 |
| S14 | Split-node NMA | 143.3 | 112.0 | 255.3 | 0.0 | 0 | 585 | 3 |
| S14 | Dose-ignoring CNMA | 143.0 | 136.4 | 279.4 | 0.0 | 0 | 755 | 6 |
| S14 | DR-NMA without components | 143.0 | 119.5 | 262.6 | 0.0 | 0 | 617 | 7 |
| S14 | Linear DR-CNMA | 143.0 | 124.4 | 267.3 | 0.0 | 0 | 730 | 4 |
| S14 | Emax DR-CNMA | 143.0 | 121.6 | 264.6 | 0.0 | 0 | 672 | 7 |
| S14 | Sigmoid Emax DR-CNMA | 143.2 | 108.6 | 251.8 | 5.1 | 100 | 544 | 26 |
| S14 | Emax DR-CNMA + interactions | 143.0 | 120.2 | 263.2 | 0.0 | 0 | 665 | 8 |
| S14 | Sigmoid Emax DR-CNMA + interactions | 143.3 | 110.0 | 253.2 | 5.5 | 100 | 542 | 28 |

**Table S6.** Percentage of datasets in which each of the eight models had the lowest DIC (converged fits only).

| Scenario | Split-node NMA | Dose-ignoring CNMA | DR-NMA without components | Linear DR-CNMA | Emax DR-CNMA | Sigmoid Emax DR-CNMA | Emax DR-CNMA + interactions | Sigmoid Emax DR-CNMA + interactions | Mean DIC difference, Emax DR-CNMA minus split-node NMA |
|---|---|---|---|---|---|---|---|---|---|
| S1 | 1 | 10 | 4 | 1 | 41 | 31 | 6 | 5 | -7.9 |
| S2 | 1 | 17 | 4 | 7 | 35 | 24 | 5 | 6 | -7.3 |
| S3 | 1 | 2 | 4 | 0 | 46 | 34 | 7 | 6 | -7.7 |
| S4 | 1 | 16 | 4 | 4 | 32 | 28 | 7 | 7 | -4.9 |
| S5 | 2 | 2 | 8 | 6 | 24 | 15 | 22 | 21 | -4.6 |
| S6 | 6 | 0 | 1 | 2 | 1 | 75 | 1 | 14 | 2.3 |
| S7 | 2 | 0 | 1 | 75 | 4 | 14 | 2 | 3 | -3.8 |
| S8 | 2 | 64 | 4 | 0 | 8 | 14 | 2 | 6 | -5.7 |
| S9 | 1 | 9 | 4 | 23 | 30 | 24 | 6 | 3 | -5.7 |

| Scenario | Split-node NMA | Dose-ignoring CNMA | DR-NMA without components | Linear DR-CNMA | Emax DR-CNMA | Sigmoid Emax DR-CNMA | Emax DR-CNMA + interactions | Sigmoid Emax DR-CNMA + interactions | Mean DIC difference, Emax DR-CNMA minus split-node NMA |
|---|---|---|---|---|---|---|---|---|---|
| S10 | 1 | 2 | 5 | 5 | 48 | 27 | 8 | 5 | -7.2 |
| S11 | 1 | 21 | 4 | 12 | 30 | 21 | 5 | 5 | -6.4 |
| S12 | 8 | 0 | 2 | 1 | 0 | 46 | 2 | 41 | 8.4 |
| S13 | 2 | 0 | 4 | 0 | 42 | 33 | 10 | 9 | -3.6 |
| S14 | 6 | 0 | 0 | 0 | 0 | 73 | 0 | 21 | 9.4 |

**Table S7.** Recovery of the interaction $\gamma_{AB}$ by the Emax DR-CNMA with interactions.

| Scenario | True $\gamma_{AB}$ | Bias | Coverage (%) | Mean CrI width | % CrI excluding 0 |
|---|---|---|---|---|---|
| S1 | 0 | -0.02 | 95 | 0.82 | 5 |
| S2 | 0 | -0.04 | 96 | 1.24 | 4 |
| S3 | 0 | -0.01 | 95 | 0.57 | 5 |
| S4 | 0 | -0.02 | 95 | 1.07 | 5 |
| S5 | 0.4 | -0.02 | 96 | 0.78 | 50 |
| S6 | 0 | 0.24 | 81 | 0.91 | 19 |
| S7 | 0 | 0.19 | 88 | 0.85 | 12 |
| S8 | 0 | -0.14 | 90 | 0.81 | 10 |
| S9 | 0 | 0.01 | 94 | 0.79 | 6 |
| S10 | 0 | 0.03 | 95 | 0.84 | 5 |
| S11 | 0 | -0.05 | 97 | 1.68 | 3 |
| S12 | 0.4 | 0.26 | 77 | 0.86 | 85 |
| S13 | 0 | -0.00 | 95 | 0.39 | 5 |
| S14 | 0 | 0.23 | 45 | 0.45 | 55 |

**Table S8.** Mean absolute bias / mean width of the 95% credible interval, by scenario, model and type of target.

*A. Single agents at randomised doses (7 targets)*

| Scenario | Split-node NMA | Dose-ignoring CNMA | DR-NMA without components | Linear DR-CNMA | Emax DR-CNMA | Sigmoid Emax DR-CNMA | Emax DR-CNMA + interactions | DR-CNMA model average |
|---|---|---|---|---|---|---|---|---|
| S1 Base case | 0.03 / 0.86 | 0.13 / 0.44 | 0.02 / 0.59 | 0.21 / 0.51 | 0.03 / 0.50 | 0.03 / 0.52 | 0.03 / 0.56 | 0.02 / 0.56 |

| Scenario | Split-node NMA | Dose-ignoring CNMA | DR-NMA without components | Linear DR-CNMA | Emax DR-CNMA | Sigmoid Emax DR-CNMA | Emax DR-CNMA + interactions | DR-CNMA model average |
|---|---|---|---|---|---|---|---|---|
| S2 Few trials | 0.05 / 1.41 | 0.13 / 0.67 | 0.03 / 0.88 | 0.21 / 0.76 | 0.03 / 0.72 | 0.03 / 0.76 | 0.03 / 0.82 | 0.03 / 0.82 |
| S3 Many trials | 0.02 / 0.55 | 0.13 / 0.30 | 0.02 / 0.42 | 0.21 / 0.35 | 0.02 / 0.37 | 0.02 / 0.37 | 0.02 / 0.40 | 0.02 / 0.39 |
| S4 High heterogeneity | 0.04 / 1.17 | 0.13 / 0.59 | 0.03 / 0.79 | 0.21 / 0.66 | 0.03 / 0.65 | 0.03 / 0.68 | 0.03 / 0.74 | 0.03 / 0.76 |
| S5 A-B antagonism | 0.02 / 0.84 | 0.16 / 0.45 | 0.02 / 0.58 | 0.18 / 0.48 | 0.05 / 0.50 | 0.05 / 0.53 | 0.02 / 0.55 | 0.03 / 0.58 |
| S6 Sigmoid truth | 0.03 / 0.89 | 0.36 / 0.63 | 0.15 / 0.65 | 0.21 / 0.55 | 0.16 / 0.56 | 0.05 / 0.62 | 0.15 / 0.62 | 0.06 / 0.66 |
| S7 Linear truth | 0.03 / 0.94 | 0.39 / 0.56 | 0.14 / 0.65 | 0.02 / 0.49 | 0.14 / 0.55 | 0.05 / 0.66 | 0.14 / 0.62 | 0.03 / 0.62 |
| S8 No dose-response | 0.02 / 0.84 | 0.01 / 0.42 | 0.10 / 0.58 | 0.31 / 0.54 | 0.10 / 0.48 | 0.08 / 0.48 | 0.10 / 0.54 | 0.05 / 0.51 |
| S9 Dose-poor network | 0.02 / 0.61 | 0.13 / 0.43 | 0.03 / 0.66 | 0.26 / 0.52 | 0.04 / 0.55 | 0.03 / 0.77 | 0.04 / 0.63 | 0.05 / 0.71 |
| S10 Mildly sigmoid truth | 0.02 / 0.86 | 0.18 / 0.47 | 0.05 / 0.59 | 0.17 / 0.50 | 0.05 / 0.51 | 0.04 / 0.55 | 0.05 / 0.57 | 0.04 / 0.58 |
| S11 Very few trials | 0.06 / 2.02 | 0.13 / 0.88 | 0.04 / 1.16 | 0.21 / 1.00 | 0.03 / 0.94 | 0.02 / 0.99 | 0.03 / 1.09 | 0.02 / 1.06 |

| Scenario | Split-node NMA | Dose-ignoring CNMA | DR-NMA without components | Linear DR-CNMA | Emax DR-CNMA | Sigmoid Emax DR-CNMA | Emax DR-CNMA + interactions | DR-CNMA model average |
|---|---|---|---|---|---|---|---|---|
| S12 Sigmoid truth and A-B antagonism | 0.03 / 0.88 | 0.40 / 0.66 | 0.15 / 0.65 | 0.20 / 0.55 | 0.18 / 0.58 | 0.05 / 0.63 | 0.15 / 0.62 | 0.05 / 0.68 |
| S13 Continuous outcome | 0.00 / 0.42 | 0.13 / 0.23 | 0.01 / 0.33 | 0.21 / 0.31 | 0.01 / 0.27 | 0.01 / 0.28 | 0.01 / 0.31 | 0.01 / 0.31 |
| S14 Continuous outcome, sigmoid truth | 0.00 / 0.42 | 0.39 / 0.50 | 0.12 / 0.37 | 0.19 / 0.31 | 0.13 / 0.32 | 0.02 / 0.31 | 0.12 / 0.35 | 0.02 / 0.33 |

*B. Randomised combinations (3 targets)*

| Scenario | Split-node NMA | Dose-ignoring CNMA | DR-NMA without components | Linear DR-CNMA | Emax DR-CNMA | Sigmoid Emax DR-CNMA | Emax DR-CNMA + interactions | DR-CNMA model average |
|---|---|---|---|---|---|---|---|---|
| S1 Base case | 0.13 / 1.53 | 0.15 / 0.57 | 0.02 / 1.31 | 0.19 / 0.55 | 0.03 / 0.58 | 0.04 / 0.59 | 0.05 / 0.90 | 0.04 / 0.75 |
| S2 Few trials | 0.32 / 2.78 | 0.15 / 0.85 | 0.05 / 1.90 | 0.19 / 0.81 | 0.03 / 0.84 | 0.04 / 0.86 | 0.08 / 1.41 | 0.04 / 1.12 |
| S3 Many trials | 0.06 / 0.91 | 0.14 / 0.39 | 0.02 / 0.87 | 0.20 / 0.38 | 0.03 / 0.41 | 0.03 / 0.41 | 0.04 / 0.61 | 0.03 / 0.51 |
| S4 High heterogeneity | 0.15 / 1.88 | 0.15 / 0.76 | 0.04 / 1.62 | 0.19 / 0.72 | 0.05 / 0.77 | 0.05 / 0.78 | 0.08 / 1.15 | 0.05 / 1.00 |
| S5 A-B antagonism | 0.08 / 1.32 | 0.19 / 0.57 | 0.01 / 1.19 | 0.10 / 0.52 | 0.18 / 0.56 | 0.18 / 0.58 | 0.04 / 0.83 | 0.09 / 0.79 |

| Scenario | Split-node NMA | Dose-ignoring CNMA | DR-NMA without components | Linear DR-CNMA | Emax DR-CNMA | Sigmoid Emax DR-CNMA | Emax DR-CNMA + interactions | DR-CNMA model average |
|---|---|---|---|---|---|---|---|---|
| S6 Sigmoid truth | 0.29 / 2.27 | 0.61 / 0.81 | 0.04 / 1.61 | 0.15 / 0.61 | 0.29 / 0.66 | 0.05 / 0.70 | 0.22 / 1.01 | 0.07 / 0.88 |
| S7 Linear truth | 0.18 / 1.72 | 0.34 / 0.72 | 0.02 / 1.43 | 0.04 / 0.53 | 0.15 / 0.60 | 0.07 / 0.65 | 0.08 / 0.95 | 0.05 / 0.71 |
| S8 No dose-response | 0.12 / 1.51 | 0.03 / 0.54 | 0.02 / 1.30 | 0.31 / 0.59 | 0.07 / 0.56 | 0.05 / 0.55 | 0.10 / 0.89 | 0.03 / 0.69 |
| S9 Dose-poor network | 0.12 / 1.42 | 0.14 / 0.55 | 0.02 / 1.22 | 0.10 / 0.55 | 0.04 / 0.57 | 0.04 / 0.58 | 0.05 / 0.84 | 0.03 / 0.70 |
| S10 Mildly sigmoid truth | 0.15 / 1.67 | 0.23 / 0.60 | 0.03 / 1.37 | 0.16 / 0.55 | 0.07 / 0.59 | 0.06 / 0.62 | 0.07 / 0.93 | 0.06 / 0.78 |
| S11 Very few trials | 0.40 / 3.69 | 0.15 / 1.12 | 0.09 / 2.28 | 0.19 / 1.07 | 0.03 / 1.10 | 0.04 / 1.12 | 0.11 / 1.90 | 0.05 / 1.49 |
| S12 Sigmoid truth and A-B antagonism | 0.16 / 1.73 | 0.65 / 0.83 | 0.02 / 1.44 | 0.25 / 0.60 | 0.37 / 0.67 | 0.21 / 0.68 | 0.20 / 0.94 | 0.10 / 0.93 |
| S13 Continuous outcome | 0.01 / 0.52 | 0.12 / 0.30 | 0.02 / 0.51 | 0.22 / 0.33 | 0.01 / 0.29 | 0.01 / 0.29 | 0.01 / 0.39 | 0.01 / 0.36 |
| S14 Continuous outcome, sigmoid truth | 0.01 / 0.52 | 0.57 / 0.63 | 0.01 / 0.61 | 0.14 / 0.34 | 0.23 / 0.34 | 0.01 / 0.30 | 0.17 / 0.46 | 0.01 / 0.37 |

*C. Single agents at non-randomised doses within the studied range (2 targets)*

| Scenario | Split-node NMA | Dose-ignoring CNMA | DR-NMA without components | Linear DR-CNMA | Emax DR-CNMA | Sigmoid Emax DR-CNMA | Emax DR-CNMA + interactions | DR-CNMA model average |
|---|---|---|---|---|---|---|---|---|
| S1 Base case | – | 0.07 / 0.37 | 0.02 / 0.49 | 0.09 / 0.43 | 0.03 / 0.40 | 0.02 / 0.41 | 0.03 / 0.47 | 0.02 / 0.44 |
| S2 Few trials | – | 0.06 / 0.55 | 0.01 / 0.74 | 0.08 / 0.64 | 0.04 / 0.59 | 0.03 / 0.60 | 0.03 / 0.71 | 0.02 / 0.65 |
| S3 Many trials | – | 0.07 / 0.26 | 0.02 / 0.33 | 0.08 / 0.30 | 0.02 / 0.28 | 0.02 / 0.28 | 0.02 / 0.32 | 0.02 / 0.31 |
| S4 High heterogeneity | – | 0.06 / 0.50 | 0.02 / 0.67 | 0.09 / 0.57 | 0.04 / 0.54 | 0.03 / 0.54 | 0.04 / 0.64 | 0.03 / 0.61 |
| S5 A-B antagonism | – | 0.20 / 0.38 | 0.01 / 0.48 | 0.06 / 0.41 | 0.09 / 0.40 | 0.09 / 0.41 | 0.02 / 0.46 | 0.03 / 0.48 |
| S6 Sigmoid truth | – | 0.20 / 0.53 | 0.03 / 0.56 | 0.05 / 0.48 | 0.03 / 0.47 | 0.06 / 0.49 | 0.06 / 0.54 | 0.05 / 0.53 |
| S7 Linear truth | – | 0.24 / 0.47 | 0.05 / 0.55 | 0.02 / 0.43 | 0.05 / 0.45 | 0.03 / 0.50 | 0.05 / 0.53 | 0.03 / 0.49 |
| S8 No dose-response | – | 0.01 / 0.35 | 0.04 / 0.48 | 0.12 / 0.46 | 0.08 / 0.39 | 0.07 / 0.38 | 0.04 / 0.46 | 0.04 / 0.41 |
| S9 Dose-poor network | – | 0.08 / 0.36 | 0.05 / 0.58 | 0.25 / 0.45 | 0.05 / 0.47 | 0.04 / 0.67 | 0.06 / 0.56 | 0.06 / 0.62 |
| S10 Mildly sigmoid truth | – | 0.10 / 0.39 | 0.01 / 0.50 | 0.07 / 0.43 | 0.02 / 0.41 | 0.01 / 0.42 | 0.03 / 0.48 | 0.02 / 0.45 |
| S11 Very few trials | – | 0.06 / 0.73 | 0.01 / 1.01 | 0.09 / 0.84 | 0.04 / 0.78 | 0.03 / 0.80 | 0.04 / 0.95 | 0.03 / 0.87 |

| Scenario | Split-node NMA | Dose-ignoring CNMA | DR-NMA without components | Linear DR-CNMA | Emax DR-CNMA | Sigmoid Emax DR-CNMA | Emax DR-CNMA + interactions | DR-CNMA model average |
|---|---|---|---|---|---|---|---|---|
| S12 Sigmoid truth and A-B antagonism | – | 0.33 / 0.55 | 0.04 / 0.55 | 0.08 / 0.48 | 0.13 / 0.48 | 0.13 / 0.51 | 0.07 / 0.54 | 0.06 / 0.58 |
| S13 Continuous outcome | – | 0.09 / 0.20 | 0.00 / 0.25 | 0.07 / 0.26 | 0.00 / 0.20 | 0.00 / 0.20 | 0.00 / 0.24 | 0.00 / 0.23 |
| S14 Continuous outcome, sigmoid truth | – | 0.22 / 0.42 | 0.03 / 0.29 | 0.03 / 0.27 | 0.02 / 0.25 | 0.06 / 0.26 | 0.06 / 0.28 | 0.06 / 0.29 |

*D. Combinations never randomised (4 targets)*

| Scenario | Split-node NMA | Dose-ignoring CNMA | DR-NMA without components | Linear DR-CNMA | Emax DR-CNMA | Sigmoid Emax DR-CNMA | Emax DR-CNMA + interactions | DR-CNMA model average |
|---|---|---|---|---|---|---|---|---|
| S1 Base case | – | 0.17 / 0.81 | – | 0.30 / 0.90 | 0.05 / 0.86 | 0.05 / 0.86 | 0.06 / 0.95 | 0.05 / 0.94 |
| S2 Few trials | – | 0.17 / 1.24 | – | 0.30 / 1.36 | 0.06 / 1.29 | 0.06 / 1.31 | 0.07 / 1.45 | 0.06 / 1.42 |
| S3 Many trials | – | 0.17 / 0.55 | – | 0.31 / 0.61 | 0.05 / 0.59 | 0.04 / 0.60 | 0.05 / 0.66 | 0.05 / 0.64 |
| S4 High heterogeneity | – | 0.18 / 1.07 | – | 0.31 / 1.17 | 0.07 / 1.13 | 0.06 / 1.14 | 0.07 / 1.25 | 0.06 / 1.28 |
| S5 A-B antagonism | – | 0.15 / 0.82 | – | 0.29 / 0.85 | 0.15 / 0.85 | 0.15 / 0.87 | 0.04 / 0.92 | 0.08 / 0.96 |

| Scenario | Split-node NMA | Dose-ignoring CNMA | DR-NMA without components | Linear DR-CNMA | Emax DR-CNMA | Sigmoid Emax DR-CNMA | Emax DR-CNMA + interactions | DR-CNMA model average |
| --- | --- | --- | --- | --- | --- | --- | --- | --- |
| S6 Sigmoid truth | – | 0.46 / 1.15 | – | 0.17 / 0.98 | 0.15 / 0.98 | 0.06 / 0.98 | 0.17 / 1.08 | 0.06 / 1.04 |
| S7 Linear truth | – | 0.52 / 1.02 | – | 0.05 / 0.87 | 0.21 / 0.94 | 0.08 / 1.01 | 0.24 / 1.03 | 0.06 / 1.01 |
| S8 No dose-response | – | 0.03 / 0.76 | – | 0.43 / 0.96 | 0.10 / 0.83 | 0.08 / 0.81 | 0.11 / 0.92 | 0.05 / 0.87 |
| S9 Dose-poor network | – | 0.15 / 0.76 | – | 0.30 / 0.85 | 0.07 / 0.88 | 0.06 / 1.10 | 0.08 / 0.96 | 0.09 / 1.07 |
| S10 Mildly sigmoid truth | – | 0.22 / 0.85 | – | 0.27 / 0.89 | 0.04 / 0.87 | 0.04 / 0.89 | 0.05 / 0.97 | 0.04 / 0.96 |
| S11 Very few trials | – | 0.16 / 1.65 | – | 0.32 / 1.81 | 0.05 / 1.70 | 0.04 / 1.75 | 0.07 / 1.95 | 0.04 / 1.89 |
| S12 Sigmoid truth and A-B antagonism | – | 0.44 / 1.20 | – | 0.28 / 0.99 | 0.18 / 1.02 | 0.18 / 0.99 | 0.17 / 1.06 | 0.09 / 1.08 |
| S13 Continuous outcome | – | 0.15 / 0.42 | – | 0.34 / 0.53 | 0.01 / 0.42 | 0.01 / 0.42 | 0.01 / 0.47 | 0.01 / 0.46 |
| S14 Continuous outcome, sigmoid truth | – | 0.46 / 0.89 | – | 0.18 / 0.54 | 0.12 / 0.53 | 0.01 / 0.43 | 0.14 / 0.55 | 0.01 / 0.46 |

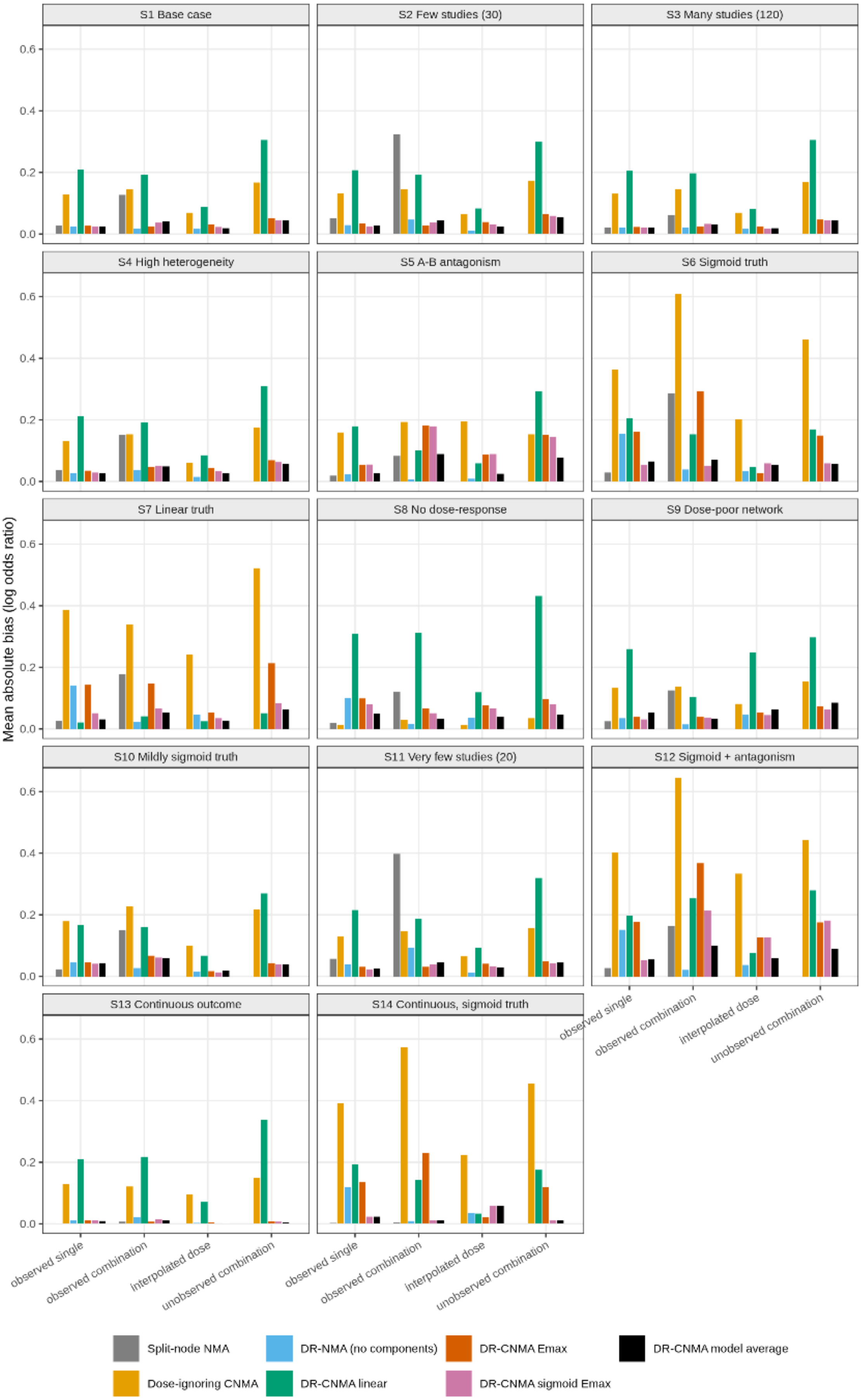

Mean absolute bias (log odds ratio)
S1 Base case
S2 Few studies (30)
S3 Many studies (120)
S4 High heterogeneity
S5 A-B antagonism
S6 Sigmoid truth
S7 Linear truth
S8 No dose-response
S9 Dose-poor network
S10 Mildly sigmoid truth
S11 Very few studies (20)
S12 Sigmoid + antagonism
S13 Continuous outcome
S14 Continuous, sigmoid truth
0.6
0.4
0.2
0.0
observed single
observed combination
interpolated dose
unobserved combination
Split-node NMA
Dose-ignoring CNMA
DR-NMA (no components)
DR-CNMA linear
DR-CNMA Emax
DR-CNMA sigmoid Emax
DR-CNMA model average

*Figure S1. Simulation study: mean absolute bias of the log odds ratio against placebo by scenario, model and type of target regimen.*

**Table S16.** Model averaging: mean weights of the forms in the average over the additive forms and in the average over all forms, the mean posterior median of the Hill coefficient of the sigmoid Emax DR-CNMA (true value 1 in the Emax scenarios, 1.5 in S10 and 3 in S6, S12 and S14), and the percentage of fits excluded for non-convergence.

| Scenario | Additive: dose-ignoring | linear | Emax | sigmoid | All: dose-ignoring | linear | Emax | sigmoid | Emax + int. | sigmoid + int. | Mean posterior median of the Hill coefficient | % sigmoid fits excluded | % all-forms averages excluded |
|---|---|---|---|---|---|---|---|---|---|---|---|---|---|
| S1 | 0.14 | 0.03 | 0.44 | 0.40 | 0.11 | 0.02 | 0.33 | 0.30 | 0.12 | 0.12 | 0.90 | 0.5 | 0.4 |
| S2 | 0.21 | 0.11 | 0.35 | 0.33 | 0.17 | 0.08 | 0.27 | 0.26 | 0.11 | 0.11 | 0.91 | 0.1 | 0.3 |
| S3 | 0.05 | 0.00 | 0.51 | 0.44 | 0.04 | 0.00 | 0.37 | 0.32 | 0.14 | 0.13 | 0.88 | 0.2 | 0.9 |
| S4 | 0.23 | 0.11 | 0.34 | 0.32 | 0.17 | 0.08 | 0.25 | 0.24 | 0.13 | 0.13 | 0.90 | 0.2 | 0.2 |
| S5 | 0.08 | 0.14 | 0.42 | 0.36 | 0.04 | 0.07 | 0.21 | 0.18 | 0.26 | 0.24 | 1.02 | 0.2 | 0.5 |
| S6 | 0.00 | 0.06 | 0.07 | 0.87 | 0.00 | 0.05 | 0.05 | 0.63 | 0.04 | 0.24 | 1.83 | 3.2 | 5.2 |
| S7 | 0.00 | 0.63 | 0.11 | 0.26 | 0.00 | 0.56 | 0.09 | 0.22 | 0.05 | 0.09 | 1.47 | 0.4 | 0.8 |
| S8 | 0.54 | 0.00 | 0.20 | 0.26 | 0.45 | 0.00 | 0.16 | 0.21 | 0.08 | 0.10 | 0.67 | 0.0 | 0.0 |
| S9 | 0.14 | 0.22 | 0.33 | 0.31 | 0.11 | 0.18 | 0.26 | 0.25 | 0.10 | 0.09 | 0.98 | 0.1 | 0.3 |
| S10 | 0.05 | 0.08 | 0.47 | 0.41 | 0.03 | 0.06 | 0.35 | 0.30 | 0.13 | 0.12 | 1.06 | 0.4 | 0.6 |
| S11 | 0.24 | 0.15 | 0.32 | 0.30 | 0.19 | 0.11 | 0.25 | 0.23 | 0.11 | 0.11 | 0.91 | 0.1 | 0.3 |
| S12 | 0.00 | 0.07 | 0.02 | 0.91 | 0.00 | 0.03 | 0.01 | 0.45 | 0.06 | 0.45 | 2.05 | 4.8 | 7.4 |
| S13 | 0.04 | 0.00 | 0.49 | 0.47 | 0.03 | 0.00 | 0.32 | 0.30 | 0.18 | 0.17 | 0.88 | 0.7 | 1.8 |
| S14 | 0.00 | 0.00 | 0.01 | 0.99 | 0.00 | 0.00 | 0.01 | 0.63 | 0.01 | 0.35 | 1.93 | 5.1 | 9.7 |

**Table S17.** Root mean squared error (coverage, %) of the estimators not shown in Table 2.

*A. Single agents at randomised doses (7 targets)*

| Scenario | Sigmoid Emax DR-CNMA + interactions | Model average, additive forms | Model average, all forms | DIC-selected form |
| --- | --- | --- | --- | --- |
| S1 Base case | 0.14 (96) | 0.13 (96) | 0.13 (97) | 0.14 (92) |
| S2 Few trials | 0.21 (97) | 0.20 (97) | 0.20 (97) | 0.22 (92) |
| S3 Many trials | 0.10 (96) | 0.09 (96) | 0.10 (97) | 0.10 (95) |
| S4 High heterogeneity | 0.19 (96) | 0.18 (97) | 0.18 (98) | 0.19 (92) |
| S5 A-B antagonism | 0.14 (97) | 0.16 (91) | 0.14 (96) | 0.15 (91) |
| S6 Sigmoid truth | 0.19 (94) | 0.18 (92) | 0.18 (93) | 0.18 (92) |
| S7 Linear truth | 0.20 (95) | 0.16 (96) | 0.16 (96) | 0.17 (93) |
| S8 No dose-response | 0.16 (90) | 0.13 (94) | 0.14 (94) | 0.14 (90) |
| S9 Dose-poor network | 0.15 (97) | 0.20 (97) | 0.18 (97) | 0.24 (84) |
| S10 Mildly sigmoid truth | 0.15 (95) | 0.14 (95) | 0.15 (96) | 0.15 (92) |
| S11 Very few trials | 0.26 (98) | 0.24 (97) | 0.24 (98) | 0.28 (93) |
| S12 Sigmoid truth and A-B antagonism | 0.18 (94) | 0.18 (92) | 0.18 (94) | 0.18 (92) |
| S13 Continuous outcome | 0.07 (96) | 0.07 (97) | 0.07 (97) | 0.07 (96) |
| S14 Continuous outcome, sigmoid truth | 0.10 (94) | 0.09 (93) | 0.09 (94) | 0.09 (92) |

*B. Randomised combinations (3 targets)*

| Scenario | Sigmoid Emax DR-CNMA + interactions | Model average, additive forms | Model average, all forms | DIC-selected form |
| --- | --- | --- | --- | --- |
| S1 Base case | 0.26 (95) | 0.16 (94) | 0.18 (96) | 0.20 (91) |
| S2 Few trials | 0.40 (96) | 0.22 (96) | 0.26 (97) | 0.31 (92) |
| S3 Many trials | 0.17 (94) | 0.11 (94) | 0.12 (96) | 0.13 (93) |
| S4 High heterogeneity | 0.31 (95) | 0.20 (97) | 0.22 (98) | 0.25 (93) |
| S5 A-B antagonism | 0.23 (95) | 0.22 (80) | 0.22 (93) | 0.24 (83) |

| Scenario | Sigmoid Emax DR-CNMA + interactions | Model average, additive forms | Model average, all forms | DIC-selected form |
|---|---|---|---|---|
| S6 Sigmoid truth | 0.28 (95) | 0.20 (94) | 0.22 (95) | 0.23 (92) |
| S7 Linear truth | 0.27 (95) | 0.16 (94) | 0.17 (96) | 0.18 (92) |
| S8 No dose-response | 0.28 (92) | 0.15 (94) | 0.17 (95) | 0.19 (91) |
| S9 Dose-poor network | 0.23 (95) | 0.15 (96) | 0.17 (96) | 0.19 (91) |
| S10 Mildly sigmoid truth | 0.27 (94) | 0.17 (93) | 0.20 (95) | 0.22 (90) |
| S11 Very few trials | 0.52 (96) | 0.26 (97) | 0.32 (98) | 0.39 (93) |
| S12 Sigmoid truth and A-B antagonism | 0.25 (95) | 0.28 (75) | 0.25 (93) | 0.27 (84) |
| S13 Continuous outcome | 0.11 (94) | 0.07 (95) | 0.08 (97) | 0.09 (93) |
| S14 Continuous outcome, sigmoid truth | 0.11 (94) | 0.08 (94) | 0.09 (96) | 0.09 (93) |

*C. Single agents at non-randomised doses within the studied range (2 targets)*

| Scenario | Sigmoid Emax DR-CNMA + interactions | Model average, additive forms | Model average, all forms | DIC-selected form |
|---|---|---|---|---|
| S1 Base case | 0.12 (95) | 0.10 (95) | 0.11 (95) | 0.11 (93) |
| S2 Few trials | 0.17 (96) | 0.15 (96) | 0.15 (96) | 0.17 (94) |
| S3 Many trials | 0.08 (94) | 0.07 (95) | 0.08 (95) | 0.08 (93) |
| S4 High heterogeneity | 0.17 (94) | 0.14 (97) | 0.14 (97) | 0.15 (93) |
| S5 A-B antagonism | 0.12 (95) | 0.14 (87) | 0.12 (95) | 0.13 (90) |
| S6 Sigmoid truth | 0.15 (95) | 0.13 (94) | 0.13 (95) | 0.14 (94) |
| S7 Linear truth | 0.16 (93) | 0.12 (95) | 0.13 (95) | 0.13 (94) |
| S8 No dose-response | 0.12 (93) | 0.11 (93) | 0.11 (94) | 0.11 (91) |
| S9 Dose-poor network | 0.14 (96) | 0.16 (95) | 0.16 (96) | 0.20 (82) |

| Scenario | Sigmoid Emax DR-CNMA + interactions | Model average, additive forms | Model average, all forms | DIC-selected form |
| --- | --- | --- | --- | --- |
| S10 Mildly sigmoid truth | 0.13 (96) | 0.11 (95) | 0.11 (96) | 0.12 (94) |
| S11 Very few trials | 0.22 (97) | 0.19 (97) | 0.20 (97) | 0.22 (94) |
| S12 Sigmoid truth and A-B antagonism | 0.14 (95) | 0.19 (82) | 0.16 (93) | 0.17 (87) |
| S13 Continuous outcome | 0.06 (96) | 0.05 (96) | 0.05 (97) | 0.05 (95) |
| S14 Continuous outcome, sigmoid truth | 0.11 (88) | 0.10 (85) | 0.10 (89) | 0.10 (84) |

*D. Combinations never randomised (4 targets)*

| Scenario | Sigmoid Emax DR-CNMA + interactions | Model average, additive forms | Model average, all forms | DIC-selected form |
| --- | --- | --- | --- | --- |
| S1 Base case | 0.24 (96) | 0.23 (96) | 0.23 (96) | 0.24 (93) |
| S2 Few trials | 0.36 (97) | 0.34 (97) | 0.34 (97) | 0.37 (92) |
| S3 Many trials | 0.17 (95) | 0.15 (95) | 0.16 (96) | 0.16 (94) |
| S4 High heterogeneity | 0.32 (95) | 0.30 (96) | 0.30 (97) | 0.32 (91) |
| S5 A-B antagonism | 0.23 (96) | 0.30 (88) | 0.25 (94) | 0.27 (89) |
| S6 Sigmoid truth | 0.27 (95) | 0.26 (95) | 0.26 (95) | 0.26 (94) |
| S7 Linear truth | 0.31 (94) | 0.25 (95) | 0.26 (95) | 0.26 (93) |
| S8 No dose-response | 0.27 (88) | 0.22 (94) | 0.23 (94) | 0.24 (90) |
| S9 Dose-poor network | 0.23 (96) | 0.28 (96) | 0.26 (97) | 0.33 (88) |
| S10 Mildly sigmoid truth | 0.24 (96) | 0.23 (96) | 0.23 (96) | 0.24 (93) |
| S11 Very few trials | 0.47 (97) | 0.42 (97) | 0.43 (98) | 0.48 (92) |
| S12 Sigmoid truth and A-B antagonism | 0.26 (96) | 0.33 (86) | 0.29 (94) | 0.30 (90) |

| Scenario | Sigmoid Emax DR-CNMA + interactions | Model average, additive forms | Model average, all forms | DIC-selected form |
|---|---|---|---|---|
| S13 Continuous outcome | 0.11 (96) | 0.10 (96) | 0.11 (97) | 0.11 (95) |
| S14 Continuous outcome, sigmoid truth | 0.12 (95) | 0.11 (95) | 0.11 (96) | 0.11 (94) |

### S2 Antiemetic application: additional results

**Table S9.** Sensitivity of the Emax DR-CNMA to prior distributions, and the exchangeable-shape model: posterior median (95% credible interval). $E_1$ is the log odds ratio at the standard dose.

| Parameter | Component | Main priors | $\log \kappa \sim N($ [illegible] | $E_1 \sim N(0,$ [illegible] | $\tau \sim U(0, 5$ [illegible] | Exchangeable shape |
|---|---|---|---|---|---|---|
| $E_1$ | Dexamethasone | -0.72 (-0.90 to -0.57) | -0.72 (-0.90 to -0.55) | -0.73 (-0.90 to -0.57) | -0.72 (-0.90 to -0.57) | -0.81 (-0.97 to -0.64) |
| $E_1$ | Ondansetron | -0.97 (-1.09 to -0.85) | -0.98 (-1.10 to -0.86) | -0.97 (-1.10 to -0.85) | -0.97 (-1.09 to -0.85) | -0.98 (-1.09 to -0.86) |
| $E_1$ | Granisetron | -1.33 (-1.60 to -1.07) | -1.36 (-1.62 to -1.10) | -1.34 (-1.59 to -1.08) | -1.33 (-1.60 to -1.07) | -1.32 (-1.59 to -1.06) |
| $E_1$ | Palonosetron | -0.98 (-1.37 to -0.60) | -0.98 (-1.36 to -0.59) | -0.99 (-1.38 to -0.60) | -0.98 (-1.36 to -0.61) | -0.98 (-1.36 to -0.59) |
| $E_1$ | Tropisetron | -0.80 (-1.11 to -0.51) | -0.86 (-1.17 to -0.51) | -0.80 (-1.12 to -0.51) | -0.80 (-1.11 to -0.51) | -0.86 (-1.13 to -0.60) |
| $E_1$ | Ramosetron | -1.19 (-1.60 to -0.80) | -1.19 (-1.59 to -0.78) | -1.20 (-1.62 to -0.80) | -1.19 (-1.60 to -0.79) | -1.20 (-1.61 to -0.79) |
| $E_1$ | Droperidol | -0.53 (-0.75 to -0.35) | -0.54 (-0.81 to -0.32) | -0.53 (-0.75 to -0.35) | -0.53 (-0.74 to -0.35) | -0.62 (-0.80 to -0.44) |
| $E_1$ | Haloperidol | -0.63 (-1.00 to -0.28) | -0.64 (-1.05 to -0.29) | -0.63 (-1.01 to -0.29) | -0.63 (-1.00 to -0.29) | -0.69 (-1.05 to -0.32) |
| $E_1$ | Amisulpride | -0.24 (-1.12 to 0.65) | -0.24 (-1.12 to 0.66) | -0.26 (-1.18 to 0.68) | -0.24 (-1.13 to 0.64) | -0.24 (-1.14 to 0.66) |

| Parameter | Component | Main priors | $\log \kappa \sim N($ [illegible] | $E_1 \sim N(0$ [illegible] | $\tau \sim U(0,5$ [illegible] | Exchangeable shape |
|---|---|---|---|---|---|---|
| $E_1$ | Metoclopramide | -0.44 (-0.65 to -0.23) | -0.44 (-0.66 to -0.22) | -0.44 (-0.65 to -0.23) | -0.44 (-0.66 to -0.23) | -0.45 (-0.67 to -0.22) |
| $E_1$ | $NK_1$ antagonists | -2.12 (-2.62 to -1.64) | -2.16 (-2.68 to -1.65) | -2.14 (-2.65 to -1.66) | -2.11 (-2.61 to -1.64) | -2.19 (-2.68 to -1.72) |
| $\kappa$ | Dexamethasone | 1.46 (0.44 to 4.23) | 1.61 (0.37 to 5.39) | 1.46 (0.44 to 4.17) | 1.49 (0.44 to 4.27) | 0.56 (0.20 to 2.24) |
| $\kappa$ | Ondansetron | 0.40 (0.14 to 0.96) | 0.31 (0.07 to 0.86) | 0.39 (0.14 to 0.94) | 0.40 (0.14 to 0.95) | 0.36 (0.14 to 0.78) |
| $\kappa$ | Granisetron | 0.25 (0.10 to 0.65) | 0.19 (0.06 to 0.54) | 0.25 (0.10 to 0.64) | 0.25 (0.10 to 0.66) | 0.29 (0.11 to 0.67) |
| $\kappa$ | Palonosetron | 1.00 (0.15 to 6.88) | 1.01 (0.02 to 54.35) | 1.01 (0.14 to 6.95) | 1.01 (0.14 to 7.30) | 0.40 (0.10 to 1.73) |
| $\kappa$ | Tropisetron | 0.59 (0.11 to 3.26) | 0.30 (0.01 to 4.35) | 0.59 (0.11 to 3.21) | 0.59 (0.11 to 3.33) | 0.38 (0.10 to 1.27) |
| $\kappa$ | Ramosetron | 0.97 (0.14 to 6.35) | 0.90 (0.02 to 45.65) | 0.97 (0.15 to 6.59) | 0.96 (0.15 to 6.44) | 0.40 (0.11 to 1.72) |
| $\kappa$ | Droperidol | 1.11 (0.17 to 5.30) | 1.01 (0.03 to 9.60) | 1.11 (0.17 to 5.30) | 1.10 (0.18 to 5.31) | 0.42 (0.12 to 1.81) |
| $\kappa$ | Haloperidol | 0.77 (0.12 to 5.42) | 0.47 (0.01 to 20.72) | 0.78 (0.13 to 5.34) | 0.79 (0.12 to 5.31) | 0.39 (0.11 to 1.48) |
| $\kappa$ | Amisulpride | 0.99 (0.14 to 7.25) | 0.95 (0.02 to 48.15) | 1.00 (0.15 to 6.87) | 1.01 (0.13 to 7.65) | 0.40 (0.11 to 1.76) |
| $\kappa$ | Metoclopramide | 0.90 (0.13 to 6.15) | 0.66 (0.02 to 26.67) | 0.88 (0.13 to 6.12) | 0.89 (0.13 to 6.08) | 0.40 (0.11 to 1.55) |
| $\kappa$ | $NK_1$ antagonists | 0.66 (0.15 to 2.10) | 0.48 (0.03 to 2.06) | 0.64 (0.15 to 2.00) | 0.66 (0.15 to 2.05) | 0.41 (0.12 to 1.18) |
| $\tau$ | | 0.42 (0.34 to 0.50) | 0.42 (0.34 to 0.50) | 0.42 (0.34 to 0.51) | 0.42 (0.34 to 0.51) | 0.43 (0.34 to 0.51) |

**Table S10.** Nodes of the split network for which the 95% credible interval of the split-node NMA excludes the posterior median of the Emax DR-CNMA. DEX, dexamethasone; OND, ondansetron; DRO, droperidol; MET, metoclopramide; PAL, palonosetron; NK1, neurokinin-1 antagonist.

| Regimen (component × dose in standard doses) | Arms | Split-node NMA, log odds ratio (95% CrI) | Emax DR-CNMA, log odds ratio (95% CrI) |
| --- | --- | --- | --- |
| DEX × 0.875 + OND × 1 + MET × 1 | 1 | -6.81 (-13.30 to -3.20) | -2.08 (-2.41 to -1.77) |
| DEX × 1.75 + OND × 1 + MET × 1 | 1 | -8.48 (-15.01 to -4.69) | -2.38 (-2.69 to -2.07) |
| DEX × 1 + OND × 1 | 4 | -1.10 (-1.60 to -0.59) | -1.69 (-1.91 to -1.50) |
| DEX × 1 + OND × 1 + DRO × 2 | 2 | -1.65 (-2.25 to -1.08) | -2.41 (-2.70 to -2.14) |
| DRO × 2.24 | 2 | -3.01 (-6.21 to -1.08) | -0.75 (-0.92 to -0.58) |
| GRA × 0.295 | 1 | -2.32 (-3.72 to -1.02) | -0.90 (-1.23 to -0.58) |
| GRA × 0.57 | 1 | -2.85 (-4.27 to -1.51) | -1.16 (-1.44 to -0.85) |
| GRA × 1.08 | 1 | -2.98 (-4.42 to -1.65) | -1.35 (-1.62 to -1.09) |
| OND × 1 + MET × 1 | 2 | -5.79 (-12.27 to -2.48) | -1.41 (-1.67 to -1.14) |
| PAL × 1 + NK1 × 2 | 1 | -10.68 (-24.44 to -4.37) | -3.63 (-4.36 to -2.95) |

**Table S11.** The ten trials with the largest increase in residual deviance under the Emax DR-CNMA relative to the split-node NMA.

| Trial | Arms | Split-node NMA | Emax DR-CNMA | Difference |
| --- | --- | --- | --- | --- |
| Mullick-2002 | 3 | 2.6 | 9.0 | 6.4 |
| Mikawa-1997 | 5 | 5.1 | 10.4 | 5.3 |
| Muller-2003 | 3 | 2.7 | 7.2 | 4.5 |
| Choi-2016 | 2 | 1.3 | 5.3 | 4.0 |
| Apfel-2004-1 | 8 | 7.3 | 9.9 | 2.6 |
| Bataille-2016 | 2 | 3.8 | 6.3 | 2.4 |
| Long-2014 | 2 | 2.1 | 4.3 | 2.2 |
| Mikawa-1995 | 3 | 3.0 | 5.1 | 2.1 |
| Park-2012 | 2 | 1.4 | 3.2 | 1.7 |
| Green-2012 | 2 | 2.1 | 3.8 | 1.7 |

**Table S12.** Interaction estimates. Positive values indicate that the combination is less effective than additivity predicts.

| Model | Pair | Interaction $\gamma$, log odds ratio (95% CrI) |
|---|---|---|
| Component model | DEX with OND | 0.19 (-0.12 to 0.50) |
| Component model | DEX with GRA | 0.15 (-0.45 to 0.74) |
| Component model | DEX with DRO | 0.29 (-0.12 to 0.70) |
| Component model | OND with DRO | 0.08 (-0.29 to 0.44) |
| Class model | DEX with HT3 | 0.20 (-0.07 to 0.46) |
| Class model | DEX with D2 | 0.24 (-0.12 to 0.60) |
| Class model | HT3 with D2 | 0.17 (-0.15 to 0.48) |

**Table S13.** Odds ratios against no prophylaxis (95% credible interval) for selected regimens, and absolute risk of vomiting under the Emax DR-CNMA at a control-group risk of 30%. “Arms” is the number of arms of the exact regimen in the dataset.

| Regimen | Arms | Split-node NMA | Dose-ignoring CNMA | DR-CNMA Emax | DR-CNMA Emax + interactions | Risk (%) at a control risk of 30%, Emax DR-CNMA |
|---|---|---|---|---|---|---|
| Dexamethasone 4 mg | 8 | 0.47 (0.31 to 0.70) | 0.40 (0.34 to 0.46) | 0.48 (0.41 to 0.57) | 0.45 (0.37 to 0.54) | 17.2 (14.9 to 19.5) |
| Dexamethasone 8 mg | 33 | 0.36 (0.28 to 0.47) | 0.40 (0.34 to 0.46) | 0.36 (0.30 to 0.42) | 0.34 (0.28 to 0.40) | 13.3 (11.5 to 15.3) |
| Ondansetron 4 mg | 84 | 0.35 (0.30 to 0.41) | 0.36 (0.32 to 0.41) | 0.38 (0.33 to 0.43) | 0.37 (0.32 to 0.42) | 14.0 (12.6 to 15.5) |
| Ondansetron 8 mg | 33 | 0.33 (0.27 to 0.41) | 0.36 (0.32 to 0.41) | 0.32 (0.28 to 0.37) | 0.31 (0.27 to 0.36) | 12.1 (10.6 to 13.7) |
| Granisetron 1 mg | 5 | 0.24 (0.15 to 0.39) | 0.26 (0.20 to 0.33) | 0.26 (0.20 to 0.34) | 0.26 (0.20 to 0.34) | 10.1 (8.0 to 12.9) |
| Palonosetron 0.075 mg | 11 | 0.39 (0.26 to 0.59) | 0.38 (0.25 to 0.56) | 0.37 (0.25 to 0.55) | 0.37 (0.25 to 0.54) | 13.8 (9.8 to 19.1) |
| Droperidol 0.625 mg | 5 | 0.36 (0.16 to 0.75) | 0.48 (0.40 to 0.57) | 0.59 (0.47 to 0.70) | 0.56 (0.44 to 0.68) | 20.1 (16.9 to 23.2) |
| Droperidol 1.25 mg | 20 | 0.53 (0.41 to 0.69) | 0.48 (0.40 to 0.57) | 0.49 (0.41 to 0.57) | 0.46 (0.38 to 0.55) | 17.3 (15.0 to 19.7) |
| Metoclopramide 10 mg | 25 | 0.61 (0.47 to 0.79) | 0.63 (0.50 to 0.81) | 0.64 (0.52 to 0.80) | 0.63 (0.51 to 0.79) | 21.7 (18.3 to 25.5) |
| Aprepitant 40 mg | 5 | 0.06 (0.03 to 0.12) | 0.10 (0.06 to 0.16) | 0.12 (0.07 to 0.19) | 0.12 (0.07 to 0.20) | 4.9 (3.0 to 7.7) |

| Regimen | Arms | Split-node NMA | Dose-ignoring CNMA | DR-CNMA Emax | DR-CNMA Emax + interactions | Risk (%) at a control risk of 30%, Emax DR-CNMA |
| --- | --- | --- | --- | --- | --- | --- |
| Dexamethasone 4 mg + ondansetron 4 mg | 4 | 0.33 (0.20 to 0.56) | 0.14 (0.12 to 0.18) | 0.18 (0.15 to 0.22) | 0.20 (0.15 to 0.27) | 7.3 (6.0 to 8.8) |
| Dexamethasone 8 mg + ondansetron 4 mg | 9 | 0.08 (0.04 to 0.15) | 0.14 (0.12 to 0.18) | 0.14 (0.11 to 0.17) | 0.15 (0.11 to 0.20) | 5.5 (4.5 to 6.7) |
| Dexamethasone 4 mg + droperidol 0.625 mg | 0 | – | 0.19 (0.15 to 0.24) | 0.28 (0.22 to 0.36) | 0.33 (0.22 to 0.50) | 10.9 (8.4 to 13.5) |
| Ondansetron 4 mg + droperidol 0.625 mg | 1 | 0.10 (0.00 to 0.87) | 0.17 (0.14 to 0.21) | 0.22 (0.17 to 0.28) | 0.22 (0.15 to 0.33) | 8.7 (6.9 to 10.7) |
| Dexamethasone 4 mg + ondansetron 4 mg + droperidol 0.625 mg | 0 | – | 0.07 (0.05 to 0.09) | 0.11 (0.08 to 0.14) | 0.16 (0.10 to 0.26) | 4.4 (3.3 to 5.8) |
| Dexamethasone 8 mg + palonosetron 0.075 mg | 3 | 0.06 (0.02 to 0.17) | 0.15 (0.10 to 0.23) | 0.13 (0.09 to 0.20) | 0.12 (0.08 to 0.19) | 5.4 (3.6 to 8.1) |
| Dexamethasone 8 mg + aprepitant 40 mg | 0 | – | 0.04 (0.02 to 0.07) | 0.04 (0.03 to 0.07) | 0.04 (0.02 to 0.07) | 1.8 (1.1 to 3.0) |

| Regimen | Arms | Split-node NMA | Dose-ignoring CNMA | DR-CNMA Emax | DR-CNMA Emax + interactions | Risk (%) at a control risk of 30%, Emax DR-CNMA |
|---|---|---|---|---|---|---|
| Dexamethasone 4 mg + ondansetron 4 mg + aprepitant 40 mg | 0 | – | 0.01 (0.01 to 0.02) | 0.02 (0.01 to 0.04) | 0.02 (0.01 to 0.04) | 0.9 (0.5 to 1.6) |
| Dexamethasone 4 mg + palonosetron 0.075 mg + droperidol 0.625 mg | 0 | – | 0.07 (0.04 to 0.11) | 0.11 (0.07 to 0.17) | 0.12 (0.07 to 0.22) | 4.3 (2.7 to 6.7) |

**Table S14.** Dose-ranging trials whose dose arms were pooled in the source review and were re-extracted from the original reports: arms entering the analysis. Doses in mg. “Flag” marks trials excluded in the sensitivity analysis.

| Trial | Arm | Vomiting within 24 h (events/n) | Sums reproduce the review | Flag |
|---|---|---|---|---|
| Choi-1999 | placebo / no prophylaxis | 11/40 | yes | |
| Choi-1999 | ondansetron 4 | 5/40 | yes | |
| Choi-1999 | ondansetron 8 | 3/40 | yes | |
| Choi-1999 | granisetron 1.5 | 2/40 | yes | |
| Choi-1999 | granisetron 3 | 3/40 | yes | |
| Lee-Y-2004 | dexamethasone 12 | 4/38 | yes | counts read from a figure |
| Lee-Y-2004 | dexamethasone 8 | 5/36 | yes | counts read from a figure |
| Lee-Y-2004 | dexamethasone 4 | 7/38 | yes | counts read from a figure |
| Lee-Y-2004 | dexamethasone 2 | 9/36 | yes | counts read from a figure |
| Lee-Y-2004 | placebo / no prophylaxis | 11/35 | yes | counts read from a figure |
| Choi-2008 | placebo / no prophylaxis | 8/50 | yes | |

| Trial | Arm | Vomiting within 24 h (events/n) | Sums reproduce the review | Flag |
| --- | --- | --- | --- | --- |
| Choi-2008 | ramosetron 0.15 | 4/50 | yes | |
| Choi-2008 | ramosetron 0.3 | 4/50 | yes | |
| Choi-2008 | ramosetron 0.45 | 4/50 | yes | |
| Honkavaara-1996 | placebo / no prophylaxis | 6/25 | yes | |
| Honkavaara-1996 | ondansetron 4 | 2/25 | yes | |
| Honkavaara-1996 | ondansetron 8 | 4/25 | yes | |
| Grover-2009 | placebo / no prophylaxis | 15/36 | yes | |
| Grover-2009 | ondansetron 4 | 3/33 | yes | |
| Grover-2009 | ondansetron 8 | 0/34 | yes | |
| Morin-1999 | placebo / no prophylaxis | 9/45 | yes | |
| Morin-1999 | droperidol 0.625 | 4/46 | yes | |
| Morin-1999 | droperidol 1.25 | 10/47 | yes | |
| Morin-1999 | droperidol 2.5 | 1/46 | yes | |
| Tang-1998-b | placebo / no prophylaxis | 18/37 | yes | |
| Tang-1998-b | ondansetron 4 | 28/112 | yes | |
| Kim-2000 | placebo / no prophylaxis | 5/30 | yes | |
| Kim-2000 | droperidol 1.25 | 2/21 | yes | |
| Kim-2000 | ondansetron 4 | 3/19 | yes | |
| Kim-2000 | ondansetron 8 | 2/20 | yes | |
| Beattie-1993 | placebo / no prophylaxis | 13/26 | yes | |
| Beattie-1993 | droperidol 0.668 | 14/26 | yes | |
| Beattie-1993 | droperidol 1.337 | 5/24 | yes | |
| Beattie-1993 | droperidol 2.005 | 4/24 | yes | |
| DAngelo-2005 | placebo / no prophylaxis | 8/30 | yes | |

| Trial | Arm | Vomiting within 24 h (events/n) | Sums reproduce the review | Flag |
| --- | --- | --- | --- | --- |
| DAngelo-2005 | granisetron 0.1 | 8/31 | yes | |
| DAngelo-2005 | granisetron 0.2 | 7/27 | yes | |
| DAngelo-2005 | granisetron 0.3 | 7/33 | yes | |
| Foster-1996 | placebo / no prophylaxis | 1/38 | yes | |
| Foster-1996 | droperidol 0.5 | 1/35 | yes | |
| Foster-1996 | droperidol 1 | 0/40 | yes | |
| Hanaoka-2004 | placebo / no prophylaxis | 45/107 | yes | |
| Hanaoka-2004 | granisetron 1 | 17/104 | yes | |
| Hanaoka-2004 | granisetron 3 | 22/104 | yes | |
| Khalil-1994 | placebo / no prophylaxis | 79/143 | partly | counts read from a figure; sum differs from Cochrane by 5 |
| Khalil-1994 | ondansetron 1 | 58/131 | partly | counts read from a figure; sum differs from Cochrane by 5 |
| Khalil-1994 | ondansetron 4 | 50/136 | partly | counts read from a figure; sum differs from Cochrane by 5 |
| Khalil-1994 | ondansetron 8 | 53/129 | partly | counts read from a figure; sum differs from Cochrane by 5 |
| McKenzie-1993 | placebo / no prophylaxis | 75/139 | partly | sum differs from Cochrane by 1 |

| Trial | Arm | Vomiting within 24 h (events/n) | Sums reproduce the review | Flag |
| --- | --- | --- | --- | --- |
| McKenzie-1993 | ondansetron 1 | 51/133 | partly | sum differs from Cochrane by 1 |
| McKenzie-1993 | ondansetron 4 | 33/136 | partly | sum differs from Cochrane by 1 |
| McKenzie-1993 | ondansetron 8 | 31/136 | partly | sum differs from Cochrane by 1 |
| Mortensen-1982 | placebo / no prophylaxis | 16/36 | no | paper totals differ from Cochrane (16/36, 17/78 vs 6/36, 6/78) |
| Mortensen-1982 | droperidol 2.5 | 9/40 | no | paper totals differ from Cochrane (16/36, 17/78 vs 6/36, 6/78) |
| Mortensen-1982 | droperidol 5 | 8/38 | no | paper totals differ from Cochrane (16/36, 17/78 vs 6/36, 6/78) |
| Gan-2011 | placebo / no prophylaxis | 43/103 | yes | |
| Gan-2011 | ondansetron 4 | 23/104 | yes | |
| Wang-2000-c | placebo / no prophylaxis | 8/43 | yes | |
| Wang-2000-c | dexamethasone 1.25 | 6/44 | yes | |
| Wang-2000-c | dexamethasone 2.5 | 4/43 | yes | |
| Wang-2000-c | dexamethasone 5 | 3/43 | yes | |
| Wang-2000-c | dexamethasone 10 | 3/44 | yes | |
| Liu-1999 | placebo / no prophylaxis | 19/30 | yes | |
| Liu-1999 | dexamethasone 1.25 | 15/30 | yes | |

| Trial | Arm | Vomiting within 24 h (events/n) | Sums reproduce the review | Flag |
|---|---|---|---|---|
| Liu-1999 | dexamethasone 2.5 | 8/30 | yes | |
| Liu-1999 | dexamethasone 5 | 6/30 | yes | |
| Liu-1999 | dexamethasone 10 | 6/30 | yes | |
| Candiotti-2008 | placebo / no prophylaxis | 59/135 | yes | |
| Candiotti-2008 | palonosetron 0.075 | 46/138 | yes | |
| DeOliveira-2011 | ondansetron 4 + metoclopramide 10 | 15/36 | yes | weight not reported, 70 kg assumed; all arms also received ondansetron 4 mg and metoclopramide 10 mg |
| DeOliveira-2011 | dexamethasone 3.5 + ondansetron 4 + metoclopramide 10 | 7/34 | yes | weight not reported, 70 kg assumed; all arms also received ondansetron 4 mg and metoclopramide 10 mg |
| DeOliveira-2011 | dexamethasone 7 + ondansetron 4 + metoclopramide 10 | 2/36 | yes | weight not reported, 70 kg assumed; all arms also received ondansetron 4 mg and metoclopramide 10 mg |
| Gan-2007 | aprepitant 40 | 25/248 | yes | |
| Gan-2007 | aprepitant 125 | 12/239 | yes | |
| Gan-2007 | ondansetron 4 | 64/246 | yes | |
| Hegde-2014 | placebo / no prophylaxis | 22/44 | yes | |
| Hegde-2014 | ondansetron 4 | 23/86 | yes | |
| Hegde-2014 | ondansetron 8 | 8/43 | yes | |

| Trial | Arm | Vomiting within 24 h (events/n) | Sums reproduce the review | Flag |
|---|---|---|---|---|
| Korttila-1979 | droperidol 1.25 | 6/36 | yes | metoclopramide count read from a figure |
| Korttila-1979 | metoclopramide 10 | 13/37 | yes | metoclopramide count read from a figure |
| Korttila-1979 | placebo / no prophylaxis | 16/40 | yes | metoclopramide count read from a figure |
| Mikawa-1995 | placebo / no prophylaxis | 32/40 | yes | |
| Mikawa-1995 | granisetron 1.08 | 7/40 | yes | |
| Mikawa-1995 | granisetron 2.16 | 9/40 | yes | |
| Pearman-1994 | placebo / no prophylaxis | 155/282 | yes | |
| Pearman-1994 | ondansetron 1 | 111/264 | yes | |
| Pearman-1994 | ondansetron 4 | 84/272 | yes | |
| Pearman-1994 | ondansetron 8 | 85/265 | yes | |
| Rust-1994 | placebo / no prophylaxis | 151/204 | yes | |
| Rust-1994 | ondansetron 4 | 123/201 | yes | |
| Rust-1994 | ondansetron 8 | 119/201 | yes | |
| Rust-1994 | ondansetron 16 | 95/207 | yes | |
| White-2005-1 | placebo / no prophylaxis | 1/20 | yes | |
| White-2005-1 | droperidol 0.625 | 0/20 | yes | |
| White-2005-1 | droperidol 1.25 | 0/20 | yes | |
| Dsouza-2011 | dexamethasone 4 | 2/31 | yes | |
| Dsouza-2011 | dexamethasone 8 | 1/30 | yes | |
| Dsouza-2011 | ondansetron 4 | 2/31 | yes | |

| Trial | Arm | Vomiting within 24 h (events/n) | Sums reproduce the review | Flag |
| --- | --- | --- | --- | --- |
| Helmers-1993 | placebo / no prophylaxis | 167/235 | partly (n yes; Cochrane r = emesis-free count, not events) | events = n - emesis-free; Cochrane appears to have entered emesis-free counts |
| Helmers-1993 | ondansetron 1 | 166/231 | partly (n yes; Cochrane r = emesis-free count, not events) | events = n - emesis-free; Cochrane appears to have entered emesis-free counts |
| Helmers-1993 | ondansetron 8 | 128/228 | partly (n yes; Cochrane r = emesis-free count, not events) | events = n - emesis-free; Cochrane appears to have entered emesis-free counts |
| Helmers-1993 | ondansetron 16 | 140/229 | partly (n yes; Cochrane r = emesis-free count, not events) | events = n - emesis-free; Cochrane appears to have entered emesis-free counts |
| Kovac-2008 | placebo / no prophylaxis | 82/136 | yes | |
| Kovac-2008 | palonosetron 0.075 | 54/135 | yes | |
| Mikawa-1997 | placebo / no prophylaxis | 33/40 | no (close: 33 vs 29 placebo; 63 vs 62 granisetron) | paper totals differ from Cochrane (33/40, 63/160 vs 29/40, 62/160) |
| Mikawa-1997 | granisetron 0.11 | 31/40 | no (close: 33 vs 29 placebo; 63 vs 62 granisetron) | paper totals differ from Cochrane (33/40, 63/160 vs 29/40, 62/160) |

| Trial | Arm | Vomiting within 24 h (events/n) | Sums reproduce the review | Flag |
| --- | --- | --- | --- | --- |
| Mikawa-1997 | granisetron 0.295 | 13/40 | no (close: 33 vs 29 placebo; 63 vs 62 granisetron) | paper totals differ from Cochrane (33/40, 63/160 vs 29/40, 62/160) |
| Mikawa-1997 | granisetron 0.57 | 9/40 | no (close: 33 vs 29 placebo; 63 vs 62 granisetron) | paper totals differ from Cochrane (33/40, 63/160 vs 29/40, 62/160) |
| Mikawa-1997 | granisetron 1.16 | 10/40 | no (close: 33 vs 29 placebo; 63 vs 62 granisetron) | paper totals differ from Cochrane (33/40, 63/160 vs 29/40, 62/160) |
| Wilson-1996 | placebo / no prophylaxis | 88/133 | yes | |
| Wilson-1996 | granisetron 0.1 | 73/132 | yes | |
| Wilson-1996 | granisetron 1 | 49/134 | yes | |
| Wilson-1996 | granisetron 3 | 49/128 | yes | |
| Zarate-2000 | ondansetron 4 | 3/49 | yes | |
| Zarate-2000 | ondansetron 8 | 1/50 | yes | |

Trials not included: Chia 2004 (promethazine), Gesztesi 2000 (CP-122,721), Kranke 2012 (buspirone) and Singla 2010 (casopitant), because the drugs are outside the modelled components; Diemunsch 2007, because the available report gives results by dose only pooled with another trial; Hu 2017, which is not in the review’s data for this outcome; and Lee 2000, Principi 1996 and Scuderi 2001, whose reports could not be obtained.

**Table S15.** Model fit (DIC) in the main analysis, after exclusion of the eight re-extracted trials flagged as uncertain, and in the trials usable as published in the source review (no re-extracted trials).

| Model | Main analysis (636 arms) | Without flagged trials (605 arms) | Trials usable as published (521 arms) |
| --- | --- | --- | --- |
| Split-node NMA | 1118.7 | 1063.8 | 923.1 |
| Dose-ignoring CNMA | 1073.0 | 1017.6 | 881.9 |
| Linear DR-CNMA | 1104.8 | 1046.2 | 905.0 |

| Model | Main analysis (636 arms) | Without flagged trials (605 arms) | Trials usable as published (521 arms) |
|---|---|---|---|
| Emax DR-CNMA | 1063.2 | 1012.4 | 881.7 |

### S3 LDL cholesterol application: additional results

**Table S18.** Percent change in LDL cholesterol against no treatment (95% credible interval) for every regimen in the network and for each component at its standard dose, on the log ratio scale.

| Regimen (component × dose in standard doses) | Trials | Split-node NMA, % change | Emax DR-CNMA, % change | Sigmoid Emax DR-CNMA, % change |
|---|---|---|---|---|
| ROS × 1 | 56 | −43.8 (−45.2 to −42.3) | −45.5 (−46.7 to −44.2) | −44.7 (−45.9 to −43.4) |
| ATO × 0.5 | 65 | −34.5 (−36.0 to −32.8) | −35.6 (−37.0 to −34.1) | −35.7 (−37.1 to −34.3) |
| SIM × 0.333 | 14 | −28.2 (−31.0 to −25.3) | −25.9 (−28.0 to −23.9) | −27.1 (−28.8 to −25.3) |
| ATO × 1 | 55 | −40.7 (−42.3 to −39.0) | −41.6 (−42.9 to −40.4) | −40.8 (−41.9 to −39.5) |
| ATO × 2 | 38 | −45.3 (−46.9 to −43.6) | −45.5 (−46.8 to −44.1) | −45.2 (−46.4 to −43.9) |
| ATO × 4 | 30 | −48.4 (−50.2 to −46.7) | −47.7 (−49.1 to −46.2) | −48.8 (−50.2 to −47.3) |
| SIM × 2.67 | 14 | −44.7 (−47.3 to −42.0) | −42.5 (−44.3 to −40.7) | −44.0 (−45.8 to −42.2) |
| EZE × 1 | 21 | −17.9 (−20.8 to −14.9) | −21.6 (−22.8 to −20.5) | −21.5 (−22.6 to −20.5) |
| SIM × 2.67 + EZE × 1 | 3 | −55.2 (−58.6 to −51.6) | −54.9 (−56.5 to −53.4) | −56.1 (−57.6 to −54.5) |
| FLU × 1.33 + EZE × 1 | 3 | −48.3 (−53.9 to −42.2) | −48.1 (−52.3 to −43.7) | −47.3 (−50.9 to −43.5) |
| FLU × 1.33 | 5 | −33.3 (−39.1 to −26.9) | −33.8 (−39.0 to −28.3) | −32.9 (−37.2 to −28.1) |
| ATO × 0.5 + EZE × 1 | 16 | −50.6 (−52.6 to −48.5) | −49.5 (−50.9 to −48.1) | −49.6 (−50.9 to −48.2) |
| ROS × 0.5 | 22 | −39.3 (−41.5 to −37.2) | −39.8 (−41.5 to −38.1) | −39.6 (−41.0 to −38.0) |
| SIM × 0.667 + EZE × 1 | 18 | −47.2 (−49.0 to −45.2) | −47.8 (−49.1 to −46.5) | −47.4 (−48.6 to −46.1) |
| SIM × 1.33 | 27 | −37.7 (−39.6 to −35.7) | −39.0 (−40.4 to −37.6) | −38.7 (−40.0 to −37.3) |
| ROS × 2 | 42 | −49.1 (−50.5 to −47.6) | −48.9 (−50.1 to −47.6) | −49.1 (−50.2 to −47.9) |

| Regimen (component × dose in standard doses) | Trials | Split-node NMA, % change | Emax DR-CNMA, % change | Sigmoid Emax DR-CNMA, % change |
| --- | --- | --- | --- | --- |
| ATO × 2 + EZE × 1 | 7 | −57.8 (−60.2 to −55.3) | −57.3 (−58.6 to −55.9) | −57.0 (−58.2 to −55.7) |
| SIM × 0.667 | 28 | −30.7 (−32.6 to −28.6) | −33.4 (−34.9 to −31.8) | −32.9 (−34.3 to −31.5) |
| SIM × 0.333 + EZE × 1 | 11 | −41.2 (−44.0 to −38.4) | −42.0 (−43.6 to −40.2) | −42.8 (−44.2 to −41.3) |
| SIM × 1.33 + EZE × 1 | 17 | −51.9 (−53.7 to −50.0) | −52.2 (−53.5 to −50.9) | −51.9 (−53.0 to −50.6) |
| ROS × 4 | 16 | −52.5 (−54.6 to −50.4) | −50.8 (−52.2 to −49.4) | −52.7 (−54.1 to −51.2) |
| ROS × 4 + EZE × 1 | 1 | −66.6 (−71.2 to −61.3) | −61.5 (−62.8 to −60.2) | −62.9 (−64.2 to −61.5) |
| ROS × 1 + EZE × 1 | 18 | −54.9 (−56.7 to −53.0) | −57.3 (−58.4 to −56.0) | −56.6 (−57.7 to −55.4) |
| ROS × 2 + EZE × 1 | 6 | −59.8 (−62.3 to −57.1) | −60.0 (−61.2 to −58.7) | −60.1 (−61.2 to −58.9) |
| ROS × 0.5 + EZE × 1 | 10 | −51.6 (−53.9 to −49.1) | −52.8 (−54.3 to −51.3) | −52.6 (−53.9 to −51.2) |
| ATO × 1 + EZE × 1 | 4 | −54.9 (−58.1 to −51.6) | −54.3 (−55.5 to −52.9) | −53.5 (−54.7 to −52.2) |
| EZE × 1 + BEM × 1 | 1 | −38.7 (−45.8 to −30.7) | −38.4 (−43.8 to −32.4) | −38.6 (−43.9 to −32.8) |
| LOV × 0.222 | 2 | −19.5 (−26.8 to −11.5) | −16.6 (−23.2 to −10.6) | −21.2 (−25.9 to −16.4) |
| LOV × 0.889 | 2 | −31.4 (−37.8 to −24.3) | −31.9 (−37.6 to −25.6) | −31.7 (−36.9 to −26.2) |
| ATO × 0.25 | 9 | −25.9 (−29.8 to −21.7) | −27.5 (−29.2 to −25.8) | −30.4 (−31.9 to −28.7) |
| PRA × 0.333 | 7 | −15.1 (−20.2 to −9.6) | −16.9 (−20.6 to −13.3) | −19.3 (−22.2 to −16.6) |
| PIT × 1 | 11 | −32.6 (−36.1 to −28.8) | −33.2 (−36.5 to −29.7) | −33.5 (−36.6 to −30.2) |
| CER × 1.5 | 1 | −32.6 (−40.5 to −23.6) | −33.1 (−38.7 to −26.9) | −32.8 (−38.0 to −27.4) |
| CER × 2 | 1 | −35.9 (−43.2 to −27.5) | −35.9 (−42.5 to −29.0) | −34.7 (−40.3 to −28.8) |
| LOV × 0.444 | 1 | −25.3 (−34.7 to −14.7) | −24.4 (−30.5 to −17.7) | −26.3 (−31.1 to −21.4) |
| LOV × 1.78 | 1 | −39.2 (−47.3 to −30.0) | −37.9 (−44.8 to −30.7) | −37.0 (−43.3 to −30.3) |
| ATO × 0.25 + EZE × 0.5 | 3 | −45.2 (−49.9 to −40.0) | −40.6 (−43.0 to −37.5) | −43.1 (−44.9 to −41.2) |

| Regimen (component × dose in standard doses) | Trials | Split-node NMA, % change | Emax DR-CNMA, % change | Sigmoid Emax DR-CNMA, % change |
| --- | --- | --- | --- | --- |
| PIT × 2 | 4 | −38.5 (−43.1 to −33.4) | −39.0 (−43.4 to −34.5) | −38.6 (−42.4 to −34.6) |
| ROS × 8 | 1 | −52.8 (−60.3 to −43.8) | −51.8 (−53.3 to −50.3) | −55.5 (−57.5 to −53.6) |
| ROS × 0.25 | 6 | −37.2 (−41.0 to −33.2) | −31.8 (−34.1 to −29.5) | −33.9 (−35.8 to −32.0) |
| FLU × 0.0417 | 1 | −11.7 (−20.5 to −1.6) | −3.9 (−6.7 to −2.4) | −10.2 (−13.6 to −7.3) |
| FLU × 0.0833 | 1 | −15.5 (−24.5 to −5.4) | −7.2 (−11.3 to −4.6) | −13.6 (−17.2 to −10.4) |
| FLU × 0.167 | 2 | −16.7 (−23.1 to −9.9) | −12.5 (−17.3 to −8.5) | −17.7 (−21.2 to −14.3) |
| FLU × 0.333 | 5 | −21.0 (−25.4 to −16.2) | −19.5 (−23.8 to −14.8) | −22.4 (−25.7 to −19.0) |
| PIT × 1 + EZE × 1 | 2 | −47.9 (−53.3 to −42.0) | −47.6 (−50.4 to −44.7) | −47.8 (−50.4 to −45.1) |
| PIT × 2 + EZE × 1 | 2 | −52.1 (−57.0 to −46.6) | −52.2 (−55.7 to −48.6) | −51.8 (−54.9 to −48.6) |
| ROS × 0.25 + EZE × 1 | 4 | −48.8 (−52.3 to −45.0) | −46.6 (−48.6 to −44.6) | −48.2 (−49.8 to −46.5) |
| PRA × 0.167 | 1 | −12.4 (−23.1 to −0.2) | −10.9 (−14.7 to −7.8) | −15.2 (−18.5 to −12.4) |
| PRA × 0.667 | 7 | −24.5 (−28.3 to −20.5) | −23.4 (−26.3 to −20.3) | −23.8 (−26.3 to −21.3) |
| PRA × 1.33 | 10 | −27.6 (−31.0 to −24.1) | −29.0 (−31.9 to −26.2) | −28.4 (−31.1 to −25.7) |
| FLU × 1 | 1 | – | −31.2 (−35.4 to −26.5) | −30.7 (−34.5 to −26.5) |
| FLU × 0.333 + EZE × 1 | 1 | – | −36.9 (−40.4 to −33.1) | −39.1 (−41.9 to −36.3) |
| ATO × 0.25 + EZE × 1 | 4 | −45.6 (−49.4 to −41.5) | −43.2 (−44.7 to −41.6) | −45.4 (−46.8 to −43.9) |
| ATO × 4 + BEM × 1 | 1 | −58.9 (−65.8 to −50.6) | −58.9 (−62.6 to −54.8) | −60.0 (−63.4 to −56.0) |
| SIM × 0.167 | 4 | −24.7 (−29.2 to −19.7) | −17.9 (−20.2 to −15.8) | −21.6 (−23.6 to −19.6) |
| EZE × 2 | 1 | −23.5 (−38.4 to −4.7) | −24.1 (−29.6 to −21.8) | −24.6 (−27.1 to −22.7) |
| PRA × 2.67 | 2 | −32.3 (−39.0 to −25.1) | −33.0 (−37.5 to −28.9) | −32.9 (−36.7 to −29.1) |
| FLU × 0.667 | 2 | −26.9 (−33.2 to −20.2) | −27.1 (−30.8 to −22.8) | −27.6 (−31.0 to −23.8) |

| Regimen (component × dose in standard doses) | Trials | Split-node NMA, % change | Emax DR-CNMA, % change | Sigmoid Emax DR-CNMA, % change |
|---|---|---|---|---|
| ROS × 1.5 | 1 | −47.8 (−56.6 to −37.4) | −47.7 (−48.9 to −46.5) | −47.4 (−48.5 to −46.2) |
| ATO × 4 + EZE × 1 | 1 | −55.2 (−60.0 to −49.7) | −59.0 (−60.4 to −57.5) | −59.8 (−61.2 to −58.4) |
| ATO × 1 + EZE × 1 + BEM × 1 | 1 | −62.4 (−68.9 to −54.6) | −64.1 (−67.2 to −60.5) | −63.6 (−66.8 to −60.1) |
| SIM × 0.0833 | 2 | −18.4 (−25.3 to −10.7) | −11.0 (−12.9 to −9.4) | −16.7 (−19.0 to −14.6) |
| ROS × 0.1 | 3 | −25.9 (−32.4 to −18.7) | −19.8 (−22.3 to −17.5) | −26.4 (−28.7 to −23.9) |
| PIT × 0.5 | 3 | −25.1 (−31.6 to −17.9) | −25.7 (−30.0 to −21.5) | −28.2 (−31.7 to −24.7) |
| CER × 1 | 1 | −29.5 (−37.6 to −20.3) | −28.8 (−34.9 to −22.5) | −30.2 (−35.3 to −25.1) |
| ROS × 0.2 | 1 | −32.8 (−44.2 to −19.2) | −28.9 (−31.4 to −26.5) | −32.1 (−34.0 to −30.0) |
| ROS × 0.4 | 1 | −38.1 (−49.8 to −24.0) | −37.5 (−39.4 to −35.5) | −37.8 (−39.4 to −36.1) |
| SIM × 1 | 0 | – | −36.9 (−38.3 to −35.5) | −36.3 (−37.6 to −35.0) |
| PRA × 1 | 0 | – | −26.9 (−29.5 to −24.2) | −26.5 (−29.0 to −23.9) |
| LOV × 1 | 0 | – | −33.0 (−38.9 to −26.8) | −32.6 (−37.9 to −27.0) |
| BEM × 1 | 0 | – | −21.4 (−28.4 to −13.7) | −21.7 (−28.5 to −14.3) |

**Table S19.** Interaction estimates in the LDL cholesterol network. (a) Log ratio scale.

| Model | Pair | Interaction, % change in LDL cholesterol relative to multiplicative effects (95% CrI) |
|---|---|---|
| Component model, dose-dependent | ATO with EZE | 0.0 (−2.1 to 2.1) |
| Component model, dose-dependent | ROS with EZE | 0.1 (−2.4 to 2.6) |
| Component model, dose-dependent | SIM with EZE | −0.7 (−3.4 to 2.0) |
| Component model, dose-dependent | PIT with EZE | −0.6 (−5.2 to 4.5) |
| Component model, dose-dependent | ATO with BEM | 6.2 (−15.3 to 33.1) |

| Model | Pair | Interaction, % change in LDL cholesterol relative to multiplicative effects (95% CrI) |
| --- | --- | --- |
| Component model, dose-dependent | EZE with BEM | 22.4 (−48.5 to 186.4) |
| Component model | ATO with EZE | −7.0 (−10.5 to −3.2) |
| Component model | ROS with EZE | −2.8 (−6.8 to 1.4) |
| Component model | SIM with EZE | −4.5 (−8.5 to −0.6) |
| Component model | PIT with EZE | −5.1 (−12.6 to 3.1) |
| Component model | ATO with BEM | 12.0 (−11.9 to 40.4) |
| Component model | EZE with BEM | 5.4 (−19.3 to 38.5) |
| Class model | STATIN with EZE | −3.7 (−8.3 to 1.1) |
| Class model | STATIN with BEM | 2.3 (−24.0 to 38.5) |
| Class model | EZE with BEM | −4.1 (−31.3 to 33.9) |

(b) Percent scale.

| Model | Pair | Interaction, percentage points (95% CrI) |
| --- | --- | --- |
| Component model, dose-dependent | ATO with EZE | −1.0 (−2.5 to 0.5) |
| Component model, dose-dependent | ROS with EZE | 2.9 (1.4 to 4.4) |
| Component model, dose-dependent | SIM with EZE | 1.1 (−0.7 to 2.8) |
| Component model, dose-dependent | PIT with EZE | 2.3 (−0.8 to 5.4) |
| Component model, dose-dependent | ATO with BEM | 16.6 (2.5 to 30.3) |
| Component model, dose-dependent | EZE with BEM | 67.3 (14.2 to 120.4) |
| Component model | ATO with EZE | −3.0 (−5.9 to −0.2) |
| Component model | ROS with EZE | 4.0 (1.1 to 6.9) |
| Component model | SIM with EZE | 1.2 (−1.8 to 4.0) |
| Component model | PIT with EZE | 3.1 (−2.3 to 8.5) |
| Component model | ATO with BEM | 21.5 (6.6 to 36.0) |
| Component model | EZE with BEM | 22.0 (2.0 to 41.5) |
| Class model | STATIN with EZE | 2.2 (−1.1 to 5.6) |
| Class model | STATIN with BEM | 12.4 (−6.6 to 31.5) |
| Class model | EZE with BEM | 12.8 (−10.7 to 36.8) |

**Table S20.** Model fit (DIC) in the main analysis and after adding the trials with mixed background statin therapy, and estimates from the enlarged dataset.

| Model | Main analysis (284 trials), DIC | With mixed-background trials (310 trials), DIC |
| --- | --- | --- |
| Split-node NMA | 1316.5 | 1434.2 |

| Model | Main analysis (284 trials), DIC | With mixed-background trials (310 trials), DIC |
|---|---|---|
| Dose-ignoring CNMA | 1417.0 | 1531.2 |
| Linear DR-CNMA | 1441.5 | 1559.2 |
| Emax DR-CNMA | 1317.7 | 1431.8 |
| Sigmoid Emax DR-CNMA | 1296.4 | 1409.3 |
| Class Emax DR-CNMA | 1369.3 | 1487.4 |
| Class Emax DR-CNMA + interactions | 1372.0 | 1488.4 |

| Component | Standard dose | Arms | Dose levels | Dose range (standard doses) | Change in LDL cholesterol at the standard dose (%), Emax DR-CNMA (95% CrI) | $\kappa$ (95% CrI) | Posterior contraction of $\log \kappa$ | Change in LDL cholesterol at the standard dose (%), sigmoid Emax DR-CNMA (95% CrI) |
|---|---|---|---|---|---|---|---|---|
| Atorvastatin | 20 mg | 244 | 5 | 0.25 to 4 | −41.8 (−43.0 to −40.5) | 0.29 (0.25 to 0.35) | 0.99 | −40.9 (−42.1 to −39.7) |
| Rosuvastatin | 10 mg | 195 | 10 | 0.1 to 8 | −45.5 (−46.7 to −44.2) | 0.24 (0.19 to 0.30) | 0.99 | −44.7 (−45.9 to −43.4) |
| Simvastatin | 30 mg | 139 | 6 | 0.083 to 2.7 | −36.9 (−38.2 to −35.5) | 0.37 (0.28 to 0.49) | 0.98 | −36.3 (−37.5 to −35.0) |
| Pravastatin | 30 mg | 28 | 5 | 0.17 to 2.7 | −26.4 (−29.1 to −23.7) | 0.51 (0.24 to 1.06) | 0.86 | −26.1 (−28.5 to −23.5) |
| Lovastatin | 45 mg | 6 | 4 | 0.22 to 1.8 | −33.1 (−38.9 to −27.0) | 0.54 (0.20 to 1.59) | 0.73 | −32.5 (−37.9 to −26.7) |
| Fluvastatin | 60 mg | 21 | 7 | 0.042 to 1.3 | −31.2 (−35.5 to −26.7) | 0.57 (0.22 to 1.58) | 0.75 | −30.7 (−34.6 to −26.6) |
| Pitavastatin | 2 mg | 25 | 3 | 0.5 to 2 | −33.2 (−36.7 to −29.6) | 0.61 (0.30 to 1.10) | 0.89 | −33.5 (−36.7 to −30.1) |

| Component | Standard dose | Arms | Dose levels | Dose range (standard doses) | Change in LDL cholesterol at the standard dose (%), Emax DR-CNMA (95% CrI) | $\kappa$ (95% CrI) | Posterior contraction of $\log \kappa$ | Change in LDL cholesterol at the standard dose (%), sigmoid Emax DR-CNMA (95% CrI) |
|---|---|---|---|---|---|---|---|---|
| Cerivastatin | 0.2 mg | 3 | 3 | 1 to 2 | −28.7 (−34.8 to −22.5) | 0.86 (0.15 to 4.74) | 0.23 | −30.2 (−35.4 to −24.9) |
| Ezetimibe | 10 mg | 169 | 3 | 0.5 to 2 | −22.0 (−23.0 to −20.9) | 0.28 (0.06 to 1.39) | 0.39 | −21.9 (−22.9 to −20.8) |
| Bempedoic acid | 180 mg | 16 | 3 | 0.33 to 1 | −18.7 (−22.0 to −15.3) | 1.08 (0.21 to 6.75) | 0.20 | −18.6 (−21.7 to −15.3) |

### S4 Ulcerative colitis application: additional results

**Table S21.** Odds ratios of remission against placebo (95% credible interval) for every regimen in the network and for each component at its standard dose. Estimates with a posterior standard deviation above 5 on the log scale are not shown.

| Regimen (component × dose in standard doses) | Trials | Split-node NMA, odds ratio | Emax DR-CNMA, odds ratio | Emax DR-CNMA + interactions, odds ratio | Model average, odds ratio |
|---|---|---|---|---|---|
| R5ASA × 1 | 7 | 6.78 (4.06 to 11.92) | 3.39 (2.42 to 4.81) | 4.95 (3.30 to 7.41) | 3.51 (2.46 to 5.19) |
| R5ASA × 1.5 | 2 | 8.77 (3.94 to 21.62) | 3.87 (2.74 to 5.51) | 5.58 (3.74 to 8.39) | 3.88 (2.74 to 5.56) |
| RBUD × 1 | 9 | 2.89 (1.77 to 4.98) | 2.06 (1.49 to 3.01) | 2.58 (1.79 to 3.86) | 2.14 (1.47 to 3.20) |
| RHC × 1 | 1 | 2.78 (1.07 to 7.55) | 1.91 (0.75 to 4.96) | 2.40 (1.02 to 5.78) | 1.97 (0.75 to 5.21) |
| RMP × 1 | 1 | 2.61 (0.82 to 8.75) | 1.80 (0.57 to 5.57) | 2.20 (0.72 to 6.51) | 1.84 (0.56 to 5.76) |
| RBDP × 1 | 4 | 7.61 (3.49 to 17.35) | 3.56 (1.89 to 6.67) | 5.10 (2.69 to 9.79) | 3.62 (1.88 to 6.87) |
| R5ASA × 2 | 7 | 6.89 (3.79 to 13.04) | 4.19 (2.93 to 6.10) | 5.98 (3.98 to 9.13) | 4.12 (2.87 to 6.01) |
| R5ASA × 4 | 4 | 5.72 (3.07 to 11.23) | 4.82 (3.18 to 7.87) | 6.70 (4.33 to 11.03) | 4.59 (3.00 to 7.63) |
| RPRED × 1.2 | 1 | 6.07 (1.76 to 21.59) | 2.35 (1.40 to 4.00) | 3.12 (1.83 to 5.33) | 2.37 (1.39 to 4.07) |

| Regimen (component × dose in standard doses) | Trials | Split-node NMA, odds ratio | Emax DR-CNMA, odds ratio | Emax DR-CNMA + interactions, odds ratio | Model average, odds ratio |
|---|---|---|---|---|---|
| OBDP × 1 | 1 | 2.36 (0.88 to 6.67) | 2.44 (1.18 to 5.06) | 2.23 (0.91 to 5.42) | 2.47 (1.17 to 5.31) |
| OMES × 1 | 13 | 2.31 (1.56 to 3.56) | 2.27 (1.65 to 3.16) | 2.25 (1.68 to 3.09) | 2.34 (1.68 to 3.31) |
| OMES × 1.33 | 2 | 0.76 (0.00 to 4281.69) | 2.54 (1.81 to 3.59) | 2.51 (1.83 to 3.48) | 2.53 (1.80 to 3.61) |
| RPRED × 1.6 | 1 | 1.09 (0.00 to 6118.08) | 2.59 (1.45 to 4.84) | 3.50 (1.95 to 6.56) | 2.54 (1.43 to 4.66) |
| OMES × 0.5 | 1 | – | 1.74 (1.35 to 2.42) | 1.75 (1.37 to 2.40) | 1.91 (1.36 to 3.13) |
| OMES × 2 | 11 | 2.72 (1.82 to 4.22) | 2.95 (2.02 to 4.40) | 2.90 (2.02 to 4.16) | 2.82 (1.90 to 4.28) |
| RPRED × 1.25 | 2 | 0.85 (0.21 to 3.32) | 2.38 (1.41 to 4.09) | 3.17 (1.85 to 5.48) | 2.40 (1.40 to 4.13) |
| RPRED × 1 | 1 | 4.77 (1.58 to 14.83) | 2.20 (1.36 to 3.61) | 2.88 (1.74 to 4.80) | 2.27 (1.36 to 3.85) |
| OBUD × 1 | 4 | 2.83 (1.64 to 4.98) | 2.19 (1.36 to 3.68) | 2.15 (1.38 to 3.40) | 2.18 (1.33 to 3.69) |
| OMES × 1.25 | 3 | 4.92 (2.03 to 12.06) | 2.48 (1.77 to 3.49) | 2.45 (1.80 to 3.39) | 2.49 (1.77 to 3.54) |
| OMES × 0.938 | 3 | 1.66 (0.83 to 3.39) | 2.21 (1.62 to 3.07) | 2.20 (1.64 to 3.02) | 2.30 (1.65 to 3.28) |
| OMES × 1.67 | 3 | 2.58 (0.69 to 10.00) | 2.77 (1.93 to 4.01) | 2.72 (1.95 to 3.82) | 2.69 (1.86 to 3.96) |
| OMES × 1.5 | 3 | 2.40 (1.30 to 4.71) | 2.66 (1.87 to 3.80) | 2.62 (1.89 to 3.65) | 2.62 (1.83 to 3.77) |
| OOLZ × 1.5 | 1 | 5.67 (1.60 to 20.22) | 2.74 (1.01 to 7.52) | 2.72 (1.12 to 6.81) | 2.74 (0.96 to 7.71) |
| OMES × 0.625 | 3 | 2.39 (0.78 to 7.38) | 1.89 (1.43 to 2.62) | 1.89 (1.45 to 2.60) | 2.04 (1.45 to 3.15) |
| OMES × 1.88 | 1 | 2.92 (0.89 to 9.69) | 2.89 (1.99 to 4.24) | 2.83 (2.00 to 4.03) | 2.77 (1.88 to 4.16) |
| RBUD × 2 | 6 | 3.23 (2.06 to 5.27) | 2.63 (1.74 to 4.17) | 3.18 (2.15 to 4.85) | 2.53 (1.63 to 4.03) |
| R5ASA × 1 + RBUD × 1 | 1 | 3.96 (1.78 to 9.82) | 7.00 (4.02 to 12.72) | 3.58 (1.67 to 7.96) | 7.50 (4.08 to 14.74) |
| RPRED × 0.8 | 2 | 2.83 (1.05 to 7.83) | 2.03 (1.31 to 3.28) | 2.61 (1.64 to 4.30) | 2.14 (1.32 to 3.66) |

| Regimen (component × dose in standard doses) | Trials | Split-node NMA, odds ratio | Emax DR-CNMA, odds ratio | Emax DR-CNMA + interactions, odds ratio | Model average, odds ratio |
|---|---|---|---|---|---|
| RPRED × 0.4 | 1 | 15.78 (2.69 to 134.65) | 1.60 (1.19 to 2.55) | 1.93 (1.35 to 3.24) | 1.78 (1.19 to 3.47) |
| OBAL × 0.333 | 1 | 2.56 (0.66 to 9.90) | 1.53 (1.07 to 2.58) | 1.53 (1.10 to 2.53) | 1.69 (1.08 to 3.93) |
| OBAL × 1 | 2 | 3.19 (0.99 to 10.14) | 2.31 (1.15 to 4.71) | 2.30 (1.22 to 4.42) | 2.34 (1.17 to 4.78) |
| RBUD × 1.15 | 1 | 0.52 (0.09 to 2.82) | 2.17 (1.55 to 3.17) | 2.70 (1.87 to 4.01) | 2.21 (1.51 to 3.30) |
| OSSZ × 1 | 3 | 2.12 (0.62 to 7.05) | 1.44 (0.69 to 3.02) | 1.46 (0.73 to 2.92) | 1.54 (0.72 to 3.25) |
| OMES × 1.67 + R5ASA × 1 | 1 | 6.26 (1.11 to 35.33) | 9.35 (5.75 to 15.59) | 5.71 (2.43 to 13.28) | 9.49 (5.74 to 15.82) |
| R5ASA × 2 + RBDP × 1 | 1 | 17.79 (4.03 to 82.77) | 14.94 (6.34 to 35.08) | 14.78 (3.71 to 60.25) | 14.89 (6.22 to 35.66) |
| R4ASA × 1 | 1 | 5.46 (0.95 to 33.80) | 3.35 (0.75 to 14.57) | 4.24 (0.99 to 17.21) | 3.49 (0.77 to 15.80) |
| OSSZ × 0.667 | 1 | 0.78 (0.13 to 3.76) | 1.34 (0.74 to 2.46) | 1.35 (0.78 to 2.39) | 1.44 (0.75 to 2.96) |
| OMES × 0.333 | 1 | 1.28 (0.28 to 5.79) | 1.52 (1.24 to 2.11) | 1.53 (1.25 to 2.09) | 1.69 (1.24 to 3.12) |
| OMES × 1.33 + OBDP × 1 | 1 | 2.06 (0.00 to 12227.33) | 6.20 (2.62 to 14.96) | 6.73 (2.51 to 18.71) | 6.29 (2.58 to 15.54) |
| OBUD × 0.667 | 2 | 1.89 (0.94 to 3.90) | 1.87 (1.27 to 2.86) | 1.84 (1.29 to 2.73) | 1.94 (1.27 to 3.20) |
| OBAL × 0.978 | 1 | 2.14 (0.86 to 5.39) | 2.28 (1.15 to 4.64) | 2.28 (1.22 to 4.37) | 2.33 (1.17 to 4.75) |
| OMES × 0.667 | 2 | 1.99 (0.63 to 5.93) | 1.94 (1.46 to 2.69) | 1.94 (1.48 to 2.67) | 2.08 (1.48 to 3.17) |
| OMES × 0.833 + R5ASA × 2 | 1 | 3.95 (0.68 to 24.80) | 8.85 (5.55 to 14.53) | 5.37 (2.39 to 12.31) | 9.19 (5.64 to 15.51) |
| OOLZ × 1 | 0 | – | 2.30 (1.01 to 5.46) | 2.31 (1.10 to 5.11) | 2.41 (0.97 to 6.21) |

**Table S22.** Clinical response: fit of the models.

| Model | Residual deviance | $p_D$ | DIC | $\tau$ (95% CrI) |
| --- | --- | --- | --- | --- |
| Split-node NMA | 141.2 | 111.5 | 252.6 | 0.17 (0.01 to 0.37) |
| Dose-ignoring CNMA | 156.2 | 102.6 | 258.7 | 0.39 (0.23 to 0.57) |
| DR-NMA without components | 155.5 | 88.6 | 244.1 | 0.16 (0.01 to 0.34) |
| Linear DR-CNMA | 164.0 | 99.2 | 263.2 | 0.33 (0.16 to 0.53) |
| Emax DR-CNMA | 160.4 | 88.8 | 249.2 | 0.20 (0.02 to 0.38) |
| Sigmoid Emax DR-CNMA | 160.5 | 89.2 | 249.7 | 0.20 (0.02 to 0.39) |
| Emax DR-CNMA + interactions | 152.9 | 87.5 | 240.4 | 0.15 (0.01 to 0.34) |
| Emax DR-CNMA, exchangeable shape | 162.0 | 88.7 | 250.7 | 0.19 (0.01 to 0.39) |
| Class Emax DR-CNMA | 160.3 | 83.0 | 243.3 | 0.21 (0.02 to 0.40) |
| Class Emax DR-CNMA + interactions | 155.5 | 79.4 | 234.9 | 0.15 (0.01 to 0.33) |

**Table S23.** Clinical response: odds ratios at the standard dose, and interaction estimates.

| Component | Standard dose | Arms | Dose levels | Dose range (standard doses) | Odds ratio of response at the standard dose, Emax DR-CNMA (95% CrI) | $\kappa$ (95% CrI) | Posterior contraction of $\log \kappa$ | Odds ratio of response at the standard dose, sigmoid Emax DR-CNMA (95% CrI) |
| --- | --- | --- | --- | --- | --- | --- | --- | --- |
| Oral mesalazine | 2.4 g | 43 | 12 | 0.33 to 2 | 2.41 (1.95 to 3.08) | 1.80 (0.65 to 6.01) | 0.69 | 2.43 (1.92 to 3.15) |
| Oral sulfasalazine | 3 g | 6 | 3 | 0.67 to 1.7 | 1.71 (0.91 to 3.20) | 1.26 (0.17 to 8.62) | 0.03 | 1.71 (0.91 to 3.15) |

| Component | Standard dose | Arms | Dose levels | Dose range (standard doses) | Odds ratio of response at the standard dose, Emax DR-CNMA (95% CrI) | $\kappa$ (95% CrI) | Posterior contraction of $\log \kappa$ | Odds ratio of response at the standard dose, sigmoid Emax DR-CNMA (95% CrI) |
| --- | --- | --- | --- | --- | --- | --- | --- | --- |
| Oral olsalazine | 2 g | 11 | 4 | 0.38 to 1.5 | 2.03 (1.22 to 3.40) | 0.89 (0.14 to 6.08) | 0.06 | 2.02 (1.24 to 3.39) |
| Oral balsalazide | 6.75 g | 3 | 3 | 0.33 to 1 | 2.35 (1.34 to 4.28) | 1.15 (0.18 to 7.54) | 0.10 | 2.35 (1.31 to 4.34) |
| Rectal 5-aminosalicylic acid | 1 g | 24 | 4 | 1 to 4 | 3.51 (2.38 to 5.25) | 0.60 (0.14 to 1.90) | 0.55 | 3.51 (2.39 to 5.26) |
| Rectal 4-aminosalicylic acid | 2 g | 3 | 1 | 1 to 1 | 5.58 (2.23 to 14.26) | 1.00 (0.14 to 6.99) | 0.03 | 5.58 (2.22 to 14.38) |
| Rectal sulfasalazine | 3 g | 1 | 1 | 1 to 1 | 11.76 (2.55 to 66.01) | 0.99 (0.14 to 7.13) | 0.01 | 12.25 (2.56 to 70.34) |
| Oral budesonide | 9 mg | 7 | 2 | 0.67 to 1 | 1.45 (1.08 to 1.96) | 1.15 (0.16 to 7.66) | 0.04 | 1.45 (1.07 to 1.99) |
| Oral beclometasone dipropionate | 5 mg | 2 | 1 | 1 to 1 | 2.99 (1.64 to 5.61) | 1.01 (0.15 to 7.18) | 0.00 | 3.01 (1.62 to 5.72) |
| Rectal budesonide | 2 mg | 10 | 3 | 1 to 2 | 2.72 (1.61 to 4.73) | 0.93 (0.18 to 4.63) | 0.35 | 2.72 (1.61 to 4.68) |
| Rectal beclometasone dipropionate | 3 mg | 6 | 2 | 0.33 to 1 | 2.49 (1.29 to 4.76) | 1.22 (0.18 to 8.10) | 0.05 | 2.48 (1.30 to 4.75) |
| Rectal prednisolone | 25 mg | 9 | 5 | 0.4 to 1.2 | 2.79 (1.63 to 4.79) | 0.68 (0.10 to 5.02) | 0.00 | 2.78 (1.62 to 4.81) |

| Component | Standard dose | Arms | Dose levels | Dose range (standard doses) | Odds ratio of response at the standard dose, Emax DR-CNMA (95% CrI) | $\kappa$ (95% CrI) | Posterior contraction of $\log \kappa$ | Odds ratio of response at the standard dose, sigmoid Emax DR-CNMA (95% CrI) |
|---|---|---|---|---|---|---|---|---|
| Rectal methylprednisolone | 20 mg | 1 | 1 | 1 to 1 | 1.28 (0.43 to 3.86) | 1.00 (0.14 to 6.75) | 0.03 | 1.25 (0.42 to 3.72) |

| Model | Pair | Interaction, ratio of odds ratios (95% CrI) |
|---|---|---|
| Component model | OMES with R5ASA | 0.43 (0.17 to 1.13) |
| Component model | OMES with OBDP | 1.06 (0.34 to 3.34) |
| Component model | R5ASA with RBDP | 4.76 (0.54 to 94.57) |
| Component model | R5ASA with RBUD | 0.28 (0.12 to 0.68) |
| Class model | OASA with RASA | 0.35 (0.14 to 0.87) |
| Class model | OASA with OCS | 1.95 (0.83 to 4.72) |
| Class model | RASA with RCS | 0.30 (0.13 to 0.71) |

**Table S24.** Remission: interaction estimates as ratios of odds ratios. Values below 1 indicate that the combination is less effective than the product of the component odds ratios.

| Model | Pair | Interaction, ratio of odds ratios (95% CrI) |
|---|---|---|
| Component model | OMES with R5ASA | 0.43 (0.18 to 0.99) |
| Component model | OMES with OBDP | 1.21 (0.35 to 4.32) |
| Component model | R5ASA with RBDP | 0.49 (0.12 to 1.87) |
| Component model | R5ASA with RBUD | 0.28 (0.13 to 0.61) |
| Class model | OASA with RASA | 0.44 (0.19 to 0.99) |
| Class model | OASA with OCS | 1.24 (0.45 to 3.32) |
| Class model | RASA with RCS | 0.31 (0.16 to 0.61) |

### S5 Trials included in the lipid and ulcerative colitis networks

**Table S25.** Ulcerative colitis: eligible trials. “Final data from”: B, the two extractions agreed and the second extractor’s record was used; adjudicated, the record was settled by the third reviewer.

| Trial (first author, year, record) | Extent | Severity | Remission definition | Week | Final data from |
| --- | --- | --- | --- | --- | --- |
| Rachmilewitz-1989-309 | mixed/any | mild-to-moderate | clinical | 8 | B |
| Kruis-2022-788 | proctitis | mild-to-moderate | clinical | 8 | adjudicated |
| Kruis-2019-1042 | proctitis | mild-to-moderate | clinical | 8 | B |
| Naganuma-2017-1141 | mixed/any | mild-to-moderate | clinical+endoscopic | 6 | adjudicated |
| Dignass-2018-1149 | mixed/any | mild-to-moderate | clinical | 8 | B |
| D’Haens-2017-1227 | mixed/any | mild-to-moderate | clinical+endoscopic | 8 | B |
| Rubin-2017-1234 | mixed/any | mild-to-moderate | clinical+endoscopic | 8 | B |
| Naganuma-2016-1335 | proctosigmoiditis/left-sided | mild-to-moderate | clinical+endoscopic | 6 | B |
| Sun-2016-1352 | mixed/any | mild-to-moderate | clinical+endoscopic | 8 | B |
| Sandborn-2015-1431 | proctitis / proctosigmoiditis/left-sided | mild-to-moderate | clinical+endoscopic | 6 | B |
| Travis-2014-1525 | mixed/any | mild-to-moderate | clinical+endoscopic | 8 | adjudicated |
| Watanabe-2013-1569 | mixed/any | mild-to-moderate | endoscopic | 4 | B |
| Flourie-2013-1601 | mixed/any | mild-to-moderate | clinical+endoscopic | 8 | B |
| Feagan-2013-1611 | mixed/any | mild-to-moderate | clinical | 6 | B |
| Sandborn-2012-1670 | mixed/any | mild-to-moderate | clinical+endoscopic | 8 | adjudicated |
| Lamet-2011-1786 | proctitis | mild-to-moderate | clinical+endoscopic | 6 | adjudicated |
| Gross-2011-1800 | proctosigmoiditis/left-sided | mild-to-moderate | clinical | 8 | B |
| Hiwatashi-2011-1807 | mixed/any | moderate | clinical+endoscopic | 8 | B |

| Trial (first author, year, record) | Extent | Severity | Remission definition | Week | Final data from |
|---|---|---|---|---|---|
| Hartmann-2010-1873 | proctosigmoiditis/left-sided | mild-to-moderate | clinical | 8 | B |
| D’Haens-2010-1877 | proctosigmoiditis/left-sided | moderate | clinical | 4 | adjudicated |
| Andus-2010-1915 | proctitis | mild-to-moderate | clinical+endoscopic | 6 | B |
| Ito-2010-1918 | mixed/any | mild-to-moderate | clinical+endoscopic | 8 | B |
| Scherl-2009-1940 | mixed/any | mild-to-moderate | clinical | 8 | B |
| Kruis-2009-1945 | mixed/any | mild-to-moderate | clinical | 8 | adjudicated |
| Sandborn-2009-1972 | mixed/any | moderate | clinical+endoscopic | 6 | adjudicated |
| Cortot-2008-2095 | proctitis / proctosigmoiditis/left-sided | mild-to-moderate | clinical | 4 | B |
| Kamm-2007-2107 | mixed/any | mild-to-moderate | clinical+endoscopic | 8 | adjudicated |
| Biancone-2007-2117 | proctosigmoiditis/left-sided | mild-to-moderate | clinical+endoscopic | 8 | adjudicated |
| Hanauer-2007-2141 | mixed/any | mild-to-moderate | clinical+endoscopic | 6 | adjudicated |
| Lichtenstein-2007-2151 | mixed/any | mild-to-moderate | clinical+endoscopic | 8 | adjudicated |
| Eliakim-2007-2158 | proctitis / proctosigmoiditis/left-sided | mild-to-moderate | clinical | 6 | B |
| Gibson-2006-2189 | mixed/any | mild-to-moderate | clinical | 8 | adjudicated |
| D’Haens-2006-2194 | mixed/any | mild-to-moderate | clinical+endoscopic | 8 | B |
| Gross-2006-2197 | proctosigmoiditis/left-sided | mild-to-moderate | clinical | 4 | adjudicated |
| Gionchetti-2005-2208 | proctosigmoiditis/left-sided | mild-to-moderate | clinical+endoscopic | 6 | B |

| Trial (first author, year, record) | Extent | Severity | Remission definition | Week | Final data from |
| --- | --- | --- | --- | --- | --- |
| Marakhouski-2005-2214 | mixed/any | mild-to-moderate | clinical | 8 | B |
| Hanauer-2005-2217 | mixed/any | moderate | clinical+endoscopic | 6 | B |
| Forbes-2005-2244 | mixed/any | mild-to-moderate | clinical | 8 | B |
| Marteau-2005-2260 | extensive | mild-to-moderate | clinical+endoscopic | 8 | B |
| Raedler-2004-2300 | mixed/any | mild-to-moderate | clinical | 8 | B |
| Campieri-2003-2324 | mixed/any | mild-to-moderate | clinical+endoscopic | 4 | B |
| Kruis-2003-2342 | mixed/any | mild-to-moderate | clinical | 8 | adjudicated |
| Bar-Meir-2003-2343 | proctosigmoiditis/left-sided | other | clinical+endoscopic | 8 | adjudicated |
| Lindgren-2002-2359 | proctosigmoiditis/left-sided | other | clinical+endoscopic | 8 | adjudicated |
| Rizzello-2002-2360 | mixed/any | mild-to-moderate | clinical+endoscopic | 4 | adjudicated |
| Malchow-2002-2365 | proctosigmoiditis/left-sided | mild-to-moderate | clinical | 4 | B |
| Farup-2001-2370 | mixed/any | mild-to-moderate | clinical+endoscopic | 8 | B |
| Mansfield-2002-2392 | mixed/any | mild-to-moderate | clinical+endoscopic | 8 | B |
| Vecchi-2001-2407 | mixed/any | mild-to-moderate | clinical | 6 | B |
| Rufle-2000-2428 | mixed/any | mild-to-moderate | clinical | 4 | B |
| Pokrotnieks-2000-2439 | mixed/any | mild-to-moderate | clinical | 6 | B |
| Gionchetti-1997-2465 | proctitis | mild-to-moderate | clinical | 4 | B |
| Mulder-1996-2469 | proctitis | other | endoscopic | 4 | B |

| Trial (first author, year, record) | Extent | Severity | Remission definition | Week | Final data from |
| --- | --- | --- | --- | --- | --- |
| Gionchetti-1999-2482 | proctosigmoiditis/left-sided | mild-to-moderate | clinical | 4 | adjudicated |
| Campieri-1998-2500 | proctosigmoiditis/left-sided | other | clinical+endoscopic | 4 | B |
| Kruis-1998-2505 | mixed/any | mild-to-moderate | endoscopic | 12 | B |
| Lee-1996-2545 | proctosigmoiditis/left-sided | other | clinical | 4 | adjudicated |
| Lémann-1995-2595 | proctosigmoiditis/left-sided | other | clinical | 4 | B |
| Löfberg-1994-2601 | proctosigmoiditis/left-sided | other | clinical+endoscopic | 8 | adjudicated |
| BianchiPorro-1994-2614 | proctosigmoiditis/left-sided | mild-to-moderate | clinical | 4 | B |
| Campieri-1993-2625 | proctosigmoiditis/left-sided | mild-to-moderate | clinical | 3 | adjudicated |
| Cobden-1991-2645 | proctosigmoiditis/left-sided | mild-to-moderate | endoscopic | 4 | adjudicated |
| Willoughby-1988-2651 | mixed/any | mild-to-moderate | other | 5 | B |
| Ewe-1988-2653 | mixed/any | mild-to-moderate | other | | adjudicated |
| Hetzel-1988-2654 | proctosigmoiditis/left-sided | mild-to-moderate | other | | adjudicated |
| Meyers-1988-2655 | mixed/any | mild-to-moderate | clinical | 3 | adjudicated |
| Sharma-1992-2670 | proctosigmoiditis/left-sided | other | other | | adjudicated |
| O’Donnell-1992-2674 | proctosigmoiditis/left-sided | other | clinical | 6 | adjudicated |

| Trial (first author, year, record) | Extent | Severity | Remission definition | Week | Final data from |
| --- | --- | --- | --- | --- | --- |
| Campieri-1991-2679 | proctosigmoiditis/left-sided | mild-to-moderate | clinical | 4 | B |
| Sninsky-1991-2684 | mixed/any | mild-to-moderate | clinical+endoscopic | 6 | adjudicated |
| Campieri-1990-2694 | proctosigmoiditis/left-sided | mild-to-moderate | clinical | 4 | B |
| Feurle-1989-2700 | mixed/any | mild-to-moderate | | | adjudicated |
| Rao-1989-2705 | proctosigmoiditis/left-sided | mild-to-moderate | clinical | 4 | B |
| Riley-1988-2711 | mixed/any | mild-to-moderate | clinical | 4 | B |
| vanderHeide-1988-2719 | proctitis | other | other | | B |
| Danielsson-1987-2729 | proctosigmoiditis/left-sided | other | endoscopic | 4 | adjudicated |
| Schroeder-1987-2732 | mixed/any | mild-to-moderate | clinical+endoscopic | 6 | B |
| Danish5-ASAGroup-1987-2739 | proctosigmoiditis/left-sided | mild-to-moderate | clinical+endoscopic | 4 | B |
| Sutherland-1987-2742 | mixed/any | mild-to-moderate | other | | B |
| Selby-1985-2756 | proctosigmoiditis/left-sided | mild | | | adjudicated |
| Campieri-1984-2764 | proctosigmoiditis/left-sided | mild-to-moderate | | | adjudicated |
| Palmer-1981-2781 | mixed/any | other | other | | B |
| Ruddell-1980-2787 | proctosigmoiditis/left-sided | other | other | | B |
| Marteau-2000-3579 | proctitis | mild-to-moderate | endoscopic | 2 | adjudicated |

| Trial (first author, year, record) | Extent | Severity | Remission definition | Week | Final data from |
|---|---|---|---|---|---|
| Ogata-2018-3885 | mixed/any | mild-to-moderate | clinical+endoscopic | 8 | B |
| Ogata-2017-3913 | mixed/any | mild-to-moderate | clinical+endoscopic | 8 | B |
| Suzuki-2016-3924 | mixed/any | moderate | clinical+endoscopic | 8 | B |
| Dick-1964-4055 | mixed/any | mild-to-moderate | | | adjudicated |
| Kondo-1988-4201 | mixed/any | mild-to-moderate | | | adjudicated |
| Campieri-1988-5040 | proctosigmoiditis/left-sided | mild-to-moderate | clinical | 4 | B |
| Levine-2002-5047 | mixed/any | mild-to-moderate | clinical+endoscopic | 8 | B |
| Maier-1985-5084 | mixed/any | other | endoscopic | 8 | B |
| Lennard-Jones-1962-5118 | proctitis | mild-to-moderate | clinical | 3 | B |

**Table S26.** LDL cholesterol: eligible trials.

| Trial (first author, year, record) | Blinding | Background statin | Week | Statistic | Final data from |
|---|---|---|---|---|---|
| Catapano-2026-110 | double-blind | mixed | 8 | mean | agreed (A+B) |
| Verma-2026-318 | unclear | none | 12 | mean | agreed (A+B) |
| Kang-2026-1359 | open-label | none | 6 | LS mean | agreed (A+B) |
| Venkataraman-2025-1507 | open-label | none | 6 | mean | agreed (A+B) |
| Ki-2025-1515 | double-blind | none | 8 | mean | agreed (A+B) |
| Kim-2025-1528 | double-blind | none | 8 | mean | agreed (A+B) |
| Yamashita-2025-1534 | double-blind | mixed | 12 | LS mean | agreed (A+B) |
| Ji-2025-1682 | double-blind | none | 12 | LS mean | adjudicated |

| Trial (first author, year, record) | Blinding | Background statin | Week | Statistic | Final data from |
| --- | --- | --- | --- | --- | --- |
| Yamashita-2025-1692 | double-blind | mixed | 12 | LS mean | agreed (A+B) |
| Choi-2025-1853 | open-label | none | 12 | LS mean | agreed (A+B) |
| Han-2024-2107 | unclear | none | 12 | mean | agreed (A+B) |
| Jung-2023-2511 | open-label | none | 8 | mean | agreed (A+B) |
| Hong-2023-2526 | open-label | none | 12.9 | mean | agreed (A+B) |
| Su-2023-2530 | double-blind | none | 8 | LS mean | agreed (A+B) |
| Choi-2023-2541 | open-label | none | 12 | LS mean | agreed (A+B) |
| Lee-2023-2599 | double-blind | none | 8 | LS mean | agreed (A+B) |
| Sahebkar-2023-2611 | single-blind | none | 12 | mean | agreed (A+B) |
| Gorji-2023-2626 | open-label | none | 8 | mean | agreed (A+B) |
| Anusha-2023-2647 | double-blind | none | 4 | mean | agreed (A+B) |
| Tsujita-2023-2694 | double-blind | none | 12 | LS mean | adjudicated |
| Qian-2022-2892 | double-blind | none | 12 | LS mean | agreed (A+B) |
| Ward-2022-2904 | double-blind | none | 8 | mean | agreed (A+B) |
| Wu-2022-3068 | open-label | none | 4 | mean | agreed (A+B) |
| Jeong-2022-3073 | double-blind | none | 8 | LS mean | adjudicated |
| Ebid-2022-3078 | open-label | none | 12 | mean | agreed (A+B) |
| Pinto-2021-3243 | unclear | none | 4.3 | median | adjudicated |
| Kim-2021-3261 | open-label | none | 12 | mean | agreed (A+B) |
| Darban-2021-3303 | single-blind | none | 8.7 | mean | agreed (A+B) |
| Rubino-2021-3390 | double-blind | none | 6 | LS mean | agreed (A+B) |

| Trial (first author, year, record) | Blinding | Background statin | Week | Statistic | Final data from |
| --- | --- | --- | --- | --- | --- |
| Xue-2020-3579 | unclear | none | 8 | mean | agreed (A+B) |
| Santovito-2019-3597 | unclear | none | 12 | mean | agreed (A+B) |
| Lee-2020-3608 | open-label | none | 8 | LS mean | agreed (A+B) |
| Ballantyne-2019-3626 | double-blind | mixed | 12 | LS mean | agreed (A+B) |
| Kim-2020-3715 | double-blind | none | 8 | mean | agreed (A+B) |
| Vattimo-2020-3762 | open-label | none | 4 | LS mean | agreed (A+B) |
| Laufs-2019-3926 | double-blind | mixed | 12 | LS mean | adjudicated |
| Hong-2019-3932 | double-blind | none | 8 | mean | agreed (A+B) |
| Lalwani-2019-4008 | double-blind | fixed (part of regimen) | 4 | LS mean | agreed (A+B) |
| Cho-2019-4028 | double-blind | none | 8 | mean | adjudicated |
| Hwang-2019-4038 | open-label | none | 6 | mean | agreed (A+B) |
| Goldberg-2019-4051 | double-blind | mixed | 12 | LS mean | agreed (A+B) |
| Ray-2019-4063 | double-blind | mixed | 12 | LS mean | agreed (A+B) |
| El-Tamalawy-2017-4224 | unclear | fixed (part of regimen) | 12 | mean | agreed (A+B) |
| Hong-2018-4263 | double-blind | none | 8 | mean | adjudicated |
| Kim-2018-4290 | double-blind | none | 8 | mean | agreed (A+B) |
| Agrawal-2018-4293 | open-label | none | 13 | mean | adjudicated |
| Zhao-2017-4305 | double-blind | none | 6 | LS mean | adjudicated |
| Mostafa-2018-4372 | unclear | none | 12 | median | adjudicated |
| Wu-2018-4373 | open-label | none | 12 | mean | agreed (A+B) |

| Trial (first author, year, record) | Blinding | Background statin | Week | Statistic | Final data from |
| --- | --- | --- | --- | --- | --- |
| Oh-2018-4413 | double-blind | none | 8 | LS mean | agreed (A+B) |
| Yang-2016-4543 | double-blind | none | 8 | mean | agreed (A+B) |
| Zhao-2017-4545 | unclear | none | 8 | mean | agreed (A+B) |
| Lee-2017-4591 | open-label | none | 8 | median | adjudicated |
| Yokote-2017-4613 | double-blind (ezetimibe arm open-label) | mixed | 12 | LS mean (placebo, MMRM) / mean (ezetimibe, unadjusted) | agreed (A+B) |
| Ren-2017-4661 | unclear | none | 13 | mean | agreed (A+B) |
| Nicholls-2017-4664 | double-blind | fixed (part of regimen) | 13 | LS mean | agreed (A+B) |
| Lin-2017-4693 | double-blind | none | 6 | mean | adjudicated |
| Liu-2017-4701 | unclear | none | 12 | mean | adjudicated |
| Hong-2017-4707 | unclear | none | 4 | mean | agreed (A+B) |
| Ran-2017-4722 | open-label | none | 12 | mean | agreed (A+B) |
| Ghanim-2017-4731 | double-blind | none | 6 | mean | agreed (A+B) |
| Gavazzoni-2017-4747 | open-label | none | 4.3 | mean | agreed (A+B) |
| Ueda-2017-4767 | open-label | none | 4 | mean | agreed (A+B) |
| Joshi-2017-4771 | unclear | none | 12 | mean | agreed (A+B) |
| Pytel-2015-4901 | unclear | none | 4 | mean | agreed (A+B) |
| Garcia-2016-4925 | double-blind | none | 8 | mean | agreed (A+B) |
| Kim-2016-4930 | double-blind | none | 8 | LS mean | agreed (A+B) |

| Trial (first author, year, record) | Blinding | Background statin | Week | Statistic | Final data from |
|---|---|---|---|---|---|
| Ballantyne-2016-4947 | double-blind | mixed | 12 | LS mean | agreed (A+B) |
| Farnier-2016-4965 | double-blind | fixed (part of regimen) | 12 | LS mean | agreed (A+B) |
| Hernandez-Mijares-2016-4983 | unclear | none | 4 | mean | agreed (A+B) |
| Lee-2016-4988 | open-label | none | 12 | mean | adjudicated |
| Park-2016-4998 | double-blind | none | 8 | LS mean | adjudicated |
| Wongprikorn-2016-5018 | double-blind | none | 12 | mean | agreed (A+B) |
| Kim-2016-5035 | double-blind | none | 8 | LS mean | agreed (A+B) |
| Liu-2016-5110 | unclear | none | 12 | mean | adjudicated |
| Saeedi-2015-5289 | open-label | fixed (part of regimen) | 12 | mean | adjudicated |
| Aydin-2015-5319 | unclear | none | 4 | mean | agreed (A+B) |
| Foucher-2015-5386 | double-blind | none | 12 | mean | agreed (A+B) |
| Bays-2015-5391 | double-blind | fixed (part of regimen) | 12 | LS mean | agreed (A+B) |
| Ballantyne-2014-5603 | open-label | none | 12 | mean | agreed (A+B) |
| Arshad-2014-5609 | open-label | none | 6 | mean | adjudicated |
| Lin-2014-5614 | double-blind | none | 12 | mean | agreed (A+B) |
| Yi-2014-5629 | double-blind | none | 8 | mean | agreed (A+B) |
| Goyal-2014-5633 | double-blind | none | 12 | mean | agreed (A+B) |

| Trial (first author, year, record) | Blinding | Background statin | Week | Statistic | Final data from |
| --- | --- | --- | --- | --- | --- |
| Robinson-2014-5661 | double-blind | fixed (part of regimen) | 12 | LS mean | agreed (A+B) |
| Ghia-2014-5721 | open-label | none | 12 | mean | adjudicated |
| Sponseller-2014-5750 | double-blind | none | 12 | median | adjudicated |
| Teramoto-2014-5763 | double-blind | none | 12 | LS mean | agreed (A+B) |
| Deharo-2014-5769 | open-label | none | 4 | mean | agreed (A+B) |
| Xu-2014-5783 | open-label | none | 8 | mean | agreed (A+B) |
| Sadeghi-2014-5784 | double-blind | none | 12 | mean | agreed (A+B) |
| Lewandowski-2014-5789 | double-blind | none | 6 | mean | agreed (A+B) |
| Gliozzi-2013-5889 | open-label | none | 4.3 | mean | agreed (A+B) |
| Rosen-2013-5893 | double-blind | none | 6 | LS mean | adjudicated |
| Barbosa-2013-5898 | open-label | none | 4 | median | agreed (A+B) |
| Padhy-2013-5907 | double-blind | mixed | 4 | mean | agreed (A+B) |
| Yamazaki-2013-5919 | open-label | fixed (part of regimen) | 12 | mean | agreed (A+B) |
| Teramoto-2013-5927 | double-blind | none | 8 | LS mean | agreed (A+B) |
| Liberopoulos-2013-5928 | open-label | none | 12 | mean | agreed (A+B) |
| Talavera-2013-5939 | double-blind | none | 8 | median | agreed (A+B) |
| Lee-2013-5941 | open-label | none | 12 | mean | agreed (A+B) |
| Stender-2013-5961 | double-blind | none | 12 | mean | agreed (A+B) |
| Torimoto-2013-5975 | open-label | none | 12 | mean | agreed (A+B) |

| Trial (first author, year, record) | Blinding | Background statin | Week | Statistic | Final data from |
|---|---|---|---|---|---|
| Matsue-2013-5976 | open-label | fixed (part of regimen) | 12 | mean | agreed (A+B) |
| Liu-2013-5992 | unclear | none | 8 | mean | agreed (A+B) |
| Grigore-2013-5996 | open-label | none | 6 | mean | agreed (A+B) |
| Bays-2013-5998 | double-blind | none | 6 | LS mean | agreed (A+B) |
| Kim-2013-5999 | double-blind | none | 8 | mean | agreed (A+B) |
| Chen-2013-6009 | double-blind | none | 12 | LS mean | agreed (A+B) |
| Guo-2013-6022 | open-label | none | 8 | mean | agreed (A+B) |
| Chang-2013-6036 | open-label | none | 12 | LS mean | agreed (A+B) |
| Rifaie-2012-6146 | single-blind | none | 6 | mean | agreed (A+B) |
| Murrow-2012-6148 | double-blind | none | 12 | mean | agreed (A+B) |
| Teramoto-2012-6153 | open-label | none | 12 | LS mean | adjudicated |
| Moutzouri-2012-6156 | open-label | none | 12 | mean | agreed (A+B) |
| Igase-2012-6182 | open-label | none | 13 | mean | agreed (A+B) |
| Vladimirova-Kitova-2012-6185 | unclear | none | 4 | mean | adjudicated |
| Ling-2012-6186 | double-blind | none | 6 | LS mean | agreed (A+B) |
| Krysiak-2012-6205 | double-blind | none | 13 | mean | adjudicated |
| Li-2012-6207 | open-label | none | 6 | mean | agreed (A+B) |
| Liu-2012-6217 | double-blind | none | 4 | mean | agreed (A+B) |
| Krysiak-2012-6233 | double-blind | none | 12 | mean | agreed (A+B) |
| Rudofsky-2012-6248 | double-blind | none | 8 | median | agreed (A+B) |

| Trial (first author, year, record) | Blinding | Background statin | Week | Statistic | Final data from |
| --- | --- | --- | --- | --- | --- |
| Han-2012-6259 | open-label | none | 4 | mean | agreed (A+B) |
| Kasmas-2012-6273 | open-label | none | 12 | mean | agreed (A+B) |
| Kawashiri-2012-6289 | open-label | none | 8 | mean | adjudicated |
| Lee-2012-6291 | open-label | none | 8 | mean | agreed (A+B) |
| Pesaro-2012-6302 | double-blind | fixed (part of regimen) | 6 | mean | agreed (A+B) |
| Hernndez-Mijares-2012-6314 | unclear | none | 4 | mean | agreed (A+B) |
| Kawagoe-2011-6432 | unclear | none | 10 | mean | agreed (A+B) |
| Lee-2011-6457 | open-label | none | 8 | mean | agreed (A+B) |
| Moutzouri-2011-6468 | open-label | none | 12 | mean | agreed (A+B) |
| Yunoki-2011-6500 | open-label | none | 4 | mean | agreed (A+B) |
| Potena-2011-6504 | open-label | none | 9 | mean | adjudicated |
| Demir-2011-6513 | open-label | none | 11 | mean | agreed (A+B) |
| Okada-2011-6527 | open-label | fixed (part of regimen) | 12 | mean | adjudicated |
| Cho-2011-6535 | open-label | none | 6 | mean | agreed (A+B) |
| Ramos-2011-6540 | open-label | none | 12 | mean | agreed (A+B) |
| Hernndez-2011-6545 | double-blind | none | 12 | mean | agreed (A+B) |
| Dawson-2011-6553 | double-blind | fixed (part of regimen) | 4.6 | mean | agreed (A+B) |
| Bays-2011-6557 | double-blind | fixed (part of regimen) | 6 | LS mean | adjudicated |

| Trial (first author, year, record) | Blinding | Background statin | Week | Statistic | Final data from |
| --- | --- | --- | --- | --- | --- |
| Kostapanos-2011-6573 | open-label | none | 12 | mean | agreed (A+B) |
| Gumprecht-2011-6576 | double-blind | none | 4 | mean | adjudicated |
| Azar-2011-6585 | double-blind | fixed (part of regimen) | 8 | mean | adjudicated |
| Yanagi-2011-6589 | open-label | none | 12 | mean | agreed (A+B) |
| Park-2010-6707 | open-label | none | 6 | mean | agreed (A+B) |
| Averna-2010-6710 | double-blind | none | 6 | mean | agreed (A+B) |
| Lablanche-2010-6714 | double-blind | none | 13 | mean | adjudicated |
| Sansanayudh-2010-6717 | open-label | none | 8 | mean | agreed (A+B) |
| Kater-2010-6748 | open-label | none | 12 | mean | agreed (A+B) |
| Foody-2010-6775 | double-blind | none | 12 | LS mean | agreed (A+B) |
| Stojakovic-2010-6810 | single-blind | none | 12 | LS mean | agreed (A+B) |
| Ruggenenti-2010-6857 | double-blind | fixed (part of regimen) | 8 | mean | agreed (A+B) |
| Zieve-2010-6859 | double-blind | fixed (part of regimen) | 6 | LS mean | agreed (A+B) |
| Bardini-2010-6865 | double-blind | fixed (part of regimen) | 6 | LS mean | agreed (A+B) |
| Her-2010-6867 | open-label | none | 8 | mean | agreed (A+B) |
| McCormack-2010-6879 | double-blind | none | 6 | LS mean | agreed (A+B) |
| Chirinos-2010-6882 | double-blind | none | 8 | mean | agreed (A+B) |

| Trial (first author, year, record) | Blinding | Background statin | Week | Statistic | Final data from |
| --- | --- | --- | --- | --- | --- |
| Rawlings-2009-6905 | double-blind | none | 4 | mean | agreed (A+B) |
| Tang-2009-6914 | double-blind | none | 12 | mean | agreed (A+B) |
| Kanat-2009-6932 | open-label | none | 12 | mean | agreed (A+B) |
| Jones-2009-6946 | double-blind | none | 12 | LS mean | agreed (A+B) |
| Goldberg-2009-6955 | double-blind | none | 12 | LS mean | adjudicated |
| Robinson-2009-6976 | double-blind | none | 6 | LS mean | agreed (A+B) |
| Farnier-2009-7003 | double-blind | none | 6 | LS mean | agreed (A+B) |
| Ose-2009-7011 | double-blind | none | 12 | mean | agreed (A+B) |
| Szendroedi-2009-7014 | double-blind | none | 8 | mean | agreed (A+B) |
| Mohiuddin-2009-7018 | double-blind | none | 12 | mean | adjudicated |
| Baruch-2009-7031 | open-label | mixed | 4 | mean | agreed (A+B) |
| Liu-2009-7037 | single-blind | none | 4 | mean | agreed (A+B) |
| Ostad-2009-7048 | double-blind | none | 8 | mean | agreed (A+B) |
| Kostapanos-2009-7056 | unclear | none | 12 | mean | agreed (A+B) |
| Kanazawa-2009-7070 | open-label | none | 12 | mean | agreed (A+B) |
| Herregods-2008-7346 | open-label | none | 12 | unclear | agreed (A+B) |
| Conard-2008-7351 | double-blind | none | 6 | LS mean | agreed (A+B) |
| Bonnet-2008-7357 | double-blind | none | 5 | mean | agreed (A+B) |
| Alvarez-Sala-2008-7365 | open-label | none | 12 | mean | agreed (A+B) |

| Trial (first author, year, record) | Blinding | Background statin | Week | Statistic | Final data from |
| --- | --- | --- | --- | --- | --- |
| Postadzhiyan-2008-7380 | unclear | none | 12 | mean | agreed (A+B) |
| Stein-2008-7408 | double-blind | none | 12 | LS mean | agreed (A+B) |
| Leiter-2008-7415 | double-blind | fixed (part of regimen) | 6 | LS mean | agreed (A+B) |
| Aghasadeghi-2008-7446 | unclear | none | 6 | mean | agreed (A+B) |
| Chu-2008-7459 | open-label | none | 12 | mean | agreed (A+B) |
| Singh-2008-7472 | double-blind | none | 12 | mean | agreed (A+B) |
| Rump-2008-7474 | double-blind | none | 6 | LS mean | agreed (A+B) |
| Lee-2008-7487 | unclear | none | 8 | mean | agreed (A+B) |
| Koh-2008-7489 | double-blind | none | 8 | mean | agreed (A+B) |
| Piorkowski-2007-7508 | unclear | none | 4 | mean | agreed (A+B) |
| Shankar-2007-7514 | double-blind | none | 12 | mean | agreed (A+B) |
| Werba-2007-7529 | open-label | none | 6 | mean | agreed (A+B) |
| Deedwania-2007-7531 | open-label | none | 6 | LS mean | agreed (A+B) |
| Saito-2007-7542 | double-blind | none | 8 | mean | agreed (A+B) |
| Ballantyne-2007-7545 | open-label | none | 6 | mean | agreed (A+B) |
| Farnier-2007-7546 | double-blind | none | 12 | median | agreed (A+B) |
| Lewis-2007-7591 | double-blind | none | 12 | mean | agreed (A+B) |
| Lee-2007-7592 | open-label | none | 4 | mean | agreed (A+B) |

| Trial (first author, year, record) | Blinding | Background statin | Week | Statistic | Final data from |
|---|---|---|---|---|---|
| Danchin-2007-7594 | open-label | mixed | 12 | mean | agreed (A+B) |
| Hadjibabaie-2007-7611 | open-label | none | 8 | mean | agreed (A+B) |
| Betteridge-2007-7628 | double-blind | none | 8 | mean | agreed (A+B) |
| Stein-2007-7633 | open-label | none | 6 | mean | agreed (A+B) |
| Jialal-2007-7674 | double-blind | none | 12 | mean | adjudicated |
| Coll-2006-7739 | unclear | none | 6 | unclear | agreed (A+B) |
| Ballantyne-2006-7740 | open-label | none | 8 | LS mean | agreed (A+B) |
| Lloret-2006-7746 | open-label | none | 6 | LS mean | agreed (A+B) |
| Patel-2006-7760 | double-blind | fixed (part of regimen) | 6 | mean | adjudicated |
| Milionis-2006-7782 | open-label | none | 6 | mean | agreed (A+B) |
| Ferdinand-2006-7795 | open-label | none | 6 | LS mean | agreed (A+B) |
| Lam-2006-7803 | open-label | none | 12 | mean | agreed (A+B) |
| Landray-2006-7810 | double-blind | fixed (part of regimen) | 13 | mean | agreed (A+B) |
| Clearfield-2006-7814 | open-label | none | 6 | LS mean | agreed (A+B) |
| Masana-2005-7824 | double-blind | mixed | 12 | LS mean | agreed (A+B) |
| Jones-2005-7825 | double-blind | none | 8 | mean | agreed (A+B) |
| Barrios-2005-7833 | double-blind | none | 6 | LS mean | agreed (A+B) |
| Baigent-2005-7839 | double-blind | none | 13 | mean | agreed (A+B) |
| Rosenson-2005-7841 | double-blind | none | 8 | mean | agreed (A+B) |

| Trial (first author, year, record) | Blinding | Background statin | Week | Statistic | Final data from |
| --- | --- | --- | --- | --- | --- |
| Cruz-Fernandez-2005-7842 | double-blind | mixed | 6 | mean | agreed (A+B) |
| Pedersen-2005-7850 | open-label | none | 12 | mean | agreed (A+B) |
| Berne-2005-7853 | double-blind | none | 4 | LS mean | adjudicated |
| Binbrek-2006-7888 | open-label | none | 12 | LS mean | adjudicated |
| Messerli-2006-7897 | double-blind | none | 8 | LS mean | adjudicated |
| Farnier-2005-7937 | double-blind | mixed | 6 | mean | adjudicated |
| Landmesser-2005-7951 | unclear | unclear | 4 | mean | agreed (A+B) |
| Holmberg-2005-7958 | open-label | none | 13 | mean | adjudicated |
| Piv-2005-7963 | double-blind | none | 8 | mean | agreed (A+B) |
| Wolffenbuttel-2005-7973 | open-label | none | 6 | LS mean | agreed (A+B) |
| Insull-2005-7978 | double-blind | none | 12 | LS mean | agreed (A+B) |
| Ballantyne-2005-7998 | double-blind | none | 6 | LS mean | adjudicated |
| deLemos-2004-8009 | double-blind | none | 4.3 | median | agreed (A+B) |
| Karter-2003-8026 | double-blind | none | 13 | mean | adjudicated |
| Ballantyne-2004-8055 | double-blind | none | 6 | LS mean | agreed (A+B) |

| Trial (first author, year, record) | Blinding | Background statin | Week | Statistic | Final data from |
|---|---|---|---|---|---|
| Feldman-2004-8063 | unclear (ezetimibe blinded; simvastatin dose partially blinded by pill images; ’double-bli | none | 6 | LS mean | agreed (A+B) |
| Bays-2004-8064 | double-blind | none | 12 | LS mean | adjudicated |
| Stein-2004-8065 | double-blind | fixed (part of regimen) | 4 | LS mean | agreed (A+B) |
| Bohm-2004-8085 | double-blind | unclear | 12 | mean | adjudicated |
| Durrington-2004-8100 | double-blind | none | 6 | LS mean | agreed (A+B) |
| Strandberg-2004-8114 | open-label | none | 12 | mean | adjudicated |
| Mitsios-2004-8115 | unclear | none | 5 | mean | adjudicated |
| Hunninghake-2004-8140 | double-blind | none | 6 | LS mean | agreed (A+B) |
| Schuster-2004-8143 | open-label | none | 8 | LS mean | agreed (A+B) |
| Schneider-2004-8152 | open-label | none | 8 | mean | adjudicated |
| Isaacsohn-2003-8172 | double-blind | none | 6 | mean | agreed (A+B) |
| Manuel-y-Keenoy-2003-8212 | double-blind | unclear | 12 | mean | agreed (A+B) |
| Piv-2003-8221 | double-blind | none | 8 | mean | agreed (A+B) |
| Saito-2003-8228 | double-blind | none | 6 | LS mean | agreed (A+B) |
| Stein-2003-8229 | double-blind | none | 6 | LS mean | agreed (A+B) |

| Trial (first author, year, record) | Blinding | Background statin | Week | Statistic | Final data from |
| --- | --- | --- | --- | --- | --- |
| Jafari-2003-8239 | open-label | none | 6 | mean | agreed (A+B) |
| Kent-2003-8251 | unclear | none | 13 | mean | adjudicated |
| Matalka-2002-8287 | double-blind | none | 6 | mean | agreed (A+B) |
| Saito-2002-8289 | double-blind | unclear | 12 | mean | agreed (A+B) |
| Dujovne-2001-8294 | double-blind | none | 8 | mean | agreed (A+B) |
| Joukhadar-2001-8299 | double-blind | none | 12 | mean | agreed (A+B) |
| Davidson-2001-8304 | double-blind | none | 4 | mean | agreed (A+B) |
| Paoletti-2001-8314 | double-blind | none | 12 | LS mean | agreed (A+B) |
| Wang-2001-8315 | double-blind | none | 8 | mean | agreed (A+B) |
| Farnier-2000-8323 | open-label | none | 6 | mean | agreed (A+B) |
| Yamamoto-2002-8355 | double-blind | none | 8 | mean | agreed (A+B) |
| Wiklund-2002-8379 | unclear | none | 6 | mean | agreed (A+B) |
| Dobs-2000-8436 | double-blind | none | 12 | mean | agreed (A+B) |
| vanDam-2000-8463 | single-blind | none | 8 | mean | agreed (A+B) |
| Simons-1998-8550 | open-label | none | 6 | mean | agreed (A+B) |
| Athyros-1998-8556 | double-blind | none | 16 | mean | agreed (A+B) |
| Chan-1997-8558 | double-blind | none | 12 | mean | agreed (A+B) |
| Stein-1997-8595 | double-blind | none | 4 | mean | adjudicated |
| Lepre-1997-8596 | double-blind | none | 6 | mean | agreed (A+B) |
| Schulte-1996-8603 | double-blind | none | 4 | mean | agreed (A+B) |

| Trial (first author, year, record) | Blinding | Background statin | Week | Statistic | Final data from |
| --- | --- | --- | --- | --- | --- |
| Tuomilehto-1994-8634 | double-blind | none | 8 | mean | adjudicated |
| Arnadottir-1994-8649 | double-blind | none | 4 | mean | adjudicated |
| Ose-1995-8667 | double-blind | none | 6 | mean | agreed (A+B) |
| Sprecher-1994-8709 | double-blind | none | 8 | mean | adjudicated |
| Lintott-1993-8742 | double-blind | none | 6 | mean | agreed (A+B) |
| Simons-1992-8758 | open-label | none | 12 | mean | agreed (A+B) |
| Jones-1991-8798 | double-blind | none | 8 | LS mean | adjudicated |
| Saito-1991-8800 | double-blind | none | 12 | mean | adjudicated |
| Morgan-1990-8821 | double-blind | none | 6 | mean | adjudicated |
| Havel-1987-8836 | double-blind | none | 6 | mean | adjudicated |
| Wang-2010-9404 | double-blind | none | 12 | mean | agreed (A+B) |
| Herrmann-2006-10147 | double-blind | none | 12 | mean | adjudicated |
| Blackwood-2015-10760 | open-label | mixed | 6 | mean | agreed (A+B) |
| Ahmed-2018-10801 | single-blind | none | 4 | mean | adjudicated |
| Bays-2021-11102 | double-blind | none | 12 | LS mean | agreed (A+B) |
| Hanefeld-1999-11202 | double-blind | none | 8 | LS mean | agreed (A+B) |
| Saito-2003-11294 | double-blind | none | 6 | LS mean | agreed (A+B) |
| Sebastian-2011-11541 | double-blind | none | 13 | mean | adjudicated |
| Dudhal-2017-11885 | unclear | none | 12 | mean | agreed (A+B) |

| Trial (first author, year, record) | Blinding | Background statin | Week | Statistic | Final data from |
| --- | --- | --- | --- | --- | --- |
| Yan-2011-11926 | double-blind | none | 8 | mean | agreed (A+B) |
| Bregar-2009-11936 | double-blind | none | 13 | mean | agreed (A+B) |
| Jin-2020-12005 | double-blind | none | 8 | LS mean | agreed (A+B) |
| Adsule-2009-12013 | open-label | none | 12 | mean | agreed (A+B) |
| Jyoti-2013-12092 | open-label | unclear | 12 | mean | agreed (A+B) |
| Kumar-2018-12099 | open-label | none | 12 | mean | agreed (A+B) |
| Zolotovskaya-2026-12330 | open-label | unclear | 13 | mean | agreed (A+B) |
| Zhuang-2025-12335 | unclear | none | 12 | mean | agreed (A+B) |
| Pitt-2012-12346 | open-label | none | 12 | mean | agreed (A+B) |
| Dafda-2025-12452 | open-label | none | 12 | mean | agreed (A+B) |
| Venugopal-None-12618 | open-label | none | 12 | mean | agreed (A+B) |
| Javed-2020-12636 | unclear | unclear | 6 | mean | agreed (A+B) |
| Sivaraj-2018-12730 | single-blind | unclear | 8 | mean | agreed (A+B) |
| Chan-2008-12929 | unclear | none | 13 | mean | agreed (A+B) |
| Paoletti-2001-13056 | double-blind | none | 12 | LS mean | agreed (A+B) |
| Jacotot-1994-13065 | double-blind | none | 6 | mean | agreed (A+B) |
| Stalenhoef-1993-13119 | double-blind | none | 6 | mean | agreed (A+B) |
| Mori-2009-13163 | unclear | unclear | 12 | mean | agreed (A+B) |
| Wiklund-1990-13169 | double-blind | none | 6 | mean | agreed (A+B) |

| Trial (first author, year, record) | Blinding | Background statin | Week | Statistic | Final data from |
| --- | --- | --- | --- | --- | --- |
| Jacobs-1992-13193 | double-blind | none | 4 | mean | agreed (A+B) |
| Li-2008-13249 | unclear | none | 4 | mean | agreed (A+B) |
| Kumari-2025-13423 | open-label | none | 12 | mean | adjudicated |
| Ohta-2017-13506 | unclear | none | 12 | mean | agreed (A+B) |
| Zamani-2014-13507 | unclear | unclear | 12 | mean | adjudicated |
| Yasuda-2004-13706 | open-label | none | 12 | mean | agreed (A+B) |
| Reiter-2005-13908 | unclear | none | 6 | mean | agreed (A+B) |
| Chan-2004-14202 | unclear | none | 9 | mean | adjudicated |
| Ayyaz-2022-14367 | open-label | none | 12 | mean | agreed (A+B) |
| Milionis-2004-14818 | unclear | none | 12 | mean | agreed (A+B) |

### S6 Stan program

One program fits all models; `form` selects the dose-response function (0 dose-ignoring, 1 linear, 2 Emax, 3 split-node).

```stan
// Dose-response component network meta-analysis (DR-CNMA).
// lik = 0: binomial likelihood, logit link (r events out of n); lik = 1: normal likelihood, identity link
// (arm mean y with known standard error se).
// Random effects: theta_ik = mu_i + g(x_ik) + (tau / sqrt(2)) * z_ik, z_ik ~ N(0, 1),
// which gives every within-study contrast variance tau^2 and correlation 0.5 between
// contrasts of a multi-arm trial (the usual homogeneous-variance random-effects NMA model).
data {
  int<lower=1> NS; int<lower=2> N;
  array[N] int<lower=1, upper=NS> s; array[N] int<lower=0> n; array[N] int<lower=0> r;
  int<lower=0, upper=1> lik; vector[N] y; vector<lower=0>[N] se; real<lower=0> mu_sd; real<lower=0> d_sd;
  int<lower=0, upper=3> form;                 // 0 = binary components only, 1 = linear, 2 = Emax, 3 = split-node NMA
  int<lower=0> NCd; matrix[N, NCd] X;         // standardised doses
  int<lower=0> NCb; matrix[N, NCb] B;         // binary components
```

```stan
  int<lower=0> NJ;  matrix[N, NJ] IJ;         // interaction design
  int<lower=1> NT;  array[N] int<lower=1, upper=NT> t;
  int<lower=0, upper=1> exch; int<lower=0, upper=1> hill;
  real<lower=0> prior_sd; real<lower=0> tau_max; real<lower=0> sd_led50;
}
parameters {
  vector[NS] mu; vector[N] z; real<lower=0, upper=tau_max> tau;
  vector[form == 1 ? NCd : 0] bd;
  vector[form == 2 ? NCd : 0] E1;
  vector[form == 2 ? NCd : 0] lraw;
  array[form == 2 ? exch : 0] real mED; array[form == 2 ? exch : 0]
real<lower=0> sED;
  array[form == 2 ? hill : 0] real lh;
  vector[form == 3 ? 0 : NCb] beta; vector[form == 3 ? 0 : NJ] gam;
  vector[form == 3 ? NT - 1 : 0] d_raw;
}
transformed parameters {
  vector[N] g = rep_vector(0, N);
  vector[form == 2 ? NCd : 0] ED50; vector[form == 2 ? NCd : 0] Emax;
  vector[form == 3 ? NT : 0] d;
  real h = 1;
  if (form == 3) { d[1] = 0; d[2:NT] = d_raw; g = d[t]; }
  else {
    if (form == 1) g += X * bd;
    if (form == 2) {
      if (hill == 1) h = exp(lh[1]);
      for (c in 1:NCd) {
        ED50[c] = exp(exch == 1 ? mED[1] + sED[1] * lraw[c] : sd_led50 *
lraw[c]);
        if (hill == 1) { real kh = pow(ED50[c], h); Emax[c] = E1[c] * (kh +
1);
          for (i in 1:N) if (X[i, c] > 0) { real xh = pow(X[i, c], h); g[i]
+= Emax[c] * xh / (kh + xh); } }
        else { Emax[c] = E1[c] * (ED50[c] + 1); g += Emax[c] * X[:, c] ./
(ED50[c] + X[:, c]); }
      }
    }
    if (NCb > 0) g += B * beta;
    if (NJ > 0)  g += IJ * gam;
  }
}
model {
  mu ~ normal(0, mu_sd); z ~ std_normal();
  bd ~ normal(0, prior_sd); E1 ~ normal(0, prior_sd); lraw ~ std_normal();
  mED ~ std_normal(); sED ~ normal(0, 0.5); lh ~ normal(0, 0.5);
  beta ~ normal(0, prior_sd); gam ~ normal(0, prior_sd); d_raw ~ normal(0,
d_sd);
  if (lik == 0) r ~ binomial_logit(n, mu[s] + g + (tau / sqrt2()) * z);
  else y ~ normal(mu[s] + g + (tau / sqrt2()) * z, se);
}
generated quantities {
  // fitted values: expected number of events (binomial) or arm mean
(normal)
  vector[N] rhat = mu[s] + g + (tau / sqrt2()) * z;
```

```
  if (lik == 0) rhat = to_vector(n) .* inv_logit(rhat);
}
```
